# Approximating full sample likelihoods from case-control rare variant summary statistics

**DOI:** 10.64898/2026.12.08.26369872

**Authors:** Nikhil Milind, Huisheng Zhu, Jonathan K. Pritchard, Jeffrey P. Spence

## Abstract

Rare variant burden tests for binary traits are a popular method for identifying disease-associated genes. Popular burden testing software packages use a score test to identify significant associations and report common summary statistics such as an estimated effect size and standard error. However, these summary statistics may bias downstream analyses such as meta-analysis, especially when the trait has a low prevalence. Here, we introduce an asymptotic profile log-likelihood (APLL), which provides a good estimate of the profile log-likelihood from the full sample using only summary statistics. This approach enables modeling flexibility beyond naive uses of the reported summary statistics, and performs much better than a commonly-used Gaussian approximation. We demonstrate the utility of the APLL for meta-analysis of gene-trait associations across cohorts, gene set enrichment analysis, and refinement of gene-level effect estimates using empirical Bayes. Our approach is available as an open-source package called *rare variant logistic regression from summaries* (`rvlrs`) and can be readily applied to publicly-available burden test summary statistics.

## Introduction

Loss-of-function (LoF) burden tests are a widely-used and effective method for estimating the effect of genes on human complex diseases. In a burden test, each individual is assigned a *burden genotype*, which indicates whether that individual carries any LoF variant in the focal gene. For binary traits, this composite genotype is then tested for association with disease status using logistic regression (Figure 1A) [1]. Burden tests are a particularly useful approach to identify genes involved in complex trait biology because they avoid the variant-to-gene linking problem [2], and tend to faithfully identify the direction [3–6] and magnitude [7, 8] of the phenotypic effect of reducing gene expression.

**Figure 1.**
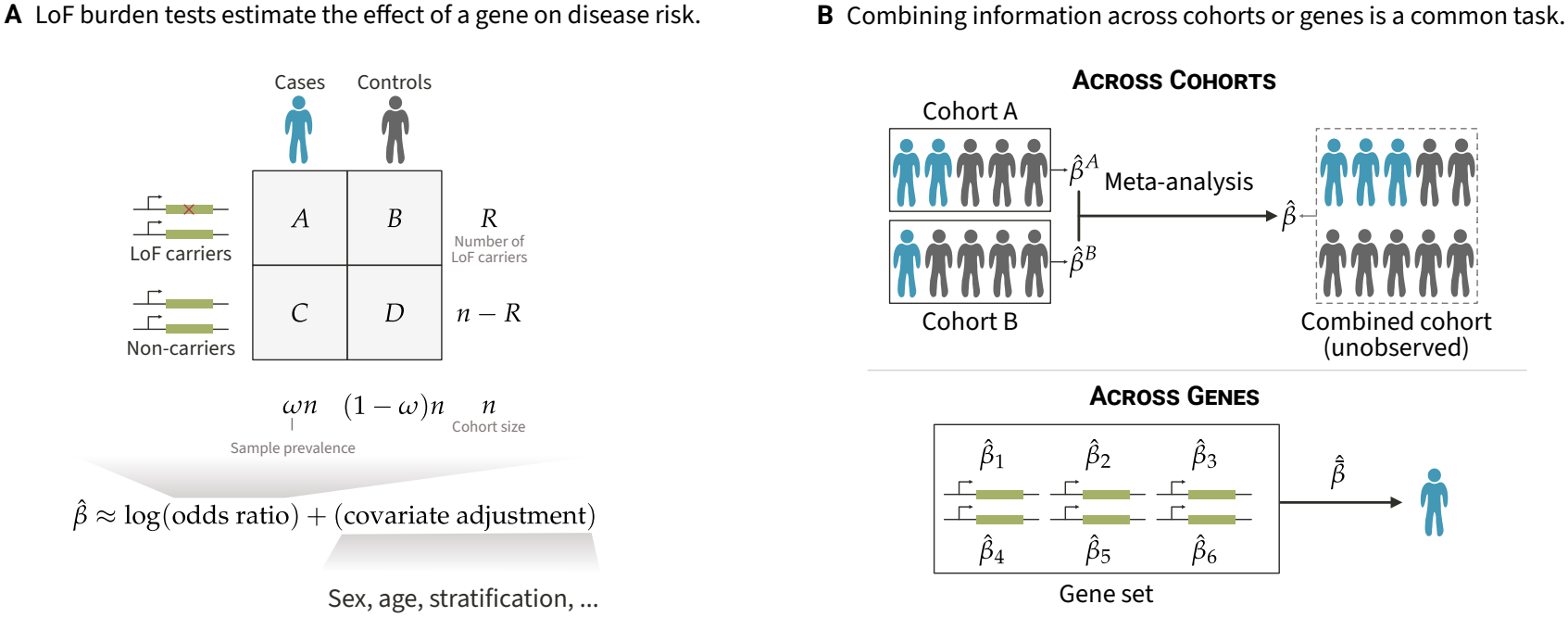
Burden test results are commonly pooled across cohorts or genes. **A**. Burden tests adjust for covariates and report effect sizes on the log-odds-ratio scale. **B**. (Top) One common task is to meta-analyze across cohorts to increase statistical power. (Bottom) Another common task is to pool signal for the effect of various genes on the same trait within biologically-meaningful gene sets.

With the increasing availability of biobank-scale whole-exome and whole-genome sequencing data [9, 10], burden tests have become increasingly widely used [11–13]. However, analyzing individual-level biobank data can be challenging due to privacy, access, and computational limitations. The standard approach when using common-variant associations is to work with summary statistics instead of individual-level data for downstream tasks (*e*.*g*., heritability enrichment [14, 15], colocalization [16], fine-mapping [17]). Similar summary statistics-based approaches have also been developed for rare-variant burden tests [8, 18–20].

Some of the most common modeling tasks with burden test summary statistics involve pooling signal — either across cohorts for the same gene-trait pair (*i*.*e*., meta-analysis) [21–29], or across genes to identify “convergence” of genetic signal on pathways [30] and to refine the estimated effects of individual genes [19, 20, 31–33] (Figure 1B). Combining signal is necessary because LoF variants tend to be rare due to the effects of natural selection, and rarer still in the most constrained genes [7, 34].

Many tools have been developed to perform meta-analysis from summary statistics [1, 35–37]. Typically, distributional assumptions must be formalized and encoded in a likelihood function to connect the observed summary statistics to the parameters of interest. The regression with summary statistics (RSS) likelihood [38], based on asymptotic normality, is popular for analyzing binary traits because it can be applied to summary statistics, approximately does not depend on the covariates used for association testing, and has a simple analytical form that can be used for both frequentist and Bayesian approaches.

Unfortunately, for binary traits, the assumptions of the RSS model are violated by the summary statistics produced by most burden testing software packages, including `regenie` [39] and SAIGE-GENE [40]. These approaches perform score tests for computational efficiency, and the resulting estimated effect sizes can be severely biased for variants with large effects. Also, the number of LoF carriers is often too small for asymptotic normality results to apply. These biases are magnified when the binary trait has low sample prevalence.

This is particularly concerning because large biobanks are not enriched for individuals with any particular disease and thus disease prevalences are typically low. As a result, meta-analyses across cohorts compound this bias for the focal gene-trait pair and meta-analyses of genes in pathways compound the bias across genes.

Bias at the level of burden tests for individual genes is well-appreciated in the field. Consequently, many methods use post-hoc corrections (*e*.*g*., maximizing Firth’s penalized likelihood [39] or using a saddlepoint approximation for the tail probability [39–41] for promising genes) and use conservative meta-analysis approaches on the reported p-values [1, 35]. However, these approaches lose quantitative information about the effect size. One of the most appealing aspects of gene burden tests is their ability to provide a quantitative estimate of the effect of gene dosage on the trait [8], which can be used to identify genes or gene sets with the largest effects on the trait [7]. Using this quantitative information (*e*.*g*., ranking genes by their true effect size rather than p-value) can help identify more meaningful trait biology [7, 32].

The RSS approach can solve some of these issues in principle, but it assumes that the estimated effect size is unbiased, and hence suffers from degraded performance in the rare variant and low prevalence regime. Instead of debiasing the score test estimates, we reformulate the likelihood by developing an accurate approximation to the exact, individual-level logistic regression profile log-likelihood (PLL) when variants are rare and the prevalence is low. Our motivation for targeting the likelihood is that it captures all the information we could hope to extract from the association test, giving practitioners the downstream flexibility to prioritize modeling choices based on their goals (*e*.*g*., prioritizing “top hits” with conservative tests or ranking genes by their quantitative effect on the trait).

We use a rare-events model and derive an asymptotic profile log-likelihood (APLL) under an asymptotic regime where the number of LoF carriers remains finite in the limit. This APLL depends on the covariate contributions of the individuals with LoF variants, but we provide a toolkit to estimate and integrate out these effects using empirical Bayes (EB) without requiring access to individual-level data. We highlight how the APLL improves estimation compared to the RSS approximation under realistic simulations. Following this, we demonstrate the utility of our approach for performing meta-analyses across cohorts, pooling signal across genes, and refining estimates of individual effects using EB. Our approach can be easily deployed on existing burden test summary statistics from `regenie`. We provide an implementation of our approach as an open-source package called *rare variant logistic regression from summaries* (`rvlrs`). `rvlrs` is written in JAX [42], and can be run on CPUs or GPUs.

## Results

### Logistic regression burden summary statistics pose unique challenges

We begin by analyzing the standard logistic regression model used for burden tests. We assume that individual *i* has *p* trait-modifying covariates **X**_*i*_ *∈* ℝ^*p*^. The burden genotype, *G*_*i*_ *∈ {*0, 1*}*, indicates if individual *i* carries an LoF variant in the focal gene. The disease status, *Y*_*i*_ *∈ {*0, 1*}*, then depends on the genetic and covariate contributions, with effect sizes *β ∈* ℝ and **λ** *∈* ℝ^*p*^ respectively. That is,

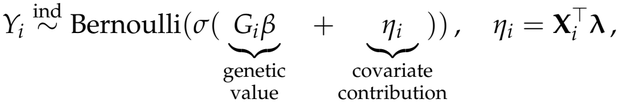

where *σ* (*·*) is the sigmoid function.

Standard logistic regression software such as `regenie` output summary statistics for binary trait burden tests, including an estimate of the effect size on the log-odds-ratio scale, 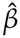, and its standard error, *ŝ*. Throughout, we denote the set of summary statistics for a given gene-trait pair by **φ**. Several types of effect size estimates can be used to summarize the log-likelihood function, including 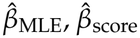 and 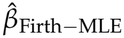. The maximum likelihood estimate (MLE), 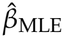, is obtained by optimizing the individual-level log-likelihood, which is prohibitive to report at biobank scales because it does not afford a closed-form solution. Instead, popular methods use the score test for computational efficiency [39–41], which requires fitting the null model with covariates only once. Using the gradient and Fisher information at the null, the score test yields a Z-score along with an effect size and standard error, defined so that the Wald ratio 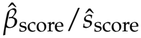 equals the score test Z-score. Furthermore, `regenie` by default runs burden tests with Firth fallback, meaning that it re-estimates effect sizes for genes with p-values below a specified threshold (*p <* 0.05 unless otherwise specified), replacing the score test estimates with MLEs from a Firth-corrected likelihood, 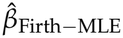. The Firth approach adds a regularizing prior (Jeffreys prior) to the individual-level log-likelihood, which has the effect of removing the first-order bias from 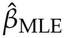[43], and also helps control the false positive rate when the prevalence is low [39].

Assuming that the focal burden genotype is independent of all other burden genotypes [8, 44], it is common practice [22, 23, 25, 29] to model the effect size with the RSS model,

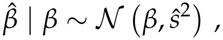

or equivalently,

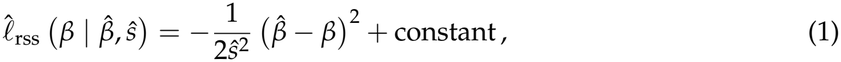

where *β* is the true effect of an LoF in the gene. The use of this likelihood is motivated by an asymptotic argument — as we collect more samples, the standard asymptotic regime assumes that we observe more LoF carriers, and thus that we continue to get more information about *β*. In other words, as *n →* ∞, the expected probability of carrying the variant, *p*_*n*_, is typically assumed to be some fixed value *p*. Then, the expected number of LoF carriers, *np*, grows with the sample size and we observe more data relevant to the estimation of *β*. Under this *fixed-p*_*n*_ *asymptotic assumption*, standard asymptotic normality for MLEs applies, and the individual-level log-likelihood for *β* is expected to be well-approximated by a normal log-likelihood over 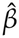.

Equation 1 also makes clear that the RSS model assumes 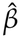 to be unbiased for *β* and that errors in 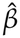 are symmetric. However, as we will discuss in further detail below, both assumptions can be violated in the rare variant and low prevalence regime: the reported 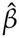 is biased for *β*, and the true likelihood is asymmetric (Figure 2A).

**Figure 2.**
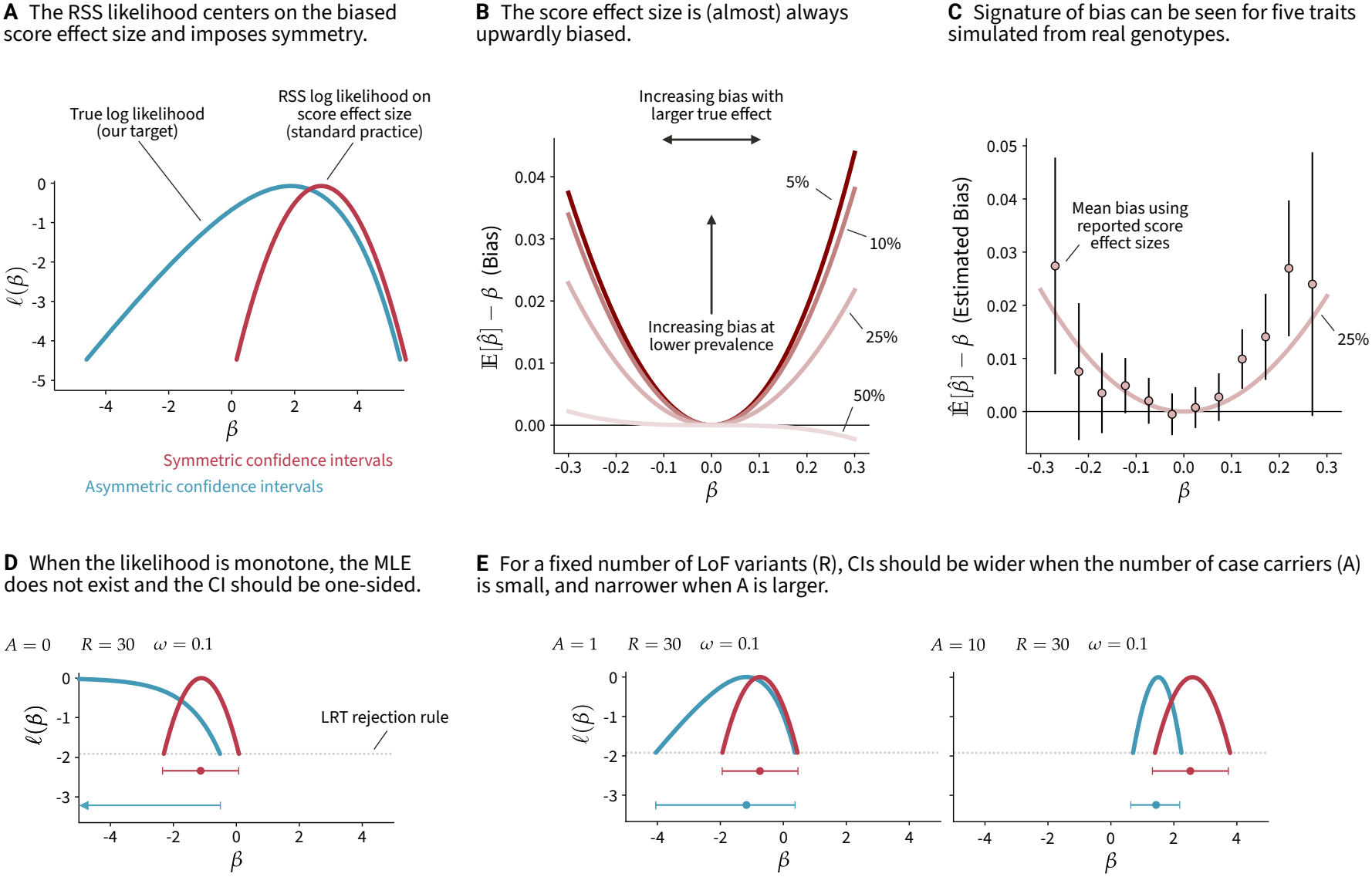
Case-control burden tests may violate the unbiasedness and symmetry assumptions in the RSS model. **A**. By modeling the true log-likelihood, we aim to de-bias burden effect sizes and restore the expected asymmetry in statistical power. **B**. Under a simple model of logistic regression, we derived the analytical form of the bias in 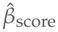. **C**. Under realistic simulations in the All of Us data set, we observed the expected bias in gene burden tests. Genes were simulated with known effect sizes, and binned to get an empirical estimate of the bias. **D & E**. In a finite sample size, the RSS model based on **φ**_score_ deviates in many different ways from the true likelihood.

Of the three types of 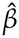 estimates introduced earlier, 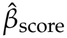 is the most commonly reported, but at the same time the most biased for *β*. While the score test provides Z-scores that are asymptotically valid under the fixed-*p*_*n*_ asymptotic assumption, the associated 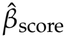 is a one-step Newton approximation to the MLE (Appendix G). Under a simplified logistic regression model with no covariates, we derived the analytical form of the bias in the reported effect size from the score test (Appendix G), which we display for various effect sizes and prevalences in Figure 2B. The bias is larger in traits with a low prevalence (*i*.*e*., small *ω*), and the bias increases for genes with large effects. Furthermore, the bias is in the same direction regardless of the sign of *β*, which dilutes protective effects and magnifies deleterious effects for diseases with low prevalence. Unfortunately, unlike the MLE, the bias in 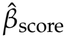 does not decrease as *n →* ∞. Although we use a simplified model to analyze the bias, we observed the signature of this bias in summary statistics from simulated traits using genotypes and covariates from the All of Us (AoU) cohort (Figure 2C).

Another issue with the normal approximation for logistic regression is that it is derived under the fixed-*p*_*n*_ asymptotic assumption. The rate at which this approximation gets better depends on the expected number of LoF carriers present in the sample for the focal gene. At finite sample sizes, the individual-level likelihood is expected to be skewed, indicating a deviation from normality, with the amount of skew depending on the number of cases with LoF variants, *A*. In Figures 2D and 2E, we use our simplified model’s individual-level log-likelihood to illustrate this skew and the asymmetry in confidence intervals (CIs) based on likelihood-ratio tests (LRT), in order to demonstrate how inference would be different when skew is present. In the extreme case when all LoF carriers are either controls or cases (*i*.*e*., *A* = 0 or *A* = *R*), the log-likelihood becomes monotone and the MLE is undefined (Figure 2D), a case referred to as “quasi-separability” in logistic regression [45, 46]. In this case, any valid CI must be one-sided [47]. Additionally, CIs under our simplified model are wide when *A* is small, and narrow when *A* is large (Figure 2E). Instead, the RSS likelihood builds symmetric CIs using *ŝ* reported in the summary statistics. Since 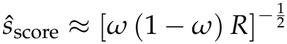 in methods such as `regenie` (Appendix E), the resulting CIs are the same width for genes with the same *R* regardless of the observed value of *A*.

### Improved recovery of the profile log-likelihood using the APLL

To address these challenges, we derived a log-likelihood function that can be evaluated using only summary statistics and acts as a good approximation for the *individual-level logistic regression profile log-likelihood*. We chose to target the individual-level PLL because the effects of any covariates besides the burden genotype are nuisance parameters, and a common solution from a frequentist perspective is to profile those out. Since the individual-level PLL properly accounts for rare variants and low prevalence, a good approximation of the individual-level PLL built only from summary statistics should improve inference in these settings compared to the RSS approach.

As discussed above, the RSS model assumes that the number of LoF carriers grows proportionally with cohort size. In practice, the number of rare variants is exceedingly small compared to *n* for real burden tests, calling into question the applicability of this asymptotic regime. Various alternative limits have been proposed for rarity or sparsity in logistic regression [48–50]. Here, we consider the Poisson limit, where the number of LoF carriers stays small and roughly fixed as the sample size increases. While we expect to observe more LoF carriers with increasing sample sizes, this limit captures the relevant behavior of the logistic regression model when *n ≫ R*. This asymptotic regime is justified because, in biobank-scale datasets such as AoU, where *n* is in the hundreds of thousands, around 10% of genes still have *R <* 30. We call this the *rare-variant limit of the logistic regression model*, and present a formal description in Appendix B.

Under the rare-variant limit of the logistic regression model, we derived the log-likelihood function (Appendix C and E),

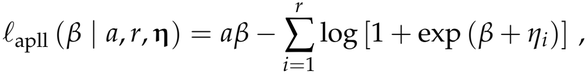

which we refer to as the asymptotic profile log-likelihood (APLL). Here, *a* and *r* represent realizations of *A* and *R* for the focal gene, while (*η*_1_, …, *η*_*r*_) represent the realized total effect of the covariates on disease risk (which we call the covariate contributions) for the *r* LoF carriers. Notably, the APLL has a simple analytical form in this limit. Therefore, to use the APLL for inference, we only need to approximate these quantities using summary statistics.

*a* and *r* are not always reported in summary statistics, and obtaining **η** would require access to individual-level data. Therefore, we need to approximate these quantities using the summary statistics that are reported. In Appendix E, we show that both *a* and *r* can be easily computed from standard summary statistics. As for **η**, we propose two possible solutions. One approach is to take a zeroth-order Taylor approximation with respect to **η** = (*η*_1_, …, *η*_*r*_) around the mean value 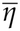,

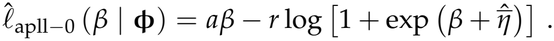

In Appendix E, we show that we can estimate 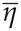 from summary statistics. In principle, we should do better if we model the variance of the covariate contributions in addition to the mean. To do so, our second approach leverages the fact that, under the APLL framework, each gene’s association test results depend on the covariate contributions of the LoF carriers for that gene. Thus, we can aggregate information across genes to learn the distribution of **η** for individuals in the cohort. Specifically, we assume that gene-level parameters *η*_1_, …, *η*_*r*_ are i.i.d. draws from a shared prior distribution *P*_*η*_ (**θ**), which we can estimate using an EB approach (Figure 3A). By sampling (*η*_1_, …, *η*_*r*_) from the posterior distribution, we can compute the expected APLL,

**Figure 3.**
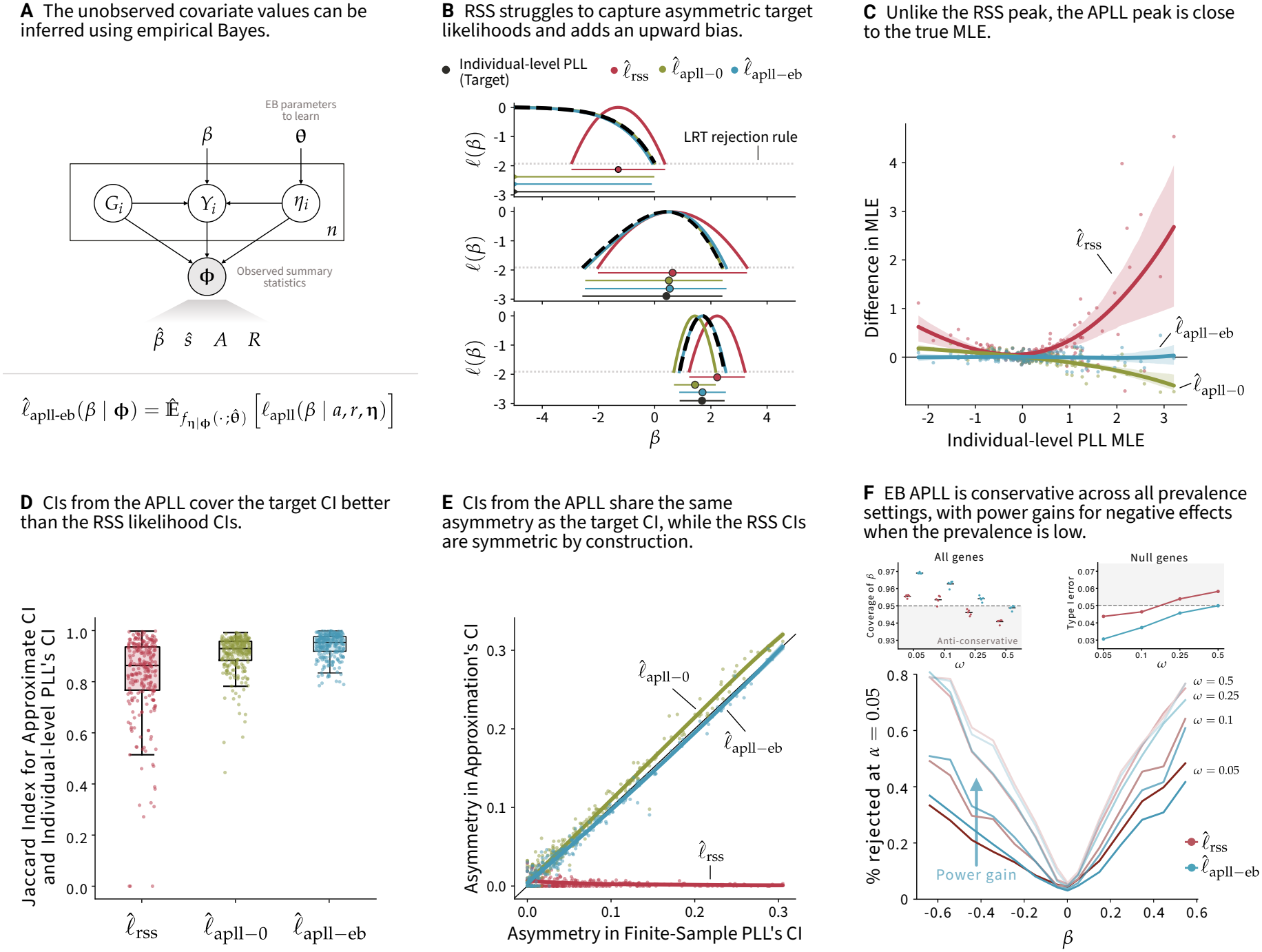
The APLL recovers the individual-level profile log-likelihood, matching in peak, width, and asymmetry. **A**. We use EB to estimate the distribution covariate effects, which we can use to get a posterior estimate for the APLL. **B**. Similar to Figures 2D and E, we observe that RSS struggles to capture some properties of the individual-level PLL. **C**. Difference in the MLEs of the approximations and of the target. Each point represents one gene-trait pair in panels C to E, and the curves here are from kernel-based regression with 95% bootstrapped confidence bands. **D**. Overlap between LRT-based CIs derived from the approximations and from the target. **E**. Concordance in asymmetry between the same CIs as described in panel D. The curves are from the same setup as described in panel C. The RSS likelihood CIs are theoretically zero, but we observe some non-zero asymmetry due to the resolution of the grid used to estimate the CI. **F**. Based on simulations, APLL-based tests are conservative at *α* = 0.05 in terms of type I error rate and coverage. To showcase the best practice for each method, the red and blue results use summary statistics from `regenie` with and without Firth fallback, respectively.

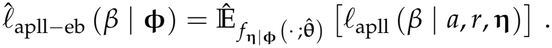

We developed a simple approach to estimate the first and second moments of the prior distribution on **η** using method-of-moments estimators (Appendix E). We then assume a normal prior on *η* and use a constrained Hamiltonian Monte Carlo sampler to get posterior samples of covariate contributions from `regenie` summary statistics (Appendix E).

To systematically compare different approaches, we computed the individual-level logistic regression PLL over a grid of *β* values for 300 genes across six binary traits with prevalences varying from 4% to 46% in the All of Us data set. We chose genes with varying values of *a* and *r* that spanned the range of values seen in the data set (Appendix H). We used these 300 individual-level PLLs as the ground truth, and tested how well various properties of the target PLL can be recovered by 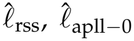 and 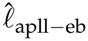(Table 1). Of the 300 genes we considered, 36 genes were quasi-separable, where all LoF carriers were either cases or controls. In this case, the target likelihood becomes monotone, which the APLL approximations can model but the RSS likelihood cannot (Figure 3B).

**Table 1.** Key features of three approximations to the likelihood function that only use summary statistics.

| Approximation | Asymptotic assumption as *n* → ∞ | Modeling of covariate contributions |
|---|---|---|
| ℓ̂<sub>rss</sub> | *p<sub>n</sub>* fixed | Not modeled explicitly |
| ℓ̂<sub>apll−0</sub> | *np<sub>n</sub>* fixed | Mean value *η̄* |
| ℓ̂<sub>apll−eb</sub> | *np<sub>n</sub>* fixed | Sampled i.i.d. from learned 𝒫<sub>*η*</sub> (θ) |

For the rest of the 264 genes, we evaluated whether the APLL approximations can ameliorate the directional bias introduced into the RSS likelihood by the score test, especially for large-effect genes. We confirmed that both 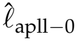 and 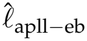 do much better than the RSS likelihood at recovering the true profile MLE (Figure 3C). Next, we compared the CIs obtained by applying the same LRT-based procedure to the target and the three approximations. Here, we used the LRT primarily as a measure of shape around the MLE, rather than to imply that it necessarily provides calibrated CIs. Measuring the overlap between target-derived and approximation-derived CIs (as measured by the Jaccard index), we found that the APLL-based approximations performed much better than the RSS likelihood (Figure 3D). Moreover, CIs should be asymmetric in the rare variant and low prevalence regime (Figure 2A). For a log-likelihood curve with a peak at *P* and CI [*L, U*], we defined the asymmetry as

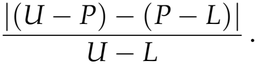

Using this metric, we observed that both the APLL-based approximations recover the asymmetry of the individual-level PLL CIs, while the RSS likelihood has symmetric CIs by construction (Figure 3E). We also used a weighted difference in log-likelihoods for a more holistic comparison of the shape of the entire function (Appendix H). This metric again highlighted that the APLL-based approximations were more accurate than the RSS model (Figure H.1).

#### A more suitable test for the burden effect under the rare-variant limit

In practice, the LRT statistics we used to construct CIs in Figures 3D and 3E are not ideal because their construction relies on the same fixed-*p*_*n*_ asymptotic assumption that underlies the RSS model. Instead, we obtained calibrated p-values and CIs by using the distribution of the number of LoF carriers that are cases under the logistic regression model, which follows a Poisson binomial (PB) distribution. Simulations showed that PB p-values and CIs are conservative across all prevalence settings, while the LRT can lead to type I error inflation (Appendix E). Compared to the standard practice of applying the LRT to the RSS likelihood, the PB test improved statistical power for genes with negative effects when prevalence was low (Figure 3F).

#### Computational and runtime considerations for the two APLL approximations

It takes around 10 CPU hours on a laptop to generate the EB APLL curves for around 18K genes (parallelizable across genes). The same task costs a few minutes for the zeroth-order approximation, which is as computationally efficient as the RSS likelihood. Based on the empirical performance and runtime, we recommend using 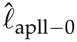 to run quick tests and 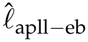 for formal analyses. For hypothesis testing, we recommend reporting the PB p-values.

### Quantitative estimates of gene effect across cohorts

A common task in genetic association studies is to meta-analyze cohorts using summary statistics, with the goal of producing the same summary statistics that would have been obtained if the cohorts could be combined at the individual level. To evaluate the performance of existing meta-analysis methods, we split the AoU cohort into two equal-sized subcohorts and evaluated whether the meta-analysis results matched those obtained from the full cohort. We focused on type 2 diabetes as an example test case, and we generated two cohorts with different type 2 diabetes prevalence, mimicking a situation where a biobank might be meta-analyzed with a case-control cohort. Specifically, cohort A and cohort B had type 2 diabetes prevalences of 5% and 25%, respectively. We performed all burden tests using `regenie` with Firth fallback, following standard practice.

Popular meta-analysis approaches, such as inverse-variance weighting (IVW) and Stouffer’s method, can faithfully recover the p-values obtained from a full-cohort burden test (Appendix I). However, when it comes to effect sizes, Stouffer’s method cannot provide estimates by design, and IVW-based estimates deviate in the tails (Figure 4A). IVW-based methods effectively sum the RSS log-likelihood curves from subcohorts to recover the full-cohort results. This approach works well only when effect size estimates are not severely biased in any subcohort and the number of case carriers is sufficiently large for the normal approximation to hold (Figure 2). For example, *JAZF1* has nearly ten cases carrying LoFs in the full cohort and reduced effect size bias due to Firth correction in all subcohorts, and hence summing the RSS log-likelihood curves across cohorts results in a reasonable approximation. However, large-effect genes such as *LHX4* show discrepancies because the number of case carriers is close to zero and at least one subcohort reports 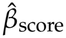 rather than 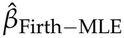 (Figure 4B).

**Figure 4.**
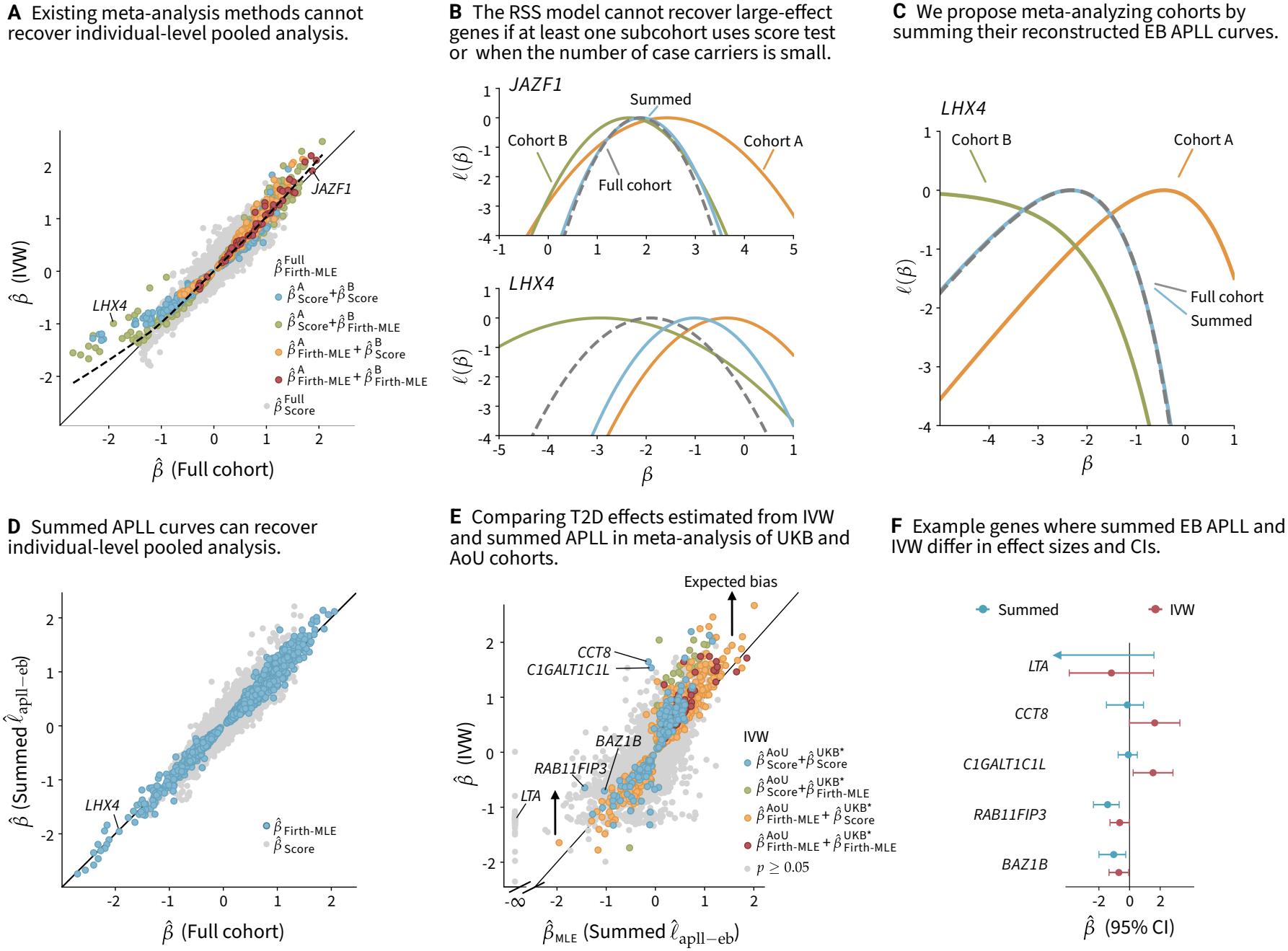
APLLs can be summed across cohorts to recover full-cohort results using only summary statistics. **A**. Meta-analysis of subcohorts A and B through inverse-variance weighting (IVW) fails to recover type 2 diabetes effect sizes estimated from the full AoU cohort. The dashed line shows a LOESS fit across all genes and highlights the upward bias at both tails. **B**. The RSS model cannot recover the effect sizes of large-effect genes when at least one subcohort uses score test. **C**. We propose an alternative meta-analysis approach that sums the APLL across cohorts. Solid curves are EB APLL. **D**. Using summed APLL, we can recover the effect size estimates from a full cohort `regenie` analysis. **E**. Meta-analysis of type 2 diabetes disease risk across AoU and UKB. The x- and y-axes show results using AoU summary statistics from `regenie` burden tests without and with Firth fallback, respectively. On both axes, UKB summary statistics were obtained from [11] and were Firth-corrected. *: The UKB summary statistics lack the `CHISQ` column needed to reliably identify which genes are Firth-corrected. **F**. Example genes whose effect sizes and CIs differ between the two approaches as shown in panel E.

We propose an alternative meta-analysis approach in which we first reconstruct 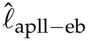 from each cohort’s summary statistics and then sum the curves across cohorts. The summed curve closely matches the 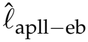 that would have been reconstructed from full-cohort summary statistics (Figure 4C). Importantly, the APLL encapsulates all the information required for various estimators of *β*, including but not limited to 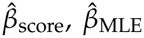 and 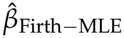. For example, from the summed APLLs we can report either 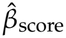 or 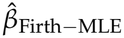, depending on which estimator `regenie` would select for that gene in the full-cohort analysis. This approach removes the bias of the IVW approach as shown in Figure 4A and accurately recovers 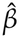 from the full-cohort summary statistics (Figure 4D). In practice, however, this choice can only be made using score test p-values derived from the summed APLLs (see Appendix I for further discussion).

We then applied our method to meta-analyze type 2 diabetes across AoU and UK Biobank (UKB), a more realistic setting in which we do not have access to the combined cohort. We reconstructed EB APLLs using summary statistics from each cohort and summarized the summed APLLs using 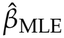. As in the previous example, for genes where at least one of the cohorts used a score test estimate, our method corrects the upward bias in effect size estimates (Figure 4E). Consequently, some genes with positive effect estimates, such as *CCT8* and *C1GALT1C1L*, are reclassified as null, whereas genes with negative effects, such as *RAB11FIP3* and *BAZ1B*, now have larger effect magnitudes after correction (Figure 4F). Additionally, genes such as *LTA*, with no cases carrying LoFs in either cohort, are correctly assigned one-sided CIs.

### Enrichment and direction of burden signal in gene sets

Another standard task is to test for “enrichment” of association signal within sets of genes (Figure 5A). There are two ways for a set of genes to be enriched for association signal. First, some gene sets may be enriched for genes that affect disease risk in the same direction. For example, some gene expression programs can consist of co-regulated genes working to perform a task, in which case LoFs in any gene in the program would affect disease risk in the same direction [32]. Second, some gene sets are enriched for genes associated with disease risk, but not in any particular direction. For example, disease risk may be downstream of the output of some metabolic pathway, and some genes in the pathway may increase the amount of product, while others decrease it, in which case LoFs in these genes would affect disease risk, but not in a directionally coherent manner [51].

**Figure 5.**
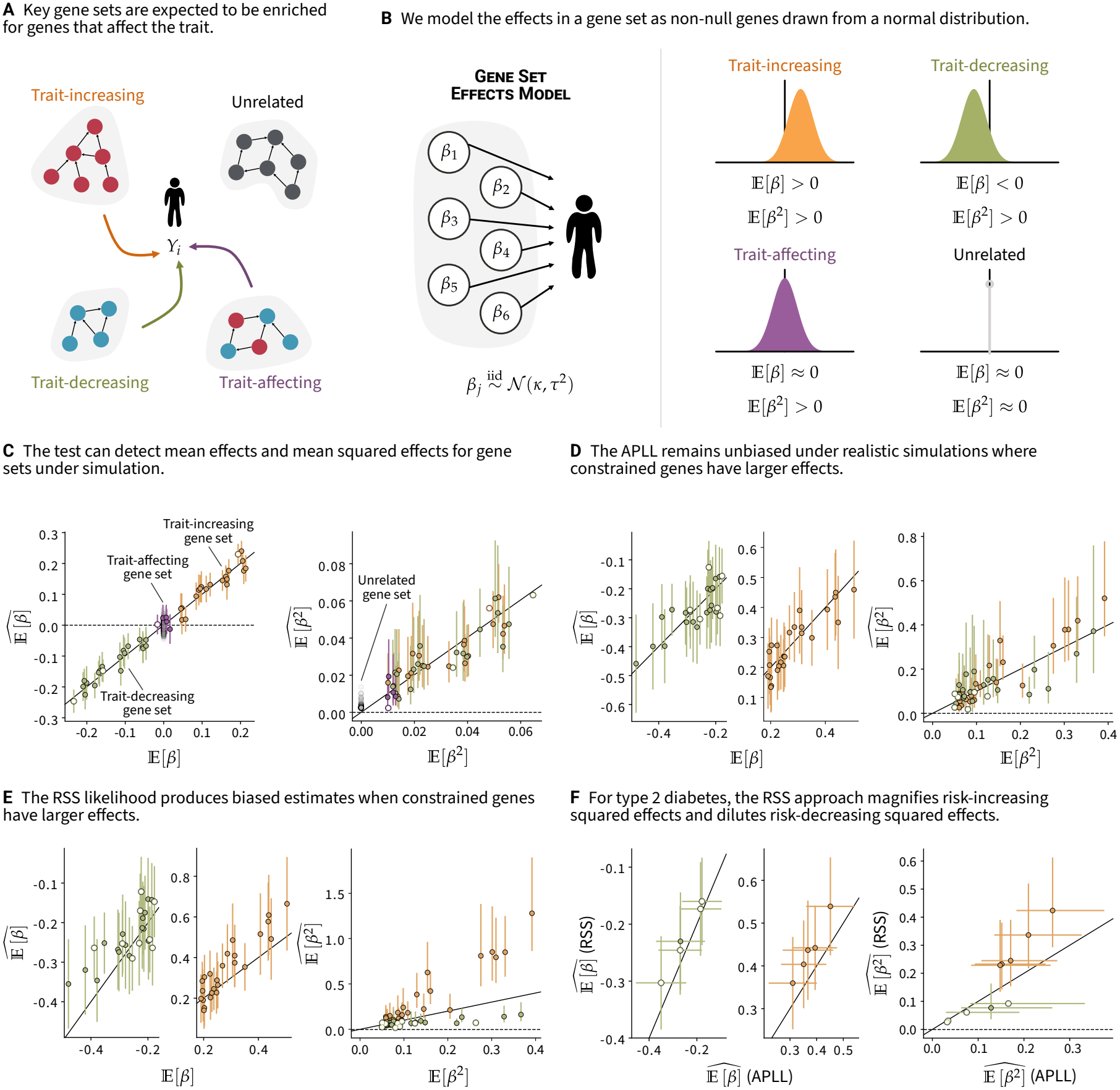
APLLs more accurately estimate the mean effects and mean squared effects of disease-relevant gene sets. **A**. Circles represent the gene effect on the trait, with red being risk-increasing and blue being risk-decreasing. **B**. We can identify all three classes of interesting gene sets using E [*β*] and E [*β*^2^]. **C**. Estimated mean effect and mean squared effect using the APLL on simulated gene sets. Any CI that does not overlap the dashed line is significant at an *α* = 0.05 level. Open circles represent cases where the estimated variance in the effect sizes was zero. **D**. Gene sets from a more realistic simulation where constrained genes have larger effects. Estimation was performed using the APLL. **E**. Same simulation set up as panel D, but estimation was performed using the RSS likelihood. **F**. Comparing APLL and RSS estimates for risk-increasing and risk-decreasing gene sets for type 2 diabetes.

To model these two scenarios, we propose estimating E [*β*^2^] as a measure of overall signal in the gene set, and E [*β*] as a measure of the coordinated direction-of-effect of genes in a set, with the expectations taken across genes within the gene set (Figure 5B). As opposed to just obtaining enrichment p-values, these estimands have the advantage of being quantitative descriptions of the effect size of the gene set, allowing for direct comparison of a biologically meaningful parameter across gene sets [52].

Analogous to standard random effects models, we modeled the effect sizes within a gene set as a normal distribution (Figure 5B). We fit both the mean, which we denote by *κ*, and variance, denoted by *τ*^2^, for each gene set. We used the likelihood ratio statistic for E [*β*^2^] ≠ 0 versus E [*β*^2^] = 0 to test for significance of the gene set (Appendix J). The test was calibrated under null simulations using either the APLL or the RSS likelihood (Appendix J).

Next, we tested if we could detect burden signal in gene sets. In addition to the 500 null gene sets, we simulated 45 non-null gene sets with 100 genes each: five gene sets with mean effect *κ ≈* 0 (corresponding to gene sets with a mixture of protective and deleterious genes) and 40 gene sets with positive and negative values of *κ* (corresponding to gene programs with a directional effect). All non-null gene sets had a fixed variance of *τ*^2^ = 0.01. We found that both the APLL (Figure 5C) and the RSS likelihood (Appendix J) could be used to recover reasonable, approximately unbiased estimates of the mean effect 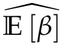 and mean squared effect 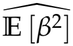. In addition, we were well powered to detect the effect sizes that were simulated, as seen by large deviations from the dashed line representing the null values of E [*β*] = 0 and E [*β*^2^] = 0.

In the previous simulations, effect sizes were independent of LoF carrier frequency. The RSS likelihood works well for those simulations because much of the signal comes from genes with many LoF carriers, where the RSS likelihood is expected to be accurate. However, in real data, genes with larger effects tend to have fewer LoF carriers [7, 34]. Motivated by this observation, we performed a more realistic simulation in which the magnitude of the effect size for each gene increased with increasing estimates of constraint as quantified by *s*_het_ [34]. The APLL continued to recover unbiased estimates for protective and deleterious gene sets (Figure 5D). In contrast, the RSS likelihood breaks down, and the bias is especially apparent in 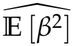. The squared effect estimates for deleterious gene sets show substantial upward bias, while the squared effect estimates for protective gene sets are strongly biased towards zero (Figure 5E). Without accounting for this bias, we would wrongly conclude that the deleterious gene programs have larger effects on the disease compared to protective gene programs.

To assess whether this effect impacts real LoF burden tests, we used the APLL and RSS approaches on traits measured in the AoU dataset. Since we do not have a ground truth effect size for gene sets, we chose to analyze type 2 diabetes. To build deleterious and protective gene sets, we performed gene burden tests on glycated hemoglobin (HbA1c), which is a continuous trait that is highly correlated with (and indeed used to diagnose) type 2 diabetes. We constructed five deleterious and protective gene sets per trait by ascertaining on their reported effect size and tested each gene set for association with the respective binary trait. Although we do not have the ground truth, comparing the estimated effects from the APLL approach against the RSS approach, we can see that the RSS likelihood magnifies the deleterious effects and dilutes the protective effects, consistent with the types of bias we saw in simulations (Figure 5F). Since type 2 diabetes is relatively prevalent in the AoU data set (15%), the differences highlighted here are conservative, and we expect to see even stronger divergence for lower-prevalence diseases.

### Improving individual gene burden effect estimates

Another task that requires the likelihood function is EB, which utilizes hierarchical modeling to improve the effect estimates of individual genes by pooling information across genes. In previous work, we have used such approaches to effectively refine estimates of constraint for short genes [34] and gene burden estimates on mean corpuscular hemoglobin [32]. In an EB approach, we first assume that the true effects *β*_1_, …, *β*_*m*_ are drawn from some shared, global distribution with unknown parameters, which are fit using the observed data. Then, we use this shared distribution as a prior on the effect sizes along with a likelihood to estimate posterior mean effects for each gene (Figure 6A). Using the posterior mean helps stabilize estimates when data is sparse [32, 34].

**Figure 6.**
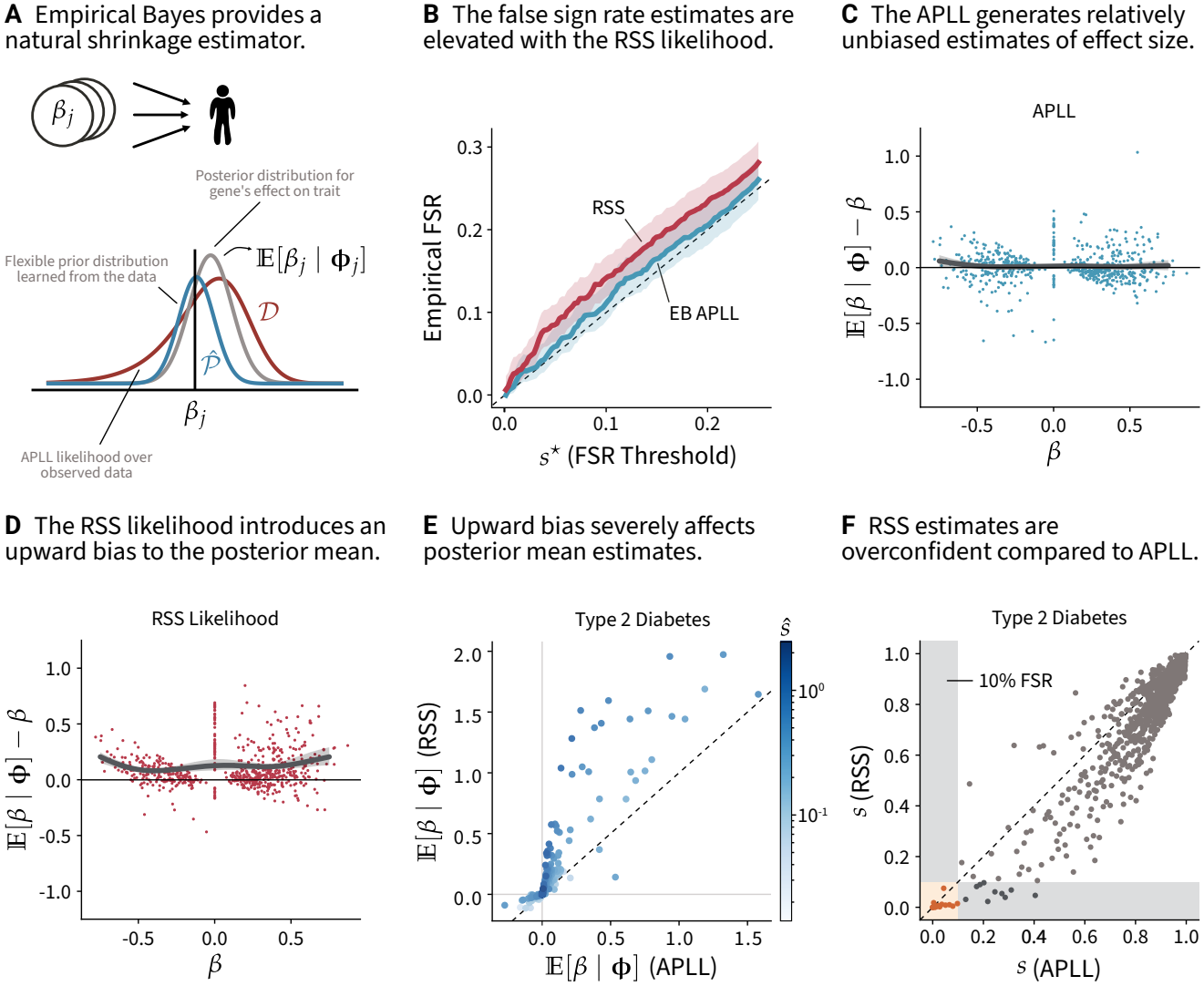
APLLs provide more accurate gene-level estimates of effect sizes when using empirical Bayes. **A**. In the empirical step, an estimate of the distribution 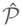 is identified. In the Bayesian step, the distribution is treated as a prior and combined with the likelihood-induced density *D* to get a posterior distribution over the gene effect. **B**. Empirical false sign rate estimates for five independent traits simulated from genotype in the AoU data set. The bands represent 95% confidence bands based on a binomial test for the proportion. **C and D**. Bias in posterior means from EB. Points represent genes, and the line is a kernel regression line with 95% bootstrapped confidence bands. **E and F**. Posterior mean estimates and *s* values for gene effects on type 2 diabetes in the AoU data set using either the APLL or the RSS likelihood.

To highlight how the RSS likelihood and APLL perform on EB tasks, we simulated five traits from the AoU genotype data with a prevalence of 10%, where 90% of the genes have no effect and 10% of genes have an effect drawn from a normal distribution. Since the functional form of the effect size distribution is not known in practice, we implemented an adaptive shrinkage (ASH) distribution [36], which learns a flexible, unimodal distribution on the effect sizes. For each gene, we estimated a *q*-value and an *s*-value [36, 53], which allow for the estimation of the false discovery rate (FDR) and the false sign rate (FSR) respectively. When thresholding on either *q ≤ q*^⋆^ or *s ≤ s*^*⋆*^, the resulting list of genes has an expected FDR of *q*^⋆^ and an expected FSR of *s*^⋆^. Indeed, we observed that for various threshold values, we empirically achieve these rates (Figure 6B and Appendix K). In contrast, the same analysis performed using the RSS likelihood results in inflated empirical FSR and FDR estimates (Figure 6B and Appendix K).

The primary advantage of the APLL over the RSS likelihood in the context of EB can be observed in the bias of the posterior mean estimates. For example, when subsetting to genes with an FDR less than 5% in these simulations, we observed minimal bias in the posterior mean when using the APLL (Figure 6C). In contrast, the RSS likelihood induces a bias in the posterior mean in the expected direction due to the bias in the score test (Figure 6D).

To demonstrate on a complex disease, we used EB to estimate the posterior effect of genes on type 2 diabetes in the AoU dataset using either the APLL or the RSS likelihood. Compared to the APLL posterior mean estimates, the RSS posterior mean estimates for risk-increasing genes were magnified (Figure 6E), and the effect was more pronounced for genes with a larger reported standard error (genes with fewer LoF carriers). Additionally, the estimates of the FSR were systematically overconfident when using RSS compared to the APLL (Figure 6F). At a 10% FSR threshold, for example, the RSS likelihood nominates gene discoveries that the APLL would not. This indicates that using the RSS likelihood can result in inflated FSRs in the set of discovered genes, which occurs due to a combination of learning an inflated effect size distribution and using the biased score effect size for estimating the posterior mean under the RSS likelihood. This highlights that the APLL is indispensable for estimating effect sizes and reliably quantifying the uncertainty in those estimates.

## Discussion

The individual-level PLL from logistic regression contains essentially all the information about the effect of a gene on the focal binary trait present in the data. This likelihood function supports any downstream inference task of interest. In this paper, we introduce the APLL as an asymptotic log-likelihood function that can be used to accurately approximate the individual-level PLL, and which can be approximated using standard logistic regression summary statistics (*e*.*g*., those generated by `regenie`). Our summary-statistics-based likelihoods are highly accurate approximations of the individual-level PLL and are more accurate than RSS-based approaches when used in downstream applications.

Burden testing software is tailored to hypothesis testing, with popular methods focusing on controlling the false positive rate, as opposed to quantitatively estimating effect sizes [39–41]. We chose three vignettes to highlight the added value of the entire likelihood function. First, performing meta-analysis is as simple as summing the APLLs across cohorts. Second, we used the APLLs to rank gene sets by their mean (squared) effects on diseases, which is not traditionally possible with standard enrichment tests that quantify overrepresentation. Finally, we demonstrated how the APLL can be used in an EB framework to improve the estimates of the effects of individual genes. All three tasks require a likelihood function for the summary statistics, and we see much better performance from the APLL compared to the RSS likelihood.

Others have also considered modeling summary statistics from binary trait LoF burden tests, but with various caveats [18, 19, 54–56]. Weiner *et al*. [57] avoid specifying the likelihood function by using a method-of-moments approach similar to linkage disequilibrium score regression [14]. Other approaches place likelihoods on the observed counts [19, 54–56], but are limited to only correcting for discrete covariates and require covariate-stratified counts, which are generally not reported by standard burden testing software. In contrast, the APLL-based approximations provide a full likelihood function and can be generated from publicly-available logistic regression summary statistics from `regenie`, which account for arbitrary covariates.

We provided two approximations to the APLL. We generally recommend using the zeroth-order Taylor series approximation, 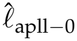, for quick exploratory analyses, and our full EB procedure, 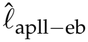, for finalized analyses. There are exceptions, however: our model is based on the assumption that most LoF alleles appear in the heterozygous state, which breaks for any gene with a high frequency of LoF alleles or for genes on the X chromosome. The latter violates our assumptions because `regenie` encodes LoF variants in genes on the X chromosome as having twice the dosage in males. Although our EB approach fails for these genes, in practice, we have found that substituting these with 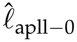 works well for inference. The development of better approximations for these types of genes remains a point of future work.

In this paper, we focused on using summary statistics from `regenie` to build the APLL for genes. There are other popular burden testing software packages, but each provides a slightly different set of summary statistics. For example, SAIGE-GENE [40] uses a saddlepoint approximation instead of Firth correction. These differences require building a bespoke sampling scheme for the posterior covariate contributions depending on what summary statistics **φ** are provided by the method. In the future, it would be beneficial for all burden testing software to report a standardized set of summary statistics that are sufficient to reconstruct the APLL (*e*.*g*., *A, R*, 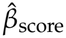, and *ŝ*_score_), including for genes that undergo Firth or saddlepoint approximation fallbacks.

The APLL is a useful tool for connecting publicly-available logistic regression summary statistics for burden tests with underlying parameters of biological interest. We envision that the APLL will make burden tests more accessible to statistical geneticists and easier to combine across cohorts and gene sets.

## Methods

### Inclusion and ethics

No new data was collected in this study. Genotype, phenotype, and healthcare data has been curated and made available to researchers via the All of Us research program. We did not subset individuals based on genetic similarity to modern-day populations or self-reported concepts of race/ancestry/ethnicity. We dropped 1,012 individuals because they were flagged as low-quality whole-genome sequencing samples. A further 1,942 individuals were dropped due to sex chromosome aneuploidy.

### Genotypes

We processed the genetic data and annotated LoF variants based on our approach in a previous study that analyzed data from the UKB [8]. We extracted 15 genotyping principal components (PCs) precomputed and provided by the AoU data set. We also included 20 rare-variant PCs by subsampling 300K rare variants with minor allele count greater than 20 and minor allele frequency (MAF) less than 1%. We used an approximate principal components analysis (PCA) algorithm implemented in FlashPCA2 [58].

We identified high-confidence LoF alleles using Ensembl’s Variant Effect Predictor [59] with the LOFTEE plugin [60]. When multiple consequences were detected, we assigned the most severe consequence (LoF > missense > synonymous). We restricted to sites with an MAF of less than 1%. We further filtered each site to have a misannotation probability of less than 10% based on previously-published misannotation probability estimates [34]. For variants with missing misannotation probability estimates, we first mean-imputed *s*_het_ values for all genes, and then trained a k-nearest neighbors (kNN) regression model with 10 nearest neighbors to impute the misannotation probability using *s*_het_ and allele frequency as the predictors. We have previously shown that this is a useful filter to generate masks for burden testing [8]. We used GENCODE version 39 to define gene intervals [61]. We excluded genes on the Y chromosome and the mitochondrial genome from analysis.

### Phenotypes

We extracted six binary phenotypes with varying prevalences in the AoU data set: glaucoma, ischemic heart disease, type 2 diabetes mellitus, obesity, essential hypertension, and metabolic disease (OMOP CDM Concept IDs: 437541, 4185932, 201826, 433736, 320128, 436670 respectively). We chose all descendants of these ancestor concepts when defining the phenotype. Individuals with a concept were considered cases, while the rest were considered controls. We also extracted three continuous traits: body height, body weight, and glycated hemoglobin (OMOP CDM Concept IDs: 3036277, 3025315, 3004410 respectively). Body mass index (BMI) was calculated using the standard formula using body height and body weight.

### Simulated phenotypes

We simulated traits from burden genotypes and covariates in the AoU data set. We performed three simulations:

1. *Simple:* The true effect was drawn from *N (*0, 0.1^2^).
2. *Mostly-null:* 90% of randomly-chosen genes had no effects, while the remaining 10% had a true effect drawn from *N* (0, 0.25^2^).
3. *Constraint:* The true effect was drawn from *N (*0, (*s*_het_ + 0.05)^2^), where *s*_het_ *∈* [0, 1] is a measure of gene constraint that we retrieved from publicly-available data [34].

Each simulation was repeated five times to generate five replicates, each with newly-sampled effect sizes. For the mostly-null simulation, the same genes were null across all five replicates. Genetic values were calculated using linear scoring implemented in `plink2`. We used the same covariates that we used for our burden tests. Random covariate effects were drawn from *N (*0, 0.1^2^) for each covariate and replicate. We simulated each trait at four different prevalences: *ω ∈ {*0.05, 0.1, 0.25, 0.5*}*.

`regenie` has a computationally-expensive first step that performs whole-genome regression to build predictors of disease probability from common variants, which are used as offsets in the logistic regression model when performing the score test. Since we are not simulating a polygenic background signal, we drew offset values from *N (m, s*^2^), where *m* and *s*^2^ are the sample mean and sample variance of offset values for glaucoma.

### Burden tests

We performed LoF burden tests on real and simulated traits using `regenie` [39]. For whole-genome regression, we extracted biallelic SNPs from the “ACAF Threshold” call set in the AoU data set. We pruned with a 1000-variant sliding window with 100-variant shifts and an *R*^2^ threshold of 0.9. SNPs were then filtered to have MAF >1%, genotype missingness <10%, and Hardy-Weinberg equilibrium (HWE) test p-value >10^*−*15^. For the LoF burden tests, we used the following covariates: age, sex, age-by-sex, age squared, 15 genotyping PCs, 20 rare-variant PCs, and sequencing center. We used the default ‘max’ mask to create burden genotypes.

### Simple logistic regression model

In Figure 2B, we analyzed a simple model of logistic regression discussed in Appendix G. This simple model has no covariates and a fixed intercept, allowing us to derive a closed form for the bias in the score effect size.

In Figure 2C, we used our results for the simple simulation at 25% prevalence. We binned the genes into 12 equal bins based on their true effect size, ranging from −0.3 to 0.3. Each point represents the mean of the true effects in the bin on the horizontal axis and the mean of the bias in the reported effect size on the vertical axis. The CIs represent 95% approximate CIs based on the sample standard error.

### Estimating RSS and APLLs for genes

For all analyses presented in this paper, we took the same approach to estimating the RSS likelihood, zeroth-order APLL, and EB APLL. For the RSS likelihood, we use

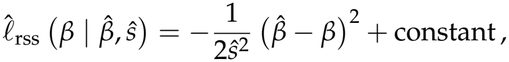

where 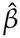 and *ŝ* are the reported effect size and standard error respectively. If we analyzed `regenie` outputs with Firth correction, we used the Firth-corrected effect sizes.

For the zeroth-order APLL, we require an estimate of 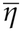 for each gene. This is the mean of the covariate contributions 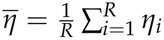for the *R* carriers of the LoF allele. Our estimator is

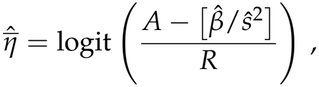

where 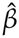 and *ŝ* are the effect size and standard error for the score test. We use approximations for *A* if it is not reported or if Firth correction was performed. The details are covered in Appendix E.

For the EB APLL, we used method-of-moments to estimate the mean *µ*_*η*_ and variance 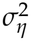 of the distribution of carrier covariate contributions by pooling information across genes (Appendix E). We then assumed that, for a given gene,

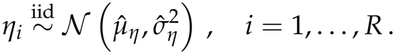

The mapping between the collection of covariate contributions **η** and the observed summary statistics **φ** is deterministic for `regenie`. Because the mapping is deterministic, sampling from *f*_**η**|**φ**_ (*·*) requires sampling from the prior under constraints. We built a constrained Hamiltonian Monte Carlo sampler to generate estimates of **η** given the observed summary statistics **φ**. The details are covered in Appendix E.

Because the computational burden scales with *R*, we performed sampling for genes with *R <* 1000 and used the zeroth-order APLL for genes with *R ≥* 1000, which we found works well in practice. Our model assumptions break for burden genotypes with too many individuals encoded as “2” by `regenie`. This occurs for all genes on the X chromosome because hemizygous LoF states are encoded as a homozygous genotype. Therefore, we use the zeroth-order APLL instead of the EB APLL for all genes on the X chromosome. For genes on the autosomes, we check whether the summary statistics fall within the sampling constraints. Specifically, we check that 0 *< A − S < R* and that 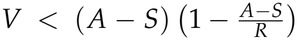, where *S* is the score and *V* is the Fisher information at the null, which we can retrieve from the score test summary statistics. For genes on the autosomes that cannot match our sampling constraints, we also substitute the zeroth-order APLL for the EB APLL.

### Individual-level profile log-likelihood analysis

To demonstrate how well the approximations matched the individual-level PLLs, we estimated the individual-level PLLs for 300 gene-trait pairs across the six binary traits we analyzed in AoU. We chose 50 genes for each of the six binary traits in the AoU data set, resulting in 300 gene-trait pairs. We chose the genes to capture various prevalences, values of *A*, and values of *R* (Appendix H). For these gene-trait pairs, we numerically optimized the individual-level PLLs by fitting a logistic regression model implemented in JAX over a grid of gene burden effect values. We chose three gene-trait pairs (*KRTAP10-5, SYT1*, and *FNDC3B* with type 2 diabetes) to display in Figure 3B.

We separated our 300 PLLs into 264 non-monotone and 36 monotone curves. The analyses presented in Figures 3C, 3D, and 3E are based on the 264 non-monotone curves, while the monotone curves are analyzed in Appendix H. We evaluated all approximations (RSS likelihood, zeroth-order APLL, and EB APLL) on a grid of points between −5 and 5. For Figure 3C, we took the MLE to be the grid point with the largest evaluated log-likelihood. For Figure 3D, we used an LRT CI for the PLL and the approximations, and identified the grid points that corresponded to the interval. We then estimated the Jaccard index of the PLL CI and the approximation’s CI by dividing the length of the intersection by the length of the union of the intervals. We use the LRT rejection rule only as an instructive tool — the LRT is expected to not be calibrated for inference when *R* is small (Appendix E). We also estimated the asymmetry of the PLL CI and compared it to the approximation’s CI in Figure 3E. As described in the main text, asymmetry was defined as

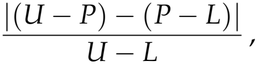

where the CI is the interval [*L, U*] and the peak of the likelihood function is at *P*.

In Figure 3C, we plot the MLE of the 264 non-monotone PLLs against the difference in the MLEs of the PLL and the approximation. To show the trend in the data, we used kernel regression based on an implementation in the `statsmodels` package with a bandwidth parameter of 1. We performed 200 bootstraps across the genes and used the pointwise 2.5th and 97.5th percentiles to generate bootstrap confidence bands around the estimated curve. We used the same kernel regression approach to show the relationship between the asymmetry of the PLL CIs and the asymmetry of the approximation CIs in Figure 3E, but with a bandwidth parameter of 0.05.

### Confidence intervals and p-values from the APLL

Since the individual-level PLL is not quadratic for genes with small *R*, we cannot use the standard Wilks’ theorem approach to construct LRT CIs. Instead, we derived the conditional distribution of the number of case carriers, *A*, under the logistic regression model (Appendix D). We show that this distribution is Poisson binomial (PB), where each unobserved carrier covariate contribution results in disease risk heterogeneity amongst individuals. Since the covariate contributions themselves are unobserved, we used draws from *f*_**η**|**φ**_ (*·*) to get posterior p-values and CIs. Details about the calibration of this approach are discussed in Appendix E. We use an exact tail probability from the PB distribution to generate a two-sided p-value when evaluating statistical properties, since conservativeness is required. For the FDR analysis, we use the mid-p-value.

To assess calibration, power, and coverage, we used the “mostly null” simulations with varying prevalence in Figure 3F. We ran `regenie` with Firth correction and rejected the null for a gene when its Wald 95% CI excluded zero. Separately, we reconstructed EB APLLs from the `regenie` summary statistics without Firth correction and rejected the null based on the PB p-values. To estimate power, we grouped non-null genes by their true effect size, *β*, into bins of width 0.1, while keeping the null genes as a separate bin. At each prevalence level, we pooled across the five replicates and calculated the proportion of genes rejected for each bin. Only bins containing at least 50 gene-replicate pairs are shown.

### Meta-analysis

For the meta-analysis in Figures 4A to 4D, we split the AoU cohort into two equal-size subcohorts, which have a type 2 diabetes prevalence rate of 5% and 25%, respectively. We ran burden tests on type 2 diabetes for each subcohort and the full AoU cohort, using `regenie` with Firth fallback. Effect sizes from the two subcohorts were first combined by inverse-variance weighting (IVW), which assumes that each subcohort’s estimate is approximately normally distributed around a shared true effect. In Figure 4D, combined effect sizes are derived from the summed EB APLLs, with different choices of 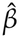 estimators. Details are described in Appendix I.

In Figures 4E and 4F, we combined type 2 diabetes burden test summary statistics from the AoU cohort with the UKB cohort. We obtained UKB summary statistics from Backman *et al*. [11], with the caveat that these summary statistics lack the `CHISQ` column to accurately determine which genes were Firth-corrected by `regenie`. We summarized the summed EB APLLs using 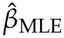.

### Gene set modeling

For the gene set model in Figure 5B, we use the same approach for either the EB APLL or the RSS likelihood. For a gene set, we use the log-likelihood function

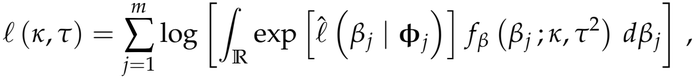

where 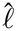 is either the RSS log-likelihood or EB APLL and *f*_*β*_ (*·*) is the normal density on the distribution of unobserved effect sizes. Inference details are discussed in Appendix F. After estimating 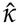 and 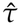, we use an LRT to test for significance. Details are described in Appendix J.

Due to the limitations of numerical integration, our optimizer cannot resolve arbitrarily-small values of *τ*, since these result in a density *f*_*β*_ (*·*) that is numerically indistinguishable from a spike. When a gene set hits this floor, we represent the gene set as an open circle in Figure 5. Note that the LRT is still valid when we hit the boundary. At the boundary, we can generate a valid CI for the mean effect but not the mean squared effect. Therefore, open points in Figure 5 have CIs for the mean effect but not the mean squared effect.

Based on the properties of normal distributions, we use 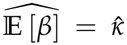 for the mean effect and 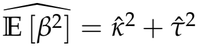 for the mean squared effect. For the mean effect, we use standard errors derived from the observed information matrix and use those to derive CIs displayed in Figure 5. For the mean squared effect, we derive the standard error on the log scale using the observed information matrix, and then map the CI from the log scale to the natural scale.

For Figure 5C, we used our mostly-null simulations at 10% prevalence. For each of the five simulated traits, we created 100 gene sets with 100 genes each using the null genes. The resulting 500 gene sets are plotted as translucent points near the origin. We created 9 gene sets with 100 genes each from the non-null genes, using importance sampling to target specific means on a grid between −0.2 and 0.2 and a standard deviation of 0.1. These gene sets are plotted with solid colors.

For Figures 5D and 5E, we generated realistic gene sets using the constraint simulations at 10% prevalence. We generated 10 gene sets with 100 genes each for each of the five simulated traits. Five gene sets were risk-increasing and five were risk-decreasing. To create gene sets, we ranked genes based on their constraint as measured by *s*_het_, and used the top 500 risk-increasing genes and top 500 risk-decreasing genes to create the five risk-increasing and five risk-decreasing sets respectively.

For Figure 5F, we used burden tests for HbA1c to generate gene sets relevant to type 2 diabetes. We generated 10 gene sets with 100 genes each. Five gene sets were risk-increasing and five gene sets were risk-decreasing. We used the top and bottom 500 genes ranked by their effect size on HbA1c. We evaluated the mean effect and mean squared effect on summary statistics for type 2 diabetes in the AoU data set.

### Gene effect estimation with empirical Bayes

For either the RSS likelihood or the EB APLL, we fit an adaptive shrinkage (ASH) distribution to the unobserved effect sizes [36] for all analyses presented in Figure 6. Given a prespecified grid of variances 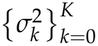 with 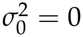, the ASH distribution is

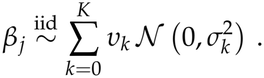

The zeroth component represents a spike, which allows for estimation of Bayesian FDR [36, 53]. Fitting this distribution to the data requires the estimation of **υ**, which is a standard convex optimization problem [36]. For each likelihood, we estimated integrals numerically and then performed optimization using the Cauchy-Simplex algorithm [62]. Inference details are discussed in Appendix F.

To estimate empirical FSRs in Figure 6B, we used our mostly-null simulations at 10% prevalence. We evaluated the empirical FSR at 100 equally-spaced thresholds ranging from 0.01 to 0.5. At each threshold, we performed a binomial test of proportion using `scipy`, and used the point-wise CIs from this test to construct the 95% confidence band displayed in Figure 6B.

We used the same simulations for Figure 6C and 6D. We combined the posterior means across all five traits. We restricted to gene-trait pairs with *q <* 0.05 for both the RSS likelihood and the EB APLL (*i*.*e*., we chose gene-trait pairs with a Bayesian FDR of 5%). We used the same kernel regression approach as for Figure 3C with a bandwidth parameter of 0.25.

We then fit the ASH distribution using either the RSS likelihood or EB APLL for type 2 diabetes in the AoU cohort. The resulting posterior means are displayed in Figure 6E, and the *s*-values are displayed in Figure 6F.

## Data Availability

This study used data from the All of Us Research Program’s Controlled Tier Dataset Version 9, available to authorized users on the Researcher Workbench.

## Code Availability

The `rvlrs` package is available on GitHub at https://github.com/nikhilmilind/rvlrs. Scripts used to analyze data and generate figures can be found on Zenodo at https://doi.org/10.5281/zenodo.24848422.

## Large Language Model Usage

During the preparation of this work, the author(s) used Claude by Anthropic for draft editing, refining mathematical results, and identifying proof strategies. The author(s) reviewed and edited the output as needed and take full responsibility for the content of the published article.

## Acknowledgments

We thank the members of the Pritchard lab for their feedback on this project and manuscript. We gratefully acknowledge All of Us participants for their contributions, without whom this research would not have been possible. We also thank the National Institutes of Health’s All of Us Research Program (https://allofus.nih.gov/) for making available the participant data examined in this study. Computing for this project was performed on the Sherlock High-Performance Computing Cluster. We thank Stanford University and the Stanford Research Computing Center for providing computational resources and support that contributed to this research. N.M. was supported by a National Science Foundation Graduate Research Fellowship and Stanford’s Knight-Hennessy Scholars Program. H.Z. was supported by Stanford Biology Department’s graduate student assistantship and the Stanford Center for Computational, Evolutionary and Human Genomics. This work was supported by the National Institutes of Health (R01HG011432, R01HG008140, and R01HG014005 to J.K.P.).

## Author Contributions

**N.M**. Methodology, Software, Formal Analysis, Data Curation, Writing – Original Draft, Visualization. **H.Z**. Methodology, Software, Formal Analysis, Data Curation, Writing – Original Draft, Visualization. **J.K.P**. Conceptualization, Methodology, Writing – Original Draft, Supervision, Project Administration, Funding Acquisition. **J.P.S**. Conceptualization, Methodology, Writing – Original Draft, Supervision, Project Administration, Funding Acquisition.

## Appendix

### A Motivation and notation

Loss-of-function (LoF) variants affect gene dosage [1, 2], and consequently have measurable effects on complex traits and diseases [1, 3, 4]. Our goal is to identify genes that have non-zero effects on complex diseases and quantify their effect. Since LoF variants are rare, the standard approach is to create a burden genotype and test for the burden effect of the gene on the complex disease [5].

There are multiple approaches to perform statistical inference on the burden effect, the most common being the score test. However, this approach only provides a point estimate of the effect, which is biased and does not capture all the information about the parameter. If practitioners are interested in other types of effect estimates (*e*.*g*., maximum likelihood estimates), they cannot be derived from the summary statistics produced by a score test.

In contrast, the likelihood function captures all the information about the parameter in a rigorous sense. Having access to the likelihood function allows us to perform not only the routine score test implemented in state-of-the-art burden test software, but also any other likelihood-based effect estimate. In addition, we can use the likelihood function as a part of a hierarchical or Bayesian model. Such hierarchical models have been very successful for modeling the properties of common variants (*e*.*g*., heritability enrichment [6, 7], colocalization [8], fine-mapping [9]).

However, it is impractical for burden testing software to export the entire likelihood function for each gene that is tested, and the score test is preferred precisely for its computational efficiency. Instead, following similar work for continuous traits [10], we aim to derive an approximation for the likelihood function based on the score test summary statistics that are commonly reported by burden test software.

#### A.1 Notation

Throughout this appendix, we will use uppercase letters to denote random variables (*e*.*g*., *X*, **X**, or 𝔛) and lowercase letters to denote realizations (*e*.*g*., *x*, **x**, or 𝔵). Greek letters do not follow this convention, and the reader should be able to infer if the object is random or a realization based on context. We will use regular font face for scalar values (*e*.*g*., *x* or *X*), bold font face for vector values (*e*.*g*., **x** or **X**), and Fraktur glyphs for matrices (*e*.*g*., 𝔵 or 𝔛). Sets will be denoted using calligraphic glyphs (*e*.*g*., 𝒳). We use *f* (*·*) to represent probability density or probability mass functions, with the subscript indicating which law the density is associated with (*e*.*g*., *f*_*Y*|*X*_ (*·*)). If the density is indexed by a parameter, it will be indicated in the arguments (*e*.*g*., *f*_*Y*|*X*_ (*·*; *θ*)). The order of the arguments, when needed, will match the law (*e*.*g*., *f*_*Y*|*X*_ (*y* | *x*; *θ*)). For the likelihood function (denoted *L* (*·*)) and the log-likelihood function (denoted ℓ (*·*)), we will clarify in the text which underlying model it is associated with. For a random variable *X*, an arbitrary law will be denoted *P*_*X*_ (*θ*), where the parameter *θ* indexing the law will be an optional argument. For well-known distributions, we will use standard notation. We use ℙ (*·*) to represent probability statements, E [*·*] to represent expectations, and V [*·*] to represent the variance. If unclear from context, the expectation with respect to a particular density *f* (*·*) will be denoted E _*f* (*·*)_ [*·*]. The indicator function is I [*·*]. Random variables are generally indexed by individual (*e*.*g*., *X*_*i*_ represents the value for the *i*-th individual for *i* = 1, …, *n*). For properties that are common for the collection of random variables, we will drop the subscript (*e*.*g*., E [*X*] = E [*X*_*i*_] for all *i* = 1, …, *n*). If not specified, ‖·‖ will represent the Euclidean norm for vectors and the induced spectral norm for matrices. Deterministic and stochastic orders (*i*.*e*., *o* (*·*), *o*_*p*_ (*·*), and *O*_*p*_ (*·*)) are always with respect to *n →* ∞. Notation is summarized in Table A.1.

**Table A.1.** Common notation that is used throughout this appendix.

| **Symbol** | **Description** |
|---|---|
| *X*, **X**, 𝔛 | Random variables (scalar, vector, and matrix, respectively) |
| *x*, **x**, 𝔵 | Realizations of the corresponding random variables |
| 𝒳 | A set |
| *X<sub>i</sub>* | Value of the random variable for the *i*-th individual, *i* = 1, . . . , *n* |
| 𝔼 [*X*] | Shorthand for 𝔼 [*X<sub>i</sub>*] when the property holds for all *i* = 1, . . . , *n* (subscript dropped) |
| *f* (·) | Probability density or probability mass function; the subscript indicates the associated law (*e.g.*, *f<sub>Y\|X</sub>* (·)) |
| *f<sub>Y\|X</sub>* (*y* \| *x* ; *θ*) | Density indexed by the parameter *θ*; argument order matches the law |
| *L* (·) | Likelihood function (associated model clarified in the text) |
| ℓ (·) | log-likelihood function (associated model clarified in the text) |
| 𝒫<sub>*X*</sub> (*θ*) | Arbitrary law of *X*; the indexing parameter *θ* is an optional argument |
| ℙ (·) | Probability statement |
| 𝔼 [·] | Expectation |
| 𝔼<sub>*f*(·)</sub> [·] | Expectation with respect to the density *f* (·) |
| 𝕍 [·] | Variance |
| 𝕀 [·] | Indicator function |
| ‖·‖ | Euclidean norm for vectors and induced spectral norm for matrices (unless otherwise specified) |
| *o* (·), *o<sub>p</sub>* (·), *O<sub>p</sub>* (·) | Deterministic and stochastic orders, always with respect to *n* → ∞ |

#### A.2 Variables

All variables are defined upon first introduction. The key variables in various sections are summarized in Table A.2 for reference. Some symbols are overloaded, but it will be clear from context which definition we are referring to.

**Table A.2.**
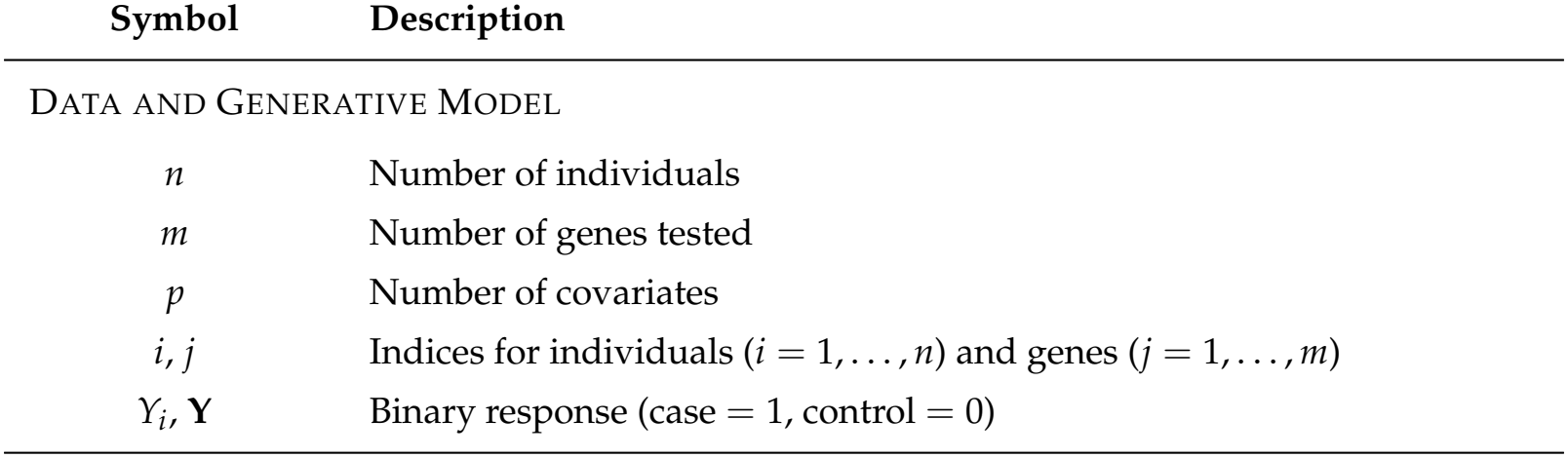
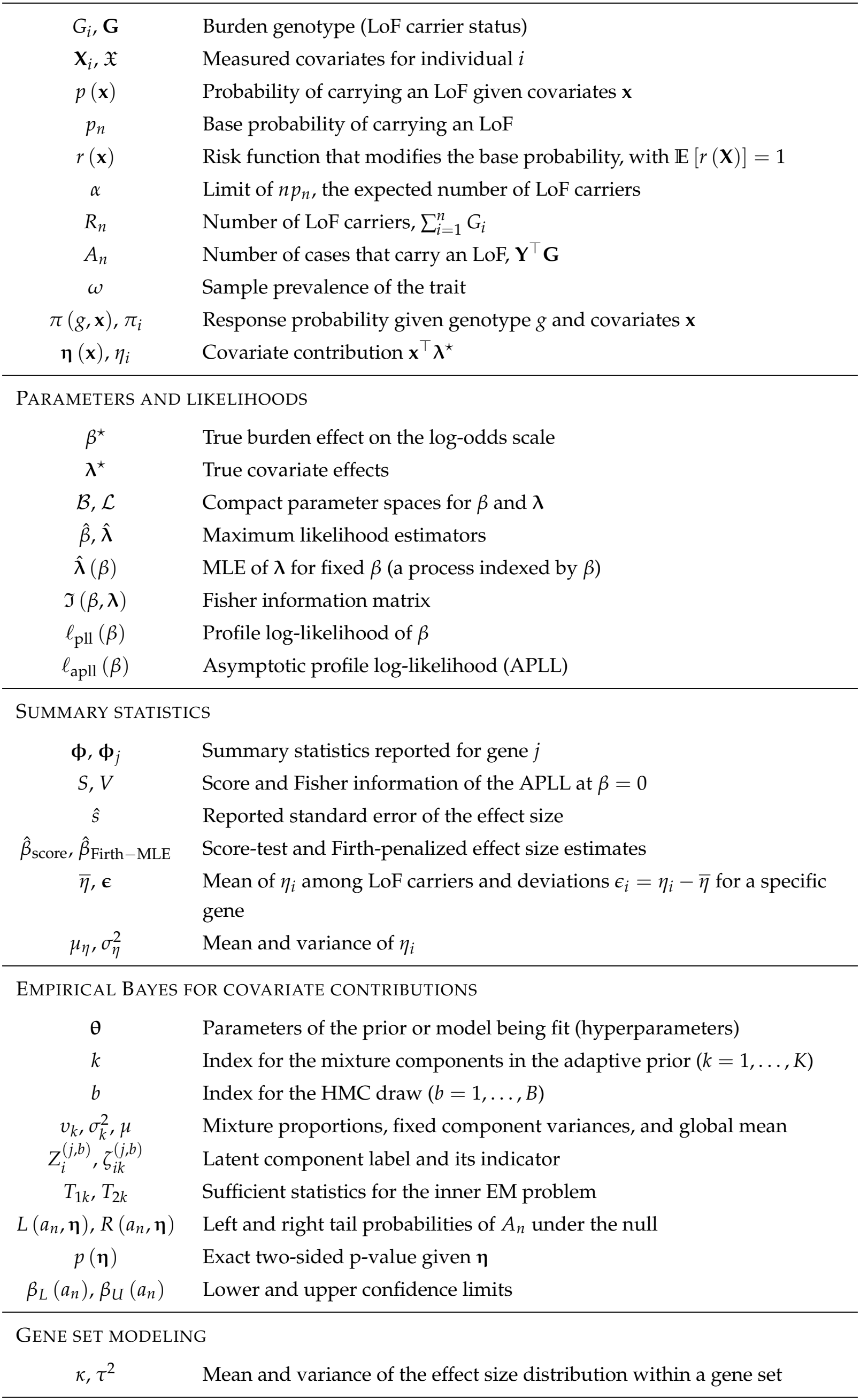
Variable names used throughout this appendix.

| **Symbol** | **Description** |
|---|---|
| Data and Generative Model |  |
| *n* | Number of individuals |
| *m* | Number of genes tested |
| *p* | Number of covariates |
| *i*, *j* | Indices for individuals (*i* = 1, . . . , *n*) and genes (*j* = 1, . . . , *m*) |
| *Y<sub>i</sub>*, **Y** | Binary response (case = 1, control = 0) |
| *G<sub>i</sub>*, **G** | Burden genotype (LoF carrier status) |
| **X**<sub>*i*</sub>, 𝔛 | Measured covariates for individual *i* |
| *p* (**x**) | Probability of carrying an LoF given covariates **x** |
| *p<sub>n</sub>* | Base probability of carrying an LoF |
| *r* (**x**) | Risk function that modifies the base probability, with 𝔼 [*r* (**X**)] = 1 |
| *α* | Limit of *np<sub>n</sub>*, the expected number of LoF carriers |
| *R<sub>n</sub>* | Number of LoF carriers, ∑<sub>*i*=1</sub><sup>*n*</sup> *G<sub>i</sub>* |
| *A<sub>n</sub>* | Number of cases that carry an LoF, **Y**<sup>⊤</sup>**G** |
| *ω* | Sample prevalence of the trait |
| *π* (*g*, **x**), *π<sub>i</sub>* | Response probability given genotype *g* and covariates **x** |
| **η** (**x**), *η<sub>i</sub>* | Covariate contribution **x**<sup>⊤</sup>**λ**<sup>⋆</sup> |
| Parameters and likelihoods |  |
| *β*<sup>⋆</sup> | True burden effect on the log-odds scale |
| **λ**<sup>⋆</sup> | True covariate effects |
| ℬ, ℒ | Compact parameter spaces for *β* and **λ** |
| *β̂*, **λ̂** | Maximum likelihood estimators |
| **λ̂** (*β*) | MLE of **λ** for fixed *β* (a process indexed by *β*) |
| ℑ (*β*, **λ**) | Fisher information matrix |
| ℓ<sub>pll</sub> (*β*) | Profile log-likelihood of *β* |
| ℓ<sub>apll</sub> (*β*) | Asymptotic profile log-likelihood (APLL) |
| Summary statistics |  |
| **ϕ**, **ϕ**<sub>*j*</sub> | Summary statistics reported for gene *j* |
| *S*, *V* | Score and Fisher information of the APLL at *β* = 0 |
| *ŝ* | Reported standard error of the effect size |
| *β̂*<sub>score</sub>, *β̂*<sub>Firth−MLE</sub> | Score-test and Firth-penalized effect size estimates |
| *η̅*, **ϵ** | Mean of *η<sub>i</sub>* among LoF carriers and deviations *ϵ<sub>i</sub>* = *η<sub>i</sub>* − *η̅* for a specific gene |
| *μ<sub>η</sub>*, *σ*<sub>*η*</sub><sup>2</sup> | Mean and variance of *η<sub>i</sub>* |
| Empirical Bayes for covariate contributions |  |
| **θ** | Parameters of the prior or model being fit (hyperparameters) |
| *k* | Index for the mixture components in the adaptive prior (*k* = 1, . . . , *K*) |
| *b* | Index for the HMC draw (*b* = 1, . . . , *B*) |
| *υ<sub>k</sub>*, *σ*<sub>*k*</sub><sup>2</sup>, *μ* | Mixture proportions, fixed component variances, and global mean |
| *Z*<sub>*i*</sub><sup>(*j*,*b*)</sup>, *ζ*<sub>*ik*</sub><sup>(*j*,*b*)</sup> | Latent component label and its indicator |
| *T*<sub>1*k*</sub>, *T*<sub>2*k*</sub> | Sufficient statistics for the inner EM problem |
| *L* (*a<sub>n</sub>*, **η**), *R* (*a<sub>n</sub>*, **η**) | Left and right tail probabilities of *A<sub>n</sub>* under the null |
| *p* (**η**) | Exact two-sided p-value given **η** |
| *β<sub>L</sub>* (*a<sub>n</sub>*), *β<sub>U</sub>* (*a<sub>n</sub>*) | Lower and upper confidence limits |
| Gene set modeling |  |
| *κ*, *τ*<sup>2</sup> | Mean and variance of the effect size distribution within a gene set |

### B Logistic regression for rare variant burden tests

We model a population of *n* individuals with binary response *Y*_*i*_ *∈ {*0, 1*}* for *i* = 1, …, *n. Y*_*i*_ = 1 corresponds to the *i*-th individual being a “case” (often a disease), and *Y*_*i*_ = 0 corresponds to the *i*-th individual being a “control” (often healthy). The binary responses are collected into a vector **Y** *∈ {*0, 1*}*^*n*^. Each individual also has a *burden genotype G*_*i*_ *∈ {*0, 1*}* for *i* = 1, …, *n*, which is a composite genotype where *G*_*i*_ = 1 indicates that the *i*-th individual carries any LoF within the gene, and *G*_*i*_ = 0 indicates that the *i*-th individual does not carry any LoF. While we use LoF variants to be concrete, this setup applies to any burden test where burden genotypes are coded in this way. These individual burden genotypes are collected into a vector **G** *∈ {*0, 1*}*^*n*^. Additionally, we measure covariates **X**_*i*_ *∈* ℝ^*p*^ for *i* = 1, …, *n* that influence the probability of having the disease, and are collected into a matrix 𝔛 *∈* ℝ^*n×p*^. Throughout we consider the regime where *n ≫ p* as is standard in realistic burden tests. We assume that the covariates are drawn from some arbitrary distribution that admits a density, with fairly modest conditions on the moments:

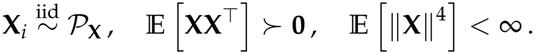

The burden genotype of an individual is modeled as

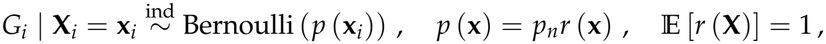

where *p* (**x**) is the probability of carrying the rare variant given the covariates **x**. We model this as some base probability *p*_*n*_ *>* 0 along with some risk function *r* (**x**) *∈* (0, ∞) that modifies the base probability depending on the covariate contributions (*e*.*g*., due to stratification). In our notation, the logistic regression model is

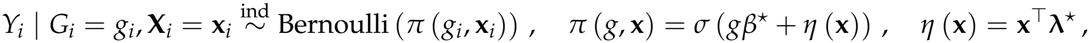

where *π*_*i*_ = *π* (*G*_*i*_, **X**_*i*_) is the response probability for the *i*-th individual, *η*_*i*_ = *η* (**X**_*i*_) is the effect of the covariates for the *i*-th individual, and *σ* (*·*) is the sigmoid function. *β*^*⋆*^ *∈ ℬ* and **λ**^⋆^ *∈ ℒ* are the burden effect and covariate effect respectively, and we assume that *ℬ × ℒ* is a compact convex set that does not grow with *n*, since we do not expect the burden effect or covariate effect to be arbitrarily large — while we expect increasingly-larger sample sizes to capture genes with larger effects, we assume in practice that the effects are bounded, as extremely large effects are likely to be lethal.

The number of LoF carriers for a given gene is expected to be very small compared to the sample sizes achieved in modern biobanks. Let 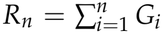 be the number of LoF carriers, and let 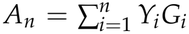 be the number of case LoF carriers. To model this rare carrier regime, we will assume that E [*R*_*n*_] = *np*_*n*_ = *α* + *o* (1), which means that the expected number of LoF carriers converges to some constant value *α*. We call this the *rare-variant limit* of the logistic regression model. Under this limit, 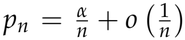 (and thus the entire generative model) changes with *n*. We envision the generative process as sampling *n* new samples from the *n*th generative model, thus creating a triangular array of random variables.

Under our asymptotic assumptions about *p*_*n*_, 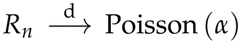 due to Le Cam’s theorem (Lemma L.2). We order the samples so that the first *R*_*n*_ individuals are LoF carriers, and the last *n − R*_*n*_ individuals do not carry LoF variants. That is,

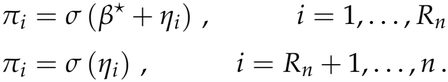

We assume that these tests are performed for *m* genes, and so individuals will have genotypes for each gene *G*_*ij*_, there will be per-gene rare allele counts *R*_*nj*_ and per-gene burden effects 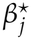, and so on. We will suppress the gene-level index *j* = 1, …, *m* from notation whenever possible, however, to improve clarity for gene-specific values.

Throughout this appendix, we use simulations of this generative model under the rare-variant limit to demonstrate key results. For instance, at *n* = 1000, we can see that the simulated *R*_*n*_ closely approximate the expected Poisson distribution (Figure B.1). Unless stated otherwise, the standard simulation is run with *n* = 1000 individuals, *p* = 10 covariates, a prevalence of *ω* = 0.1, an expected rare variant count of *α* = 10, a genetic effect size of *β*^*⋆*^ = 0, covariate effects drawn from 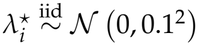, and *ℬ* = [*−*5, 5].

**Figure B.1.**
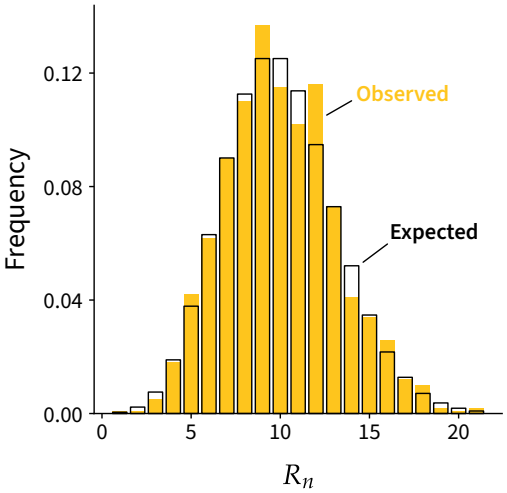
Under simulation with *n* = 1000 and an expected carrier count of *α* = 10, we observe that *R*_*n*_ approximately follows a Poisson distribution with mean *α* = 10.

#### B.1 Full likelihood

Recall that logistic regression typically models the conditional distribution of **Y** given **G** and 𝔛. We are interested in inference in the family of models

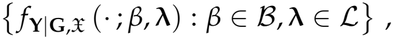

where the family of probability mass functions is indexed by the parameters *β* and **λ**. The likelihood function under this model is

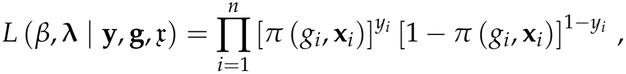

and the log-likelihood function is

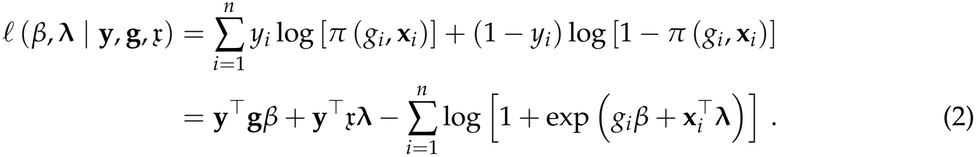

#### B.2 Profile likelihood

Since we are only concerned with inference about *β*^⋆^, **λ**^⋆^ is a nuisance parameter. From a frequentist perspective, the general approach is to take the *profile likelihood* of *β* by maximizing the full likelihood with respect to **λ**. The profile likelihood is well-studied [11], and although it is not a proper likelihood, it tends to work well for inference in large samples. Therefore, our goal is to approximate the profile log-likelihood (PLL) using summary statistics reported by burden test software.

The global maximum likelihood estimators (MLEs) for our parameters are

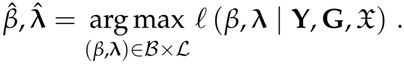

We can split this optimization into two steps. First, for a fixed *β*, we can estimate

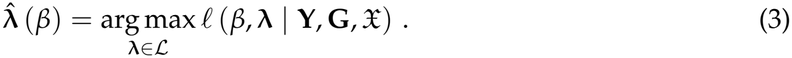

This can be interpreted as the maximum likelihood estimator of **λ**^⋆^, assuming that the data is generated with a genetic effect that is fixed at *β*. Note that, more formally, 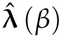 is a stochastic process indexed by *β*, which we can treat as a random vector-valued function of *β*. Then, we can define the PLL for *β*^⋆^ as

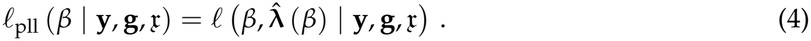

which is itself a stochastic process indexed by *β*. As we prove below in Lemma L.3, both 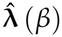 and ℓ_pll_ (*β* | **y, g**, 𝔵) are continuous functions of *β*.

### C Asymptotic profile log-likelihood

In our rare-variant limit of the logistic regression model, we expect the information about **λ**^⋆^ to grow with *n*, while the information about *β*^⋆^ is effectively finite. Thus, we can be arbitrarily precise about the covariate effects compared to the focal burden effect. To understand how the PLL behaves in our rare-variant limit, we show the following results.

First, in Results C.1, C.2, and C.3, we build up to the key result that the stochastic process 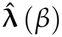 converges uniformly in *β ∈ ℬ* to **λ^⋆^**. This suggests that a good candidate for the asymptotic profile log-likelihood (APLL) is

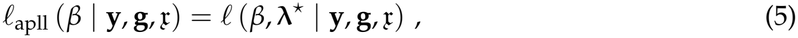

where we plug in **λ**^⋆^ in place of 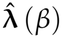 in (4). In fact, this approximation can be made rigorous — in Result C.5, we show that the difference between the APLL and the PLL becomes asymptotically negligible, up to an *O*_*p*_ (1) additive constant that does not depend on *β*. Indeed, this property means that the difference in likelihood ratio test (LRT) statistics that are estimated using the APLL and the PLL becomes asymptotically negligible uniformly over *β ∈ ℬ* (Result C.4), and the difference in total variation between the posterior distributions induced by the APLL and the PLL is asymptotically negligible (Result C.6).

To confirm these formal convergence results and to empirically estimate the rate of convergence under simulation, we used a grid of *n* values that range from 10^3^ to 10^4.5^. We ran 200 simulations per choice of *n*. First, we analyzed 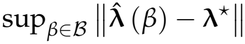, which indeed converges to zero as we increase *n*. Although we do not explicitly derive the rate of convergence, 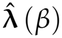 appears to achieve the standard rate of 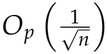 (Figure C.1).

**Figure C.1.**
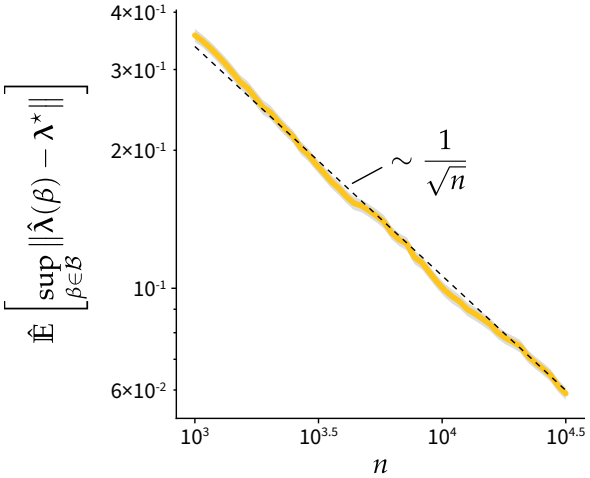
Under simulation, we observe that 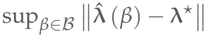 decreases with *n* at a rate of 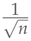 (black dashed lined).

Next, we analyzed the convergence of 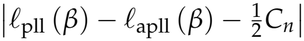 to zero, as derived in Result C.5. We observed that this convergence occurs at the standard rate of 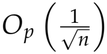 (Figure C.2). The *O*_*p*_ (1) constant, *C*_*n*_, is an LRT statistic for the fitted covariate effects versus the true parameter **λ**^⋆^, and seems to converge to a 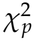 distribution where *p* = 10 is the number of covariates used in the simulation.

**Figure C.2.**
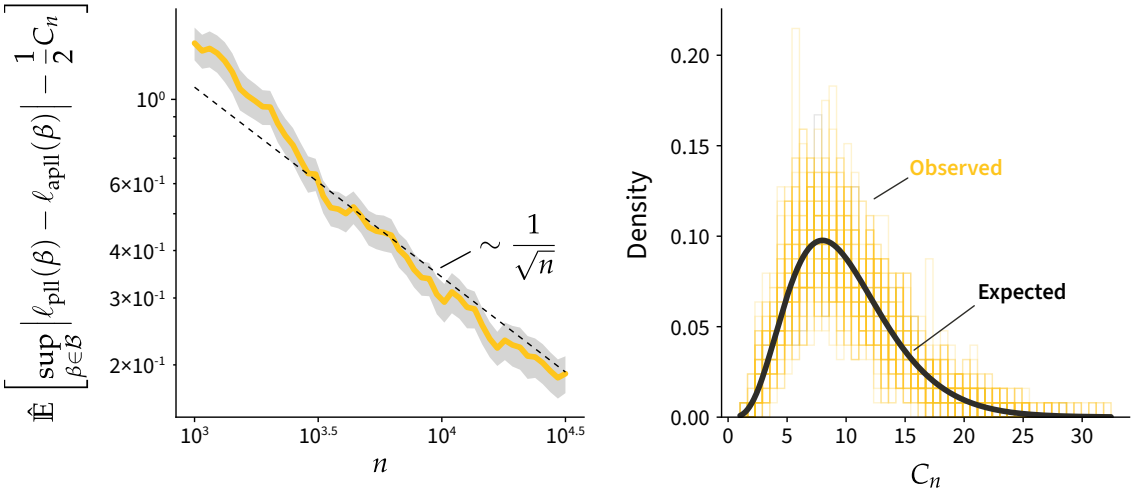
(Left) Under simulation, we observe that 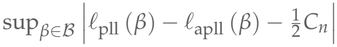 decreases with *n* at a rate of 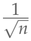 (black dashed line). (Right) In the same simulations, the distribution of *C*_*n*_ for various values of *n* (yellow line histograms) seem to achieve a 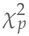 distribution, where *p* = 10 is the number of covariates used in the simulation.

Our key result for frequentist inference is that the worst-case difference in the LRT statistics calculated using the PLL and the APLL converges to zero as *n* grows (Result C.4). Indeed, we observe that sup_*β∈ℬ*_ |Λ_pll_ (*β*; *β*_0_) *−* Λ_apll_ (*β*; *β*_0_) | is decreasing with *n*, and appears to do so at a rate of 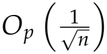 (Figure C.3).

**Figure C.3.**
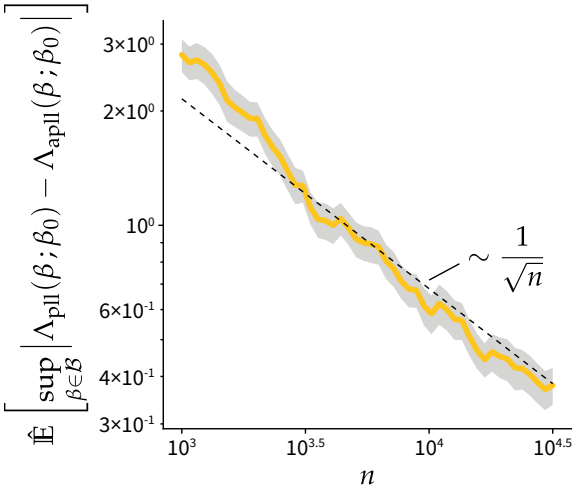
Under simulation, we observe that sup_*β∈ℬ*_ |Λ_pll_ (*β*; *β*_0_) *−* Λ_apll_ (*β*; *β*_0_) | decreases with *n* at a rate of 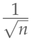 (black dashed line).

Our key result for Bayesian inference is that the difference in posterior distributions, measured using total variation distance, converges in probability to zero as *n →* ∞ (Result C.6). To test this, we placed a truncated normal prior, with mean zero and variance one, on *β ∈ ℬ*. Then, we estimated posterior distributions using Riemann integration and computed their total variation distance with increasing *n*. As expected, we observe that this distance is decreasing, and appears to do so at a rate of 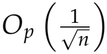 (Figure C.4).

**Figure C.4.**
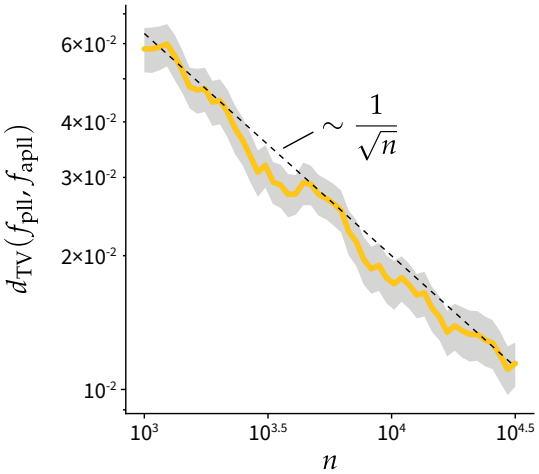
Under simulation, we observe that *d*_TV_ (*f*_pll_, *f*_apll_) decreases with *n* at a rate of 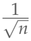 (black dashed line).

#### C.1 Key results

Showing that 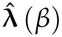 converges in probability to **λ**^⋆^ for any given *β* is a statement about the consistency of 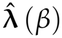. The standard approach for demonstrating consistency in M-estimation theory is a two-step approach. First, we have to demonstrate that the random function that is being maximized to obtain 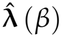 (the objective function) is getting close to some population-level target function in a rigorous manner. Second, we have to show that the maximizer of the target function is the parameter of interest, **λ^⋆^**.

Since 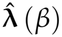 is the MLE, the random function that we maximize to obtain the estimate is the full likelihood (2). In the rare variant limit, we expect the number of LoF carriers to remain finite while the number of non-carriers goes to infinity. Therefore, the target function for our MLE is the same as that of a logistic regression model on the non-carriers only (*i*.*e*., a regression with only the covariates). Since this is a standard logistic regression model, from well-known properties of logistic regression, we know that its target function is maximized at **λ**^⋆^.

##### Result C.1

**Pointwise convergence of** 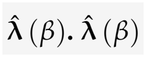 *converges pointwise in probability to* **λ**^*⋆*^:

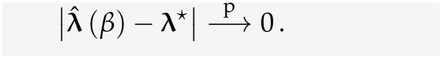

*Proof*. Following the standard approach in M-estimation theory, we define the stochastic process that is being maximized as,

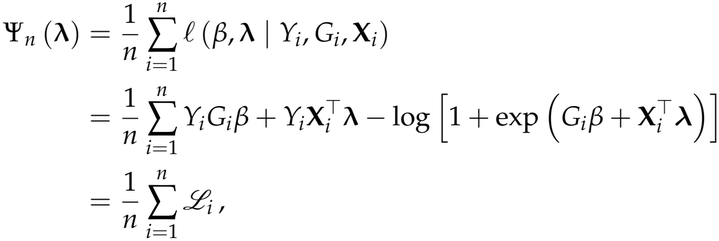

where for clarity, we defined *ℒ*_*i*_ = *l*(*β*, **λ** | *Y*_*i*_, *G*_*i*_, **X**_*i*_). Note that, by definition in (3), 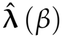 is the maximizer of Ψ_*n*_ (**λ**).

We follow Proposition 7.2 in [12] to show consistency of 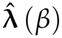 for a fixed value of *β*. While most approaches require uniform convergence of Ψ_*n*_ (**λ**) to the target function, Proposition 7.2 is specifically for concave objective functions and requires only pointwise convergence.

The following conditions defined in Proposition 7.2 from [12], which are sufficient to ensure that 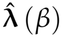 is well-defined, are satisfied within our model via assumption or construction:

i. *ℒ* (the space that **λ** lives in) is convex;
ii. Ψ_*n*_ (**λ**) is a concave function of **λ** for any values of **Y, G**, and 𝔛; and
iii. Ψ_*n*_ (**λ**) is measurable (which follows because it is continuous). Next, we define the population-level target function

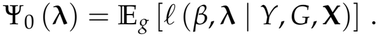

Note that this target represents the expectation of the log-likelihood with respect to the density *g* (*y*, **x**; **λ**^⋆^), which we define as the joint distribution of *Y* and **X** for a standard logistic regression model with no genotype (*i*.*e*., a logistic regression model with only the covariates).

To demonstrate consistency via Proposition 7.2 [12], we need to demonstrate

1. (identification) Ψ_0_ (**λ**) is uniquely maximized at some **λ**_0_ *∈ ℒ*;
2. (pointwise convergence) Ψ_*n*_ (**λ**) converges pointwise to Ψ_0_ (**λ**) for all **λ** *∈ ℒ*.

##### Identification

For identification, it is sufficient to assume that the data are independent and identically distributed, and that E [**XX**^⊤^] is non-singular (Equation 7.2.13 and Example 7.9 in [12]).

##### Pointwise convergence

We will demonstrate pointwise convergence in two steps. First, we will show that the objective function Ψ_*n*_ (**λ**) is asymptotically equivalent to a function 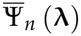 within the triangular array of our rare-variant limit. Second, we will show that 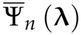 converges to the desired target function, Ψ_0_ (**λ**). To be more precise, we will show that 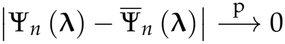 and 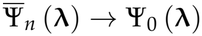, which implies that 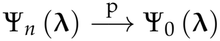.

First, we define the asymptotically-equivalent function within the triangular array,

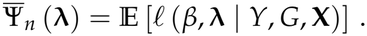

The first convergence, 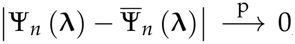, can be demonstrated using a weak law of large numbers (WLLN) result for triangular arrays (Theorem 2.2.6 in [13]). For this theorem to hold, we need to show that

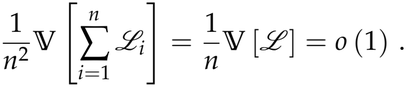

We can bound the variance by noting that

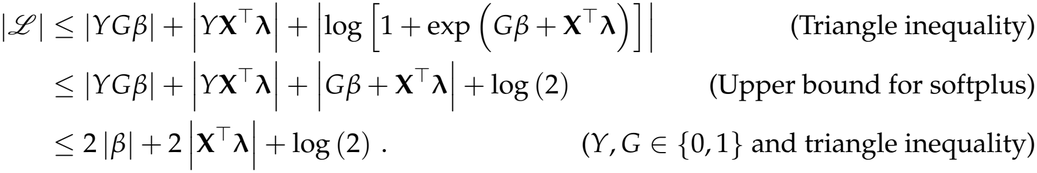

Using Jensen’s inequality for the map *x ↦ x*^2^ (*i*.*e*., (*x* + *y* + *z*)^2^ *≤* 3 (*x*^2^ + *y*^2^ + *z*^2^)) gives a bound on the squared value,

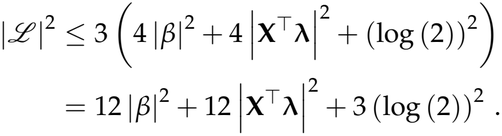

For the expectation of |ℒ|^2^ to be finite, we require that E[**XX**^**⊤**^] has finite entries, which is to say that E [|*X*_*i*_*X*_*j*_|] *<* ∞ for all *i* and *j*. Since 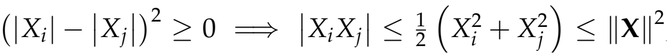, we can bound the expectation of each entry with E[|*X*_*i*_*X*_*j*_|] *≤* E[∥**X∥** ^2^]. By the Cauchy-Schwarz inequality, 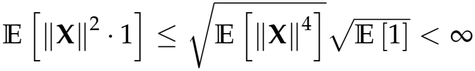 because E [∥**X∥**^4^]*<* ∞ by assumption. Therefore, each entry of E[ **XX**^**⊤**^] has a finite expectation because |E [*X*_*i*_*X*_*j*_]| *≤* E[|*X*_*i*_*X*_*j*_|], and

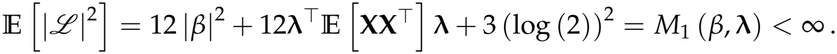

Note that this bound is uniform across *n*. Since

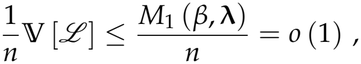

we can conclude that 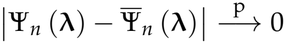.

For the second convergence, 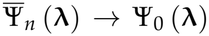, we start by analyzing 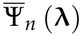. We use the law of total expectation to decompose

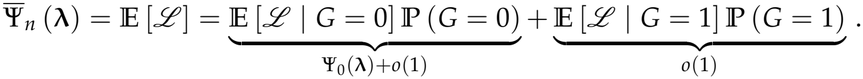

We will now establish that the first term converges to Ψ_0_ (**λ**), while the second term vanishes, starting with the first term. Note that the conditional density of **X** given *G* = 0 is

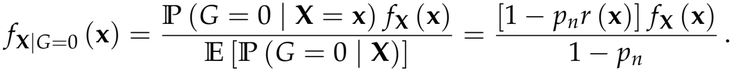

Therefore, the expectation in the first term can be written as

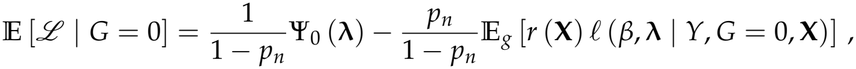

because the density *g* (*y*, **x**; **λ**^⋆^) is equivalent to *f*_*Y*|*G*=0,**X**_ (*y* | **x**; **λ**^⋆^) *f*_**X**_ (**x**) within our triangular array. Note that ℙ (*G* = 0) = E [ℙ (*G* = 0 | **X**)] = 1 *− p*_*n*_E [*r* (**X**)] = 1 *− p*_*n*_. Putting it together, the first term is

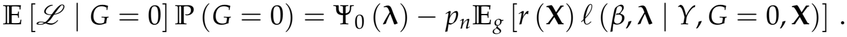

We prove below in Lemma L.1 that the second moment of *r* (**X**) is bounded. We have also shown that the second moment of *ℒ* is bounded, and so the expectation in the second term in the expression above is bounded by some finite constant *M*_2_ (*β*, **λ**) by the Cauchy-Schwartz inequality. In addition, *p*_*n*_ = *o* (1) by assumption. Thus, we can write

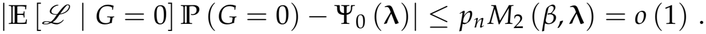

Next, we will show that E [*ℒ* | *G* = 1] ℙ (*G* = 1) vanishes. The expectation is finite, because we have already bounded |*ℒ* | above, and therefore

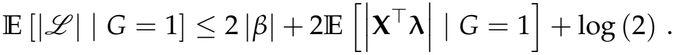

The conditional distribution of **X** given *G* = 1 is

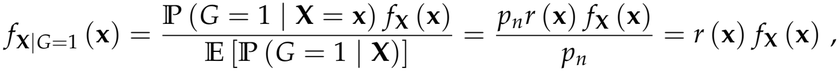

and consequently

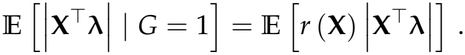

To show that this expectation is finite, note that 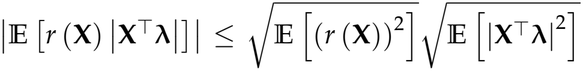 by the Cauchy-Schwarz inequality. Since *r* (**X**) has a finite second moment (again by Lemma L.1) and we have shown above that E [|**X**^⊤^**λ**|^2^] is finite, we have that E [|**X**^⊤^**λ**| | *G* = 1] *<* ∞. Therefore, we have some finite bound E [|*ℒ* | | *G* = 1] *≤ M*_3_ (*β*, **λ**) that is uniform over *n*. Note that ℙ (*G* = 1) = E [ℙ (*G* = 1 | **X**)] = *p*_*n*_E [*r* (**X**)] = *p*_*n*_ = *o* (1). Therefore, the second term is bounded by

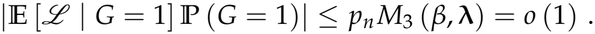

Putting it all together, noting that the *o* (1) term inside the sum does not depend on *i*,

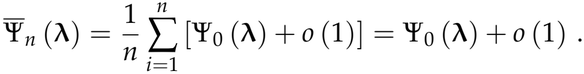

Therefore, 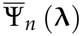 converges deterministically to Ψ_0_ (**λ**).

To recapitulate, we have shown that 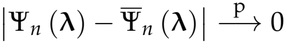 and 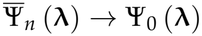. To see that this implies convergence of Ψ_*n*_ (**λ**) to Ψ_0_ (**λ**), we use the triangle inequality,

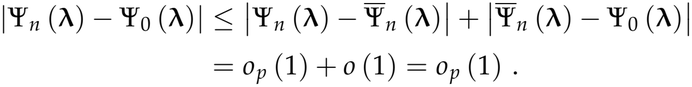

Thus, we have shown that 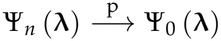. That is, the objective function converges pointwise in probability to the target function.

Therefore, applying Proposition 7.2 from [12], 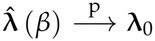. Since 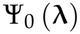 represents the expected log-likelihood for logistic regression without the genotype, by the well-known properties of logistic regression, we know that Ψ_0_ (**λ**) is maximized at **λ**^⋆^ (*i*.*e*., **λ**_0_ = **λ^⋆^**). Thus, we have shown that 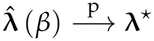 for a fixed *β*.

Pointwise convergence of 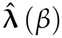 to **λ**^⋆^ is the first ingredient in establishing a stronger, uniform convergence. The latter establishes convergence in probability of the worst-case difference between 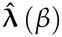 and **λ**^⋆^ for any *β ∈ ℬ*. To establish uniform convergence, in addition to pointwise convergence, we generally need to demonstrate that fluctuations of 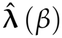 are not too severe across different values of *β*.

In the next result, we control these fluctuations by showing that 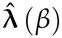 is Lipschitz continuous. The Lipschitz constant determines the magnitude of fluctuations as a function of the distance between two test points, and we demonstrate that this constant gets smaller as *n →* ∞. This implies that the surface formed by 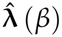 flattens as *n →* ∞. The strategy is to bound the norm of the gradient of 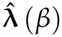 with respect to *β*, and demonstrate that this bound converges at a favorable rate.

###### Result C.2

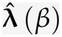 **is Lipschitz continuous**. 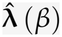 *is Lipschitz continuous with Lipschitz constant 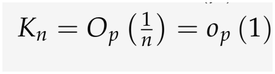. That is, for all *β*_1_, *β*_2_ ∈ *B*,*

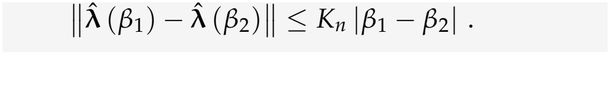

*Proof*. We prove in Lemma L.3 below that 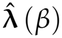 is a continuous function. Using a mean value inequality (*e*.*g*., Theorem 5.19 in [14]),

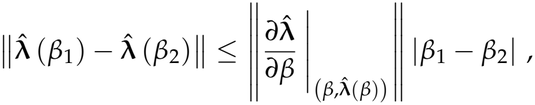

for some *β ∈ ℬ* between *β*_1_ and *β*_2_. To get a uniform bound for any *β*_1_, *β*_2_ *∈ ℬ*, we will control

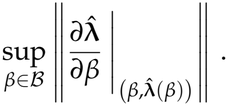

For clarity, we drop the conditioning of the full log-likelihood *l*(*·*) on the data (*i*.*e*., we write *l*(*β*, **λ**) for *l* (*β*, **λ** | **Y, G**, 𝔛) for the remainder of this proof). We first write the first-order condition that is satisfied by 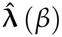,

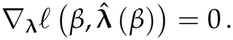

Implicitly differentiating this function with respect to *β*, we get that

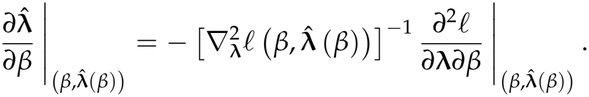

Our goal is now to derive a bound on the *l*^2^ norm of this derivative, and show that the bound is 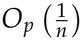 uniformly for *β ∈ ℬ*. That is, we want some *K*_*n*_ such that

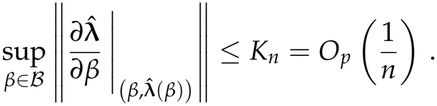

First, note that

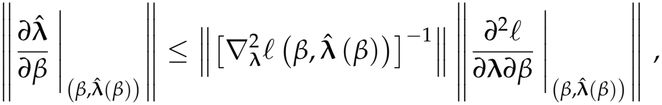

where *∥·∥* represents the *l*^2^ norm for vectors and the induced spectral norm for matrices, and the upper bound follows because the spectral norm is sub-multiplicative. The analytical forms of these derivatives are

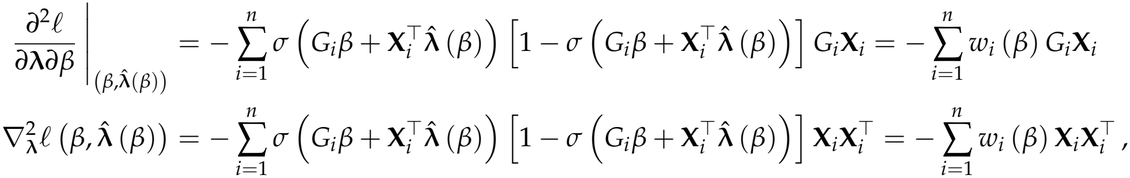

where 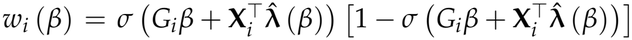 is a weight formed with the sigmoid function. Since the sigmoid function is bounded to (0, 1), note that 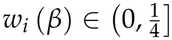.

We start by building a bound on the 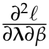 term. Since 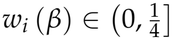,

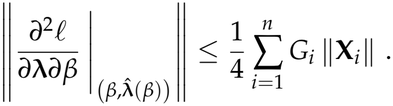

Taking the expectation of the bound, we have

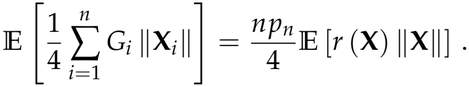

To show that this expectation is finite, note that 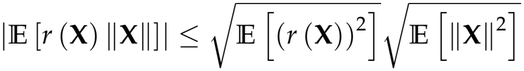 by the

Cauchy-Schwarz inequality. Since E [(*r* (**X**))^2^] is finite (Lemma L.1) and E [*∥***X***∥*^2^] was shown to be finite in Result C.1, we can conclude that E [*r* (**X**) *∥***X***∥*] = *M <* ∞, where *M* is some finite value that is uniform over *n*. Using Markov’s inequality,

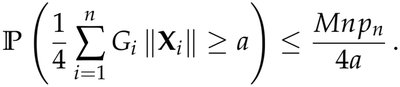

Given that *np*_*n*_ = *α* + *o* (1), this bound converges deterministically. Therefore,

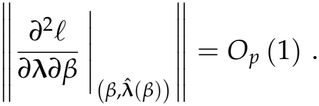

Since this bound does not depend on *β*, note that

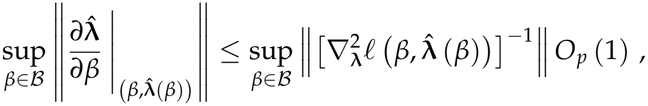

Thus, for the target uniform bound on the derivative of 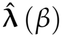, we must show that the Hessian term is bounded appropriately.

For the Hessian term, first we define the normalized Hessian as

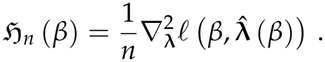

The spectral norm of the inverse of a matrix is the reciprocal of the smallest singular value of the matrix. Define *σ*_1_ (ℌ_*n*_ (*β*)) as the smallest singular value of ℌ_*n*_ (*β*) (and of −ℌ_*n*_ (*β*) because it has the same singular values). Then, 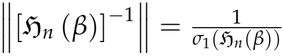. Note that

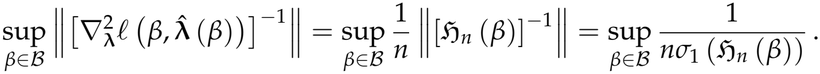

Therefore, showing that sup 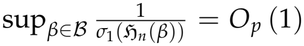 is sufficient to make the overall bound 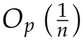, thus completing the proof.

To bound the singular value, we will start by bounding the normalized Hessian with respect to the Loewner order. To do so, we begin by identifying a lower bound for *w*_*i*_ (*β*) that is uniform across *β ∈ ℬ*. Note that we can bound 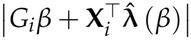 (the argument to the sigmoid function inside *w*_*i*_ (*β*)) from above with 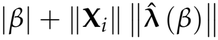 using the triangle inequality and the Cauchy-Schwarz inequality. Since *β ∈ ℬ* and 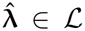, which are compact sets, we have some uniform, data-dependent bound

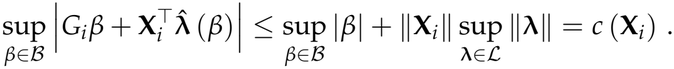

Since *σ* (*·*) [1 *− σ* (*·*)] is symmetric around zero and monotone decreasing over [0, ∞), we can bound 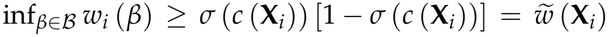. This gives us a lower bound with respect to the Loewner order for positive semidefinite matrices that applies simultaneously for any *β* ∈ ℬ,

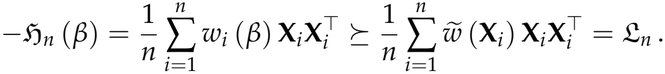

By Lemma L.5, *−h*_*n*_ (*β*) ≽ *L*_*n*_ implies that *σ*_1_ (*−h*_*n*_ (*β*)) = *σ*_1_ (*h*_*n*_ (*β*)) *≥ σ*_1_ (*L*_*n*_). Since this is true simultaneously for any *β ∈ ℬ*, we have the uniform bound

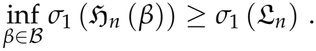

Finally, to show that this value is bounded away from zero, we will show that *L*_*n*_ converges in probability to a non-singular matrix using a weak law of large numbers (WLLN) result (Lemma L.4). Define the expectation as 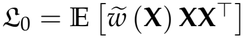. We first show that

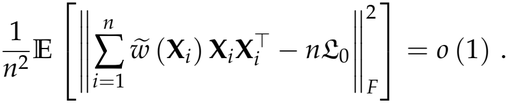

Using properties of the Frobenius norm and independence, this requirement is

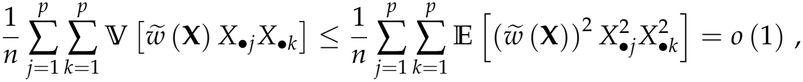

where *X*_*•j*_ and *X*_*•k*_ represent the *j*th and *k*th component of **X**. Note that because 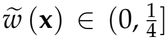, we can bound 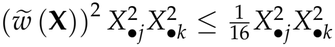. Since we assume finite fourth moments for **X**, we can further bound the expectation of this term with some finite value *M*, implying that

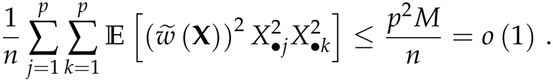

Therefore, applying Lemma L.4, 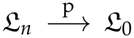 in Frobenius norm. The Frobenius norm is always an upper bound for the operator norm, which implies that 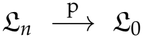 in operator norm, or *∥L*_*n*_ *− L*_0_*∥* = *o*_*p*_ (1). By Lemma L.6, we can bound the absolute difference in minimum singular values by the operator norm of the difference of the matrices. Therefore, *σ*_1_ (*L*_*n*_) = *σ*_1_ (*L*_0_) + *o*_*p*_ (1). Since this is a uniform lower bound for our singular value of interest,

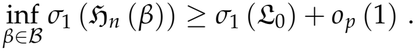

By assumption, E [**XX** ^**⊤**^] is non-singular, which means that **v** ^**⊤**^ E [**XX**^**⊤**^] **v** = E [(**v**^**⊤**^ **X)** ^2^] *>* 0 for any vector **v** ≠ **0**. This implies that, for any non-trivial vector **v**, ℙ ((**v**^**⊤**^ **X)** ^2^ *>* 0) *>* 0. For the same vector, since 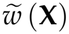 is strictly positive, note that

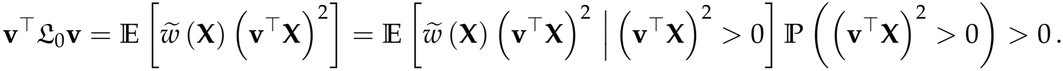

This implies that *L*_0_ is non-singular. Since *σ*_1_ (*L*_0_) *>* 0 for non-singular matrices, we have shown that the focal singular value is bounded away from zero. Thus,

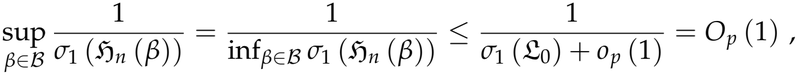

and the overall bound on the Lipschitz constant is 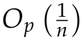.

With pointwise convergence and Lipschitz continuity, we have the conditions required to demonstrate uniform convergence of 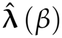 to **λ**^⋆^. The strategy is to demonstrate that 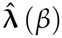 converges at some arbitrary point in *ℬ*, and that any fluctuations of 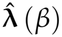 away from this point are bounded.

###### Result C.3

**Uniform Convergence of** 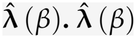 *converges uniformly in probability to* **λ**^⋆^ *over β ∈ ℬ. That is*,

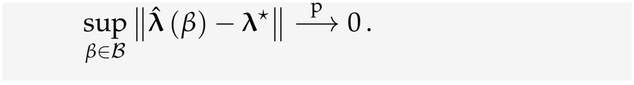

*Proof*. The goal is to place a uniform bound on 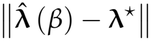. Using the triangle inequality, note that

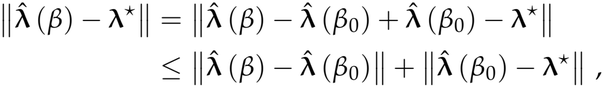

for some arbitrary point *β*_0_ *∈ ℬ*. Taking the supremum on both sides,

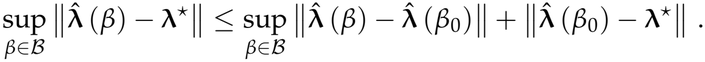

Let *ζ* be the diameter of *ℬ*, which is the largest possible distance between any two points in the set. Recall from Result C.2 that 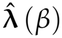 is Lipschitz continuous with Lipschitz constant 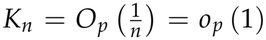. Then, it follows from the definition of Lipschitz continuity that

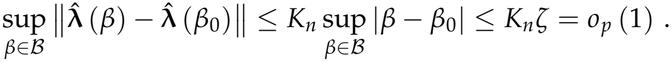

Therefore, the first term is *o*_*p*_ (1).

By pointwise convergence from Result C.1, we know that 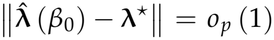. Therefore, the second term is also *o*_*p*_ (1).

The overall bound is therefore *o*_*p*_ (1), as required.

The uniform convergence of 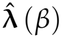 to **λ^⋆^** is the key result that allows us to use the APLL. We will next demonstrate a few results that rigorously demonstrate that differences between the PLL and APLL become asymptotically negligible for inference.

From a frequentist perspective, the likelihood ratio test (LRT) is one of the most common ways to perform a hypothesis test for the parameter. It uses the LRT statistic, which compares the likelihood at a point of interest to the likelihood at a point representing the null hypothesis. We demonstrate that the difference between these LRT statistics becomes asymptotically negligible, suggesting that frequentist inference should be consistent between the PLL and the APLL in large samples.

###### Result C.4

**Uniform convergence of likelihood ratios**. *Define the likelihood ratio test (LRT) statistic based on the full likelihood from* (2) *as*

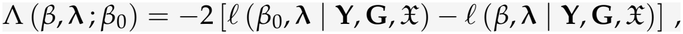

*where β*_0_ *∈ ℬ is an arbitrary point chosen for comparison, and generally represents the null hypothesis. We can then define* 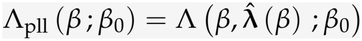 *as the LRT statistic using the profile log-likelihood, and* Λ_apll_ (*β*; *β*_0_) = Λ (*β*, **λ**^⋆^; *β*_0_) *as the LRT statistic using the APLL. Then*,

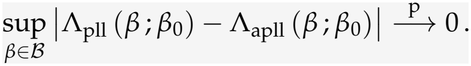

*Proof*. By the mean value theorem, followed by the Cauchy-Schwarz inequality, we can bound

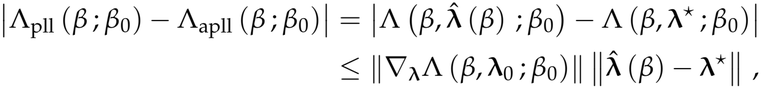

where **λ**_0_ *∈ ℒ* is some point between 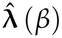 and **λ**^⋆^.

The gradient is *∇*_**λ**_Λ (*β*, **λ**_0_; *β*_0_) = 2𝔛^⊤^ [**σ** (**G***β*_0_ + 𝔛**λ**_0_) *−* **σ** (**G***β* + 𝔛**λ**_0_)], where **σ** (*·*) is the sigmoid function applied component-wise. Recall that we reorder the data so that *G*_*i*_ = 1 for *i* = 1, …, *r*. For *r < i ≤ n, G*_*i*_ = 0 and the two sigmoid terms cancel each other out. Therefore, using the triangle inequality, and noting that the difference of two sigmoid functions is bounded between (*−*1, 1), we can bound this derivative with

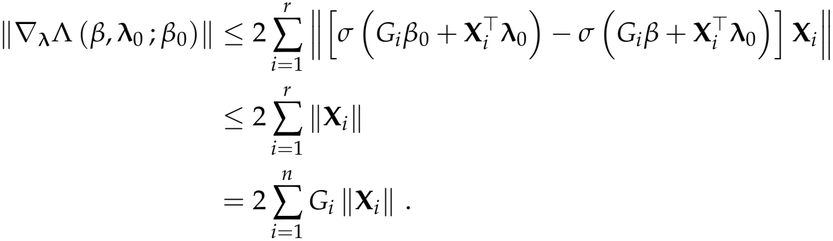

Note that 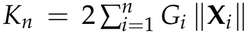 does not depend on *β* or **λ**_0_, and therefore is uniform over both *β ∈ ℬ* and **λ**_0_ *∈ ℒ*. In Result C.2, we showed that 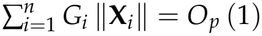.

Since the bound is uniform, we can take it out of the supremum,

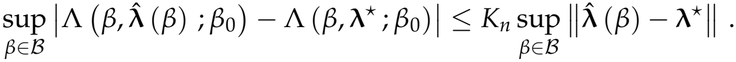

By Result C.3, 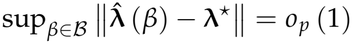. Therefore, the overall bound is

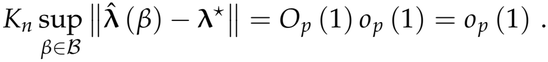

The asymptotic equivalence of the LRT statistics suggests that the shape of the PLL and the APLL becomes similar as *n →* ∞. Since the LRT statistic is based on the deviation from a null point, the two log-likelihood curves are expected to be similar in shape up to a constant that does not depend on *β*. We demonstrate this equivalence in the next result by rewriting the difference between the PLL and the APLL as a difference of two LRT statistics.

###### Result C.5

**Equivalence of likelihoods**. *The difference between the profile log-likelihood and the APLL becomes asymptotically negligible, up to an additive constant. That is*,

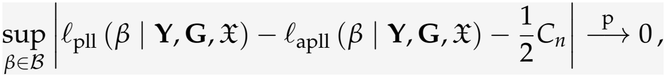

*where C*_*n*_ = *−*2[*l* _apll_ (*β*_0_ | **Y, G**, 𝔛) *− l*_pll_ (*β*_0_ | **Y, G**, 𝔛)] *does not depend on β*.

*Proof*. We drop the conditioning of the likelihood function on the data to improve clarity (*i.e*., *l* (*β*, **λ**) = *l* (*β*, **λ** | **Y, G**, 𝔛), *l*_pll_ (*β*) = *l*_pll_ (*β* | **Y, G**, 𝔛), and *l*_apll_ (*β*) = *l*_pll_ (*β* | **Y, G**, 𝔛) for this result). First, we write the difference in log-likelihoods as

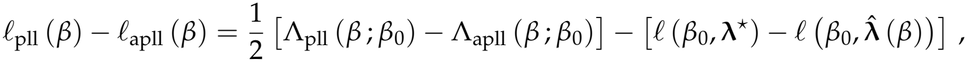

where *β*_0_ *∈ ℬ* is some arbitrary point used to construct the LRT statistics. We can take the second term from this expression and write it in terms of a constant independent of *β, C*_*n*_ = *−*2[*l* _apll_ (*β*_0_) *− l*_pll_ (*β*_0_)], as

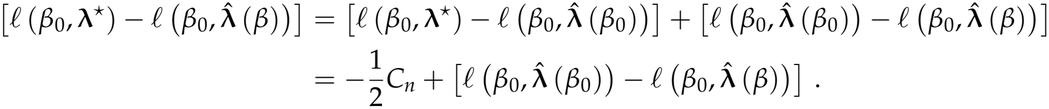

Substituting this into the difference in log-likelihoods, rearranging, and then applying the triangle inequality, we have

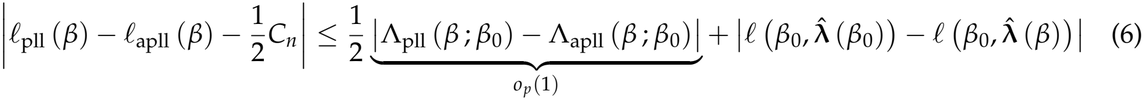

By Result C.4, the first term of the bound is *o*_*p*_ (1). Therefore, to show that the overall bound is *o*_*p*_ (1), we need to show that the last term, 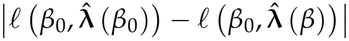, is *o*_*p*_ (1). By application of Taylor’s theorem, followed by the Cauchy-Schwarz inequality, note that

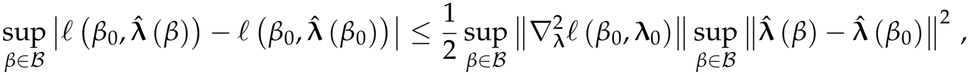

for some point **λ**_0_ *∈ ℒ* between 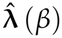 and 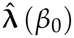. The linear term in the expansion disappears because (*β*_0_, 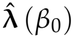)) is the maximizer. ∥ *·*∥ is the *l*^2^ norm for vectors and the induced spectral norm for matrices, and the upper bound follows because the spectral norm is sub-multiplicative. In Result C.2, we have shown that 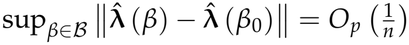.

We will use an approach similar to that in Result C.2 to bound the unnormalized Hessian term. First, note that

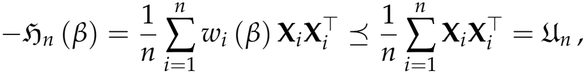

where the upper bound is with respect to the Loewner order for positive semidefinite matrices. The upper bound applies because 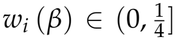 is bounded above by 1 simultaneously for any *β ∈ ℬ*. By Lemma L.5, *−ℌ*_*n*_ (*β*) *≼ U*_*n*_ implies that *σ*_*n*_ (*−ℌ*_*n*_) = *σ*_*n*_ (*ℌ*_*n*_ (*β*)) *≤ σ*_*n*_ (*U*_*n*_). Since this is true simultaneously for any *β ∈ ℬ*, we have the uniform bound

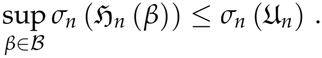

Since *U*_*n*_ is only a slight modification of *L*_*n*_ in Result C.2, it also satisfies the conditions for the weak law of large numbers (WLLN) in Lemma L.4, and therefore 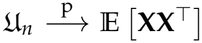 in Frobenius norm. By its properties, the Frobenius norm is always an upper bound for the operator norm, which implies that 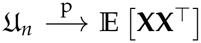 in operator norm, or ∥*U*_*n*_ *–* E[**XX**^**⊤**^] ∥= *o*_*p*_ (1). By Lemma L.6, we can bound the absolute difference in the maximum singular values by the operator norm of the difference of the matrices. Therefore, *σ*_*n*_ (*U*_*n*_) = *σ*_*n*_ (E [**XX**^⊤^]) + *o*_*p*_ (1). Since this is a uniform upper bound for our singular value of interest,

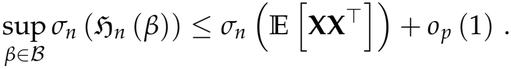

The operator norm for a positive semidefinite (PSD) matrix is its largest singular value. Therefore,

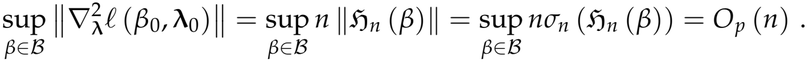

Taken together, the bound over 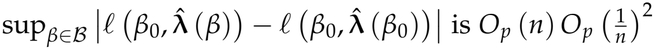 uniformly over *β ∈ ℬ*. This is 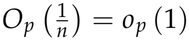, as required.

From a Bayesian perspective, inference is performed with a posterior distribution. To show that inference under the PLL and APLL are asymptotically similar, we will show that the distance between the posterior distributions induced by the two log-likelihoods is asymptotically negligible. Specifically, we measure the distance in total variation, and show that it converges in probability to zero. The strategy here is to bound the ratio of the posterior distributions.

###### Result C.6

**Convergence of posterior distributions in total variation**. *Suppose we place a prior on β with density f*_*β*_ (*·*). *The prior density is defined over ℬ, and we assume that f*_*β*_ (*·*) *is bounded. Bayesian inference using the profile log-likelihood will induce a posterior*

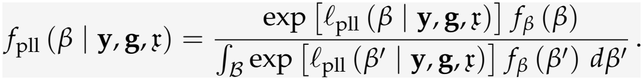

*Similarly, using the APLL will induce a posterior*

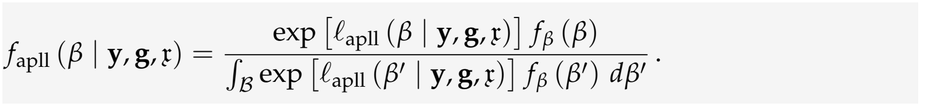

*These posterior distributions converge in total variation. That is*,

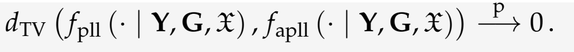

*Proof*. For clarity, we drop the conditioning of the likelihood functions and the posterior distributions on the data. First, we consider the difference in profile log-likelihoods,

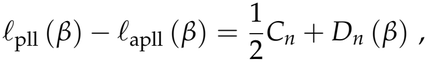

where *C*_*n*_ is a term that does not depend on *β* and *D*_*n*_ (*β*) = *o*_*p*_ (1) is the remainder term that we showed vanishes uniformly over *β ∈ ℬ* in Result C.5. Recall from Result C.5 that the remainder term (6) is a difference in LRT statistics and an additional difference in log-likelihoods. We have shown in Result C.4 that the first difference in LRT statistics term can be bounded with an *o*_*p*_ (1) constant that does not depend on *β*. Similarly, we show in Result C.5 that the second term can be bounded with an *o*_*p*_ (1) constant that also does not depend on *β*. Therefore, we can bound the entire remainder term *D*_*n*_ (*β*) with a constant *M*_*n*_ = *o*_*p*_ (1) that does not depend on *β*. That is, for any *n*, there exists an *M*_*n*_ *>* 0 such that |*D*_*n*_ (*β*)| *≤ M*_*n*_ ⇒ *−M*_*n*_ *≤ D*_*n*_ (*β*) *≤ M*_*n*_, which implies both that exp (*−M*_*n*_) *≤* exp (*−D*_*n*_ (*β*)) *≤* exp (*M*_*n*_) and exp (*−M*_*n*_) *≤* exp (*D*_*n*_ (*β*)) *≤* exp (*M*_*n*_).

We will use this bound on the remainder to show that the ratio of the posterior distributions is bounded. First, we consider the ratio of unnormalized likelihoods,

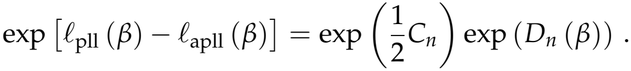

Next, we consider one of the normalizing integrals,

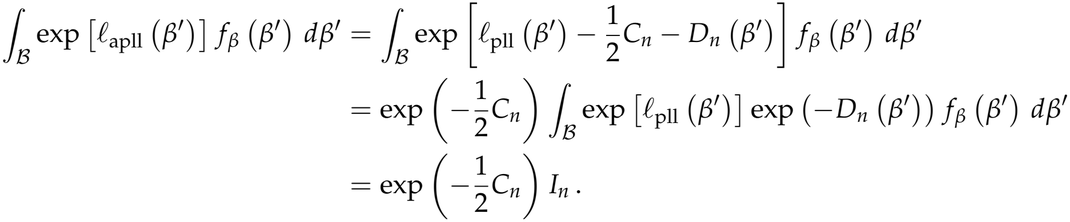

Here, *C*_*n*_ can be removed from the integral because it does not depend on *β*^*′*^. We will define the resulting integral as *I*_*n*_, and the other normalizing integral as

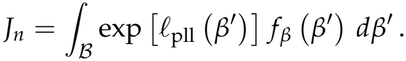

Now, we will analyze the ratio of the posterior densities. For the ratio to be well-defined, *f*_apll_ (*β*) *>*0. The posterior distribution, *f*_apll_, is proportional to the exponentiated APLL times the prior. Since the exponentiated APLL is non-zero over the parameter space, *f*_apll_ has zero density only where the prior places zero density on *β*. Let the set where the prior is zero be *A* = {*β ∈ ℬ* : *f*_*β*_ (*β*) = 0}, and note that the ratio is well-defined over *ℬ* ^*′*^ = *ℬ \ A*. We get

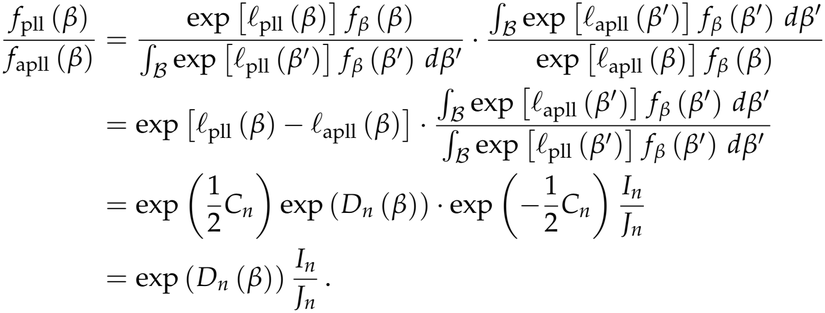

Intuitively, the constant factor *C*_*n*_ that acts as an offset between the two log-likelihood functions is canceled out. The ratio is well-defined because *J*_*n*_ *>* 0, since *f*_*β*_ integrates to one over *ℬ*, and therefore cannot be zero almost everywhere. In addition, the exponentiated terms in the integrand are nonnegative for all *β*^*′*^ *∈ ℬ*. Using our bound on the remainder term, we can conclude that

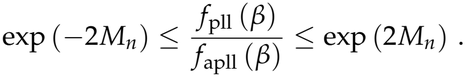

This is because exp (*D*_*n*_ (*β*)) and the integrand of *I*_*n*_ can individually be bound with exp (*M*_*n*_). Furthermore, since exp (*M*_*n*_) does not depend on *β*^*′*^, it can be taken out of the integral. Since exp (*−*2*M*_*n*_) and exp (2*M*_*n*_) are both 1 + *o*_*p*_ (1) bounds,

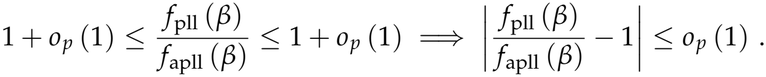

Since the bound does not depend on *β*, we can conclude that

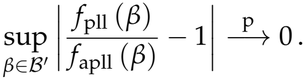

Finally, note that we can write the distance in total variation as

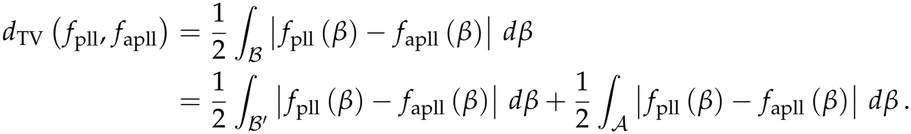

Both *f*_pll_ (*β*) and *f*_apll_ (*β*) have no density over *A*, and therefore 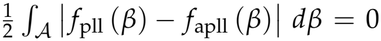. Thus, the distance in total variation is

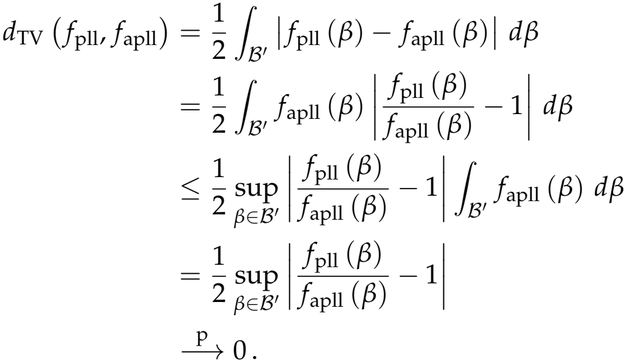

We can bound the integral from above because the integrand with the supremum bounds the focal integrand over *ℬ*^*′*^. The supremum does not depend on *β* and can be taken out of the integral. Finally, by definition, the integral of the posterior density integrates to one over the parameter space where it has non-zero density. Since the total variation distance is nonnegative and we have an upper bound converging to zero, 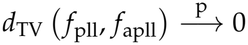.

### D Sampling distribution of case carriers

Under our generative model, the amount of information about *β*^*⋆*^ remains finite. As such, we do not expect 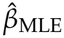 to be 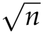-consistent, as would occur for the MLE under standard conditions where the information diverges. Instead, we focus on the number of case carriers, *A*_*n*_, to perform hypothesis testing for *β*^⋆^. We do not use the marginal distribution of *A*_*n*_, since not all aspects of the genotypes **G** and the covariates 𝔛 are relevant to *β*^*⋆*^. We show below that the number of carriers *R*_*n*_ and the covariate contributions **η** (both functions of **G** and 𝔛) are jointly ancillary to *β*. Our main result (Result D.1 below) is that the conditional distribution of *A*_*n*_ given this ancillary statistic follows a Poisson binomial distribution.

Since our simulation is under the generative model, a different value of *R*_*n*_ is realized per draw. Therefore, we use the p-value to demonstrate the convergence across simulated draws. Because *A*_*n*_ is discrete, the p-value will not have a uniform distribution, which is required to build a quantile-quantile plot. We therefore use a randomized p-value for visualization purposes, which will have a uniform distribution under the assumed distribution [15]. Under simulation, we indeed observe that the conditional distribution matches our expectation for various values of *β*^*⋆*^ (Figure D.1). This calibration for very rare variants (the simulation used E [*R*_*n*_] = *α* = 10) also suggests that p-values derived from the Poisson binomial will work better than those reported using the score test, which we demonstrate in Appendix E.8.

**Figure D.1.**
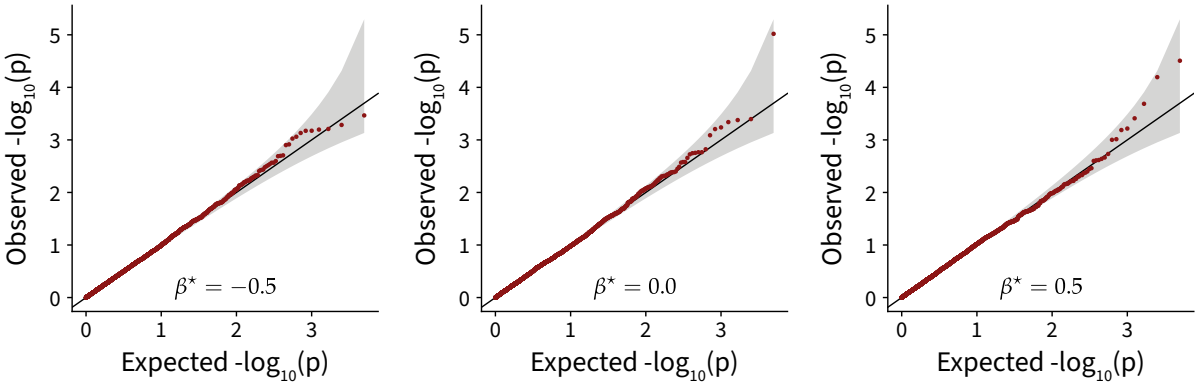
Quantile-quantile plots of p-values for values of *β*^*⋆*^ *∈ {−* 0.5, 0.0, 0.5}. Each plot is based on 5,000 realizations from the generative model. The observed conditional distribution of *A*_*n*_ given *R*_*n*_ = *r*_*n*_ and **η**_1:*r*_ matches theoretical expectations based on the Poisson binomial.

#### D.1 Key results

A statistic is ancillary for a parameter if its distribution does not depend on the parameter. The number of carriers, *R*_*n*_, is a function of the genotypes, **G**. The covariate contributions, **η**, are a function of the covariates, 𝔛, and the nuisance parameter, **λ^⋆^**. By construction, the joint distribution *f*_**G**,𝔛_ does not depend on *β*^⋆^, and thus the joint distribution of *R*_*n*_ and **η** does not depend on *β*^**⋆**^. Therefore, the statistic (*R*_*n*_, **η**) is an ancillary statistic for *β*^**⋆**^. Following standard practice in frequentist statistics, we derive the conditional distribution of *A*_*n*_ given (*R*_*n*_, **η**), which can be used for inference of *β*^⋆^.

##### Result D.1

**Distribution of** *A*_*n*_ **conditional on covariate contributions**. *The distribution of A*_*n*_ *given R*_*n*_ = *r*_*n*_ *and* 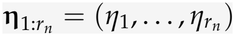

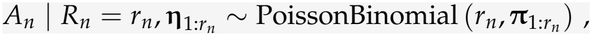

*where* 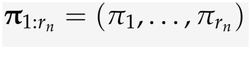 *and π*_*i*_ = *σ* (*β*^**⋆**^ + *η*_*i*_) *for i* = 1, …, *r*_*n*_.

*Proof*. Recall that, within the triangular array, 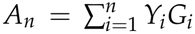. Since there are *R*_*n*_ carriers with *G* = 1, we can write 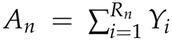 using our convention that the first *R*_*n*_ individuals are the carriers.

Recall that

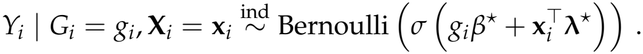

Therefore, *A*_*n*_ given the genotypes **G** = **g** and covariates 𝔛 = 𝔵 is a sum of *r*_*n*_ independent Bernoulli random variables with probabilities 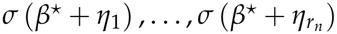, where 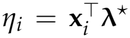 for *i* = 1, …, *r*_*n*_. This follows, by definition, a Poisson binomial distribution,

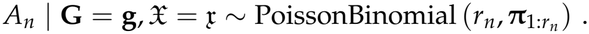

Note that this distribution only depends on *R*_*n*_ = *r*_*n*_ and 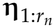. Let 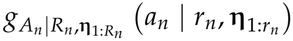 represent this Poisson binomial probability mass function. The probability mass function for the conditioning event of interest is therefore

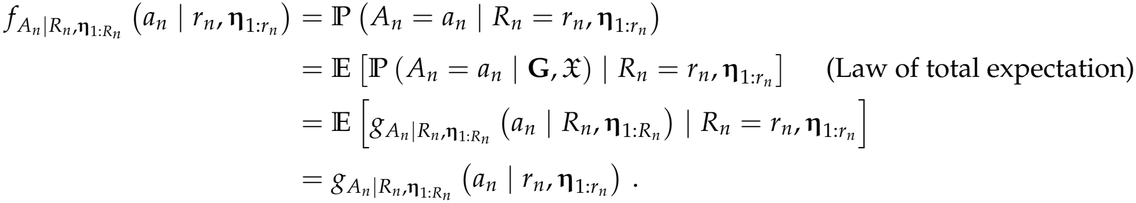

Therefore, the conditional distribution of interest is

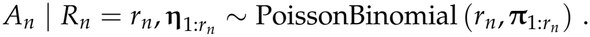

As we discuss in Appendix E, the log-likelihood based on the conditional distribution from Result D.1 is equivalent to the APLL. This suggests that inference under the APLL, which was derived under the rare-variant limit of the logistic regression model and is targeting the PLL, is equivalent to inference performed assuming that the covariate contributions are known. The core insight is that, in the rare-variant limit, the information about **λ**^*⋆*^ grows much faster than the information about *β* ^*⋆*^, and thus the covariate contributions are determined with high precision.

### E Asymptotic profile log-likelihood from summary statistics

Given Results C.5, C.4, and C.6, we propose that the APLL (5) is a good candidate log-likelihood function to model the genetic effect under the rare variant regime of burden tests in human populations. The functional form of the APLL is

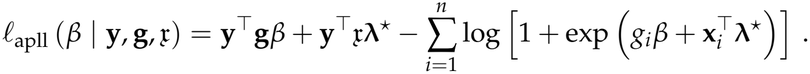

Note that, for the inference of *β*^**⋆**^, we only require terms that depend on *β*. Therefore, rewriting up to an additive constant, we have

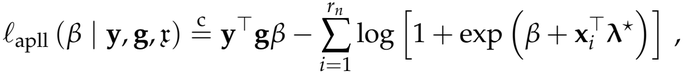

where 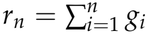 is the realized value of *R*_*n*_. We only need the first *r*_*n*_ terms in the sum because these are the only individuals with *g*_*i*_ = 1. Thus, to reconstruct this log-likelihood, we need the following summary statistics from burden tests:

- *A*_*n*_ = **Y**^⊤^**G** (the number of cases that carry the rare variant),
- *R*_*n*_ = **1**^⊤^**G** (the number of individuals that carry the rare variant), and
- 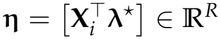 (the covariate contributions of the individuals that carry the rare variant). Given these, we can write the summary-statistics-based APLL (SS-APLL) as

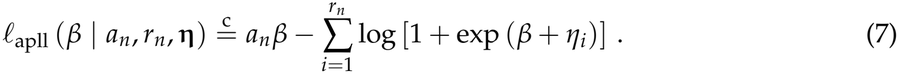

#### E.1 The SS-APLL is equivalent to the conditional log-likelihood from the Poisson binomial

One interesting property is that the log-likelihood of the conditional distribution in Result D.1 is equivalent to the SS-APLL. To see this, note that the probability mass function for the Poisson binomial indexed by the parameter *β* is

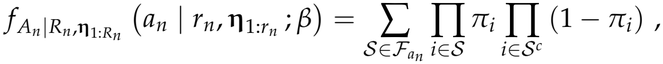

where 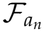 is the set of all possible subsets of *{*1, …, *r*_*n*_*}* that have size *a*_*n*_. The intuition is that 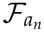 represents one possible configuration of successes and *S*^*c*^ is the complement of *S*, representing the set of failures. Rewriting by factoring out (1 *− π*_*i*_), we get

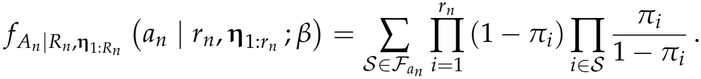

Recall that *π*_*i*_ = *σ* (*β* + *η*_*i*_), and by properties of the sigmoid function,

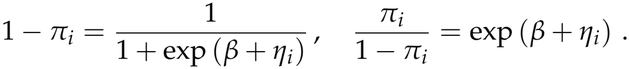

Therefore, rewriting the probability mass function further,

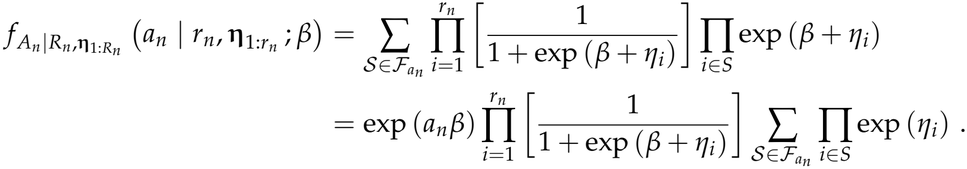

The log-likelihood of the conditional distribution is therefore

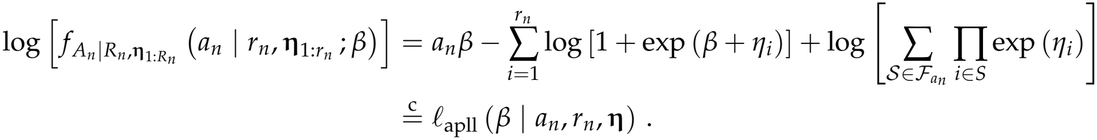

#### E.2 General frameworks for estimating the SS-APLL from summary statistics

To estimate the SS-APLL (7) from summary statistics, we need *A*_*n*_, *R*_*n*_, and **η**. While *A*_*n*_ and *R*_*n*_ are readily available or can be derived from summary statistics, no method outputs the covariate contributions. This is because it is individual-level data and defeats the purpose of summarizing the associations at the gene level.

One option is to use approximations of (7) that do not rely on individual-level information. For example, suppose that 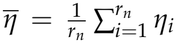 is the mean of the carrier covariate contributions and 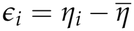 for *i* = 1, …, *r*_*n*_ are deviations from this mean. The zeroth-order Taylor approximation centered at 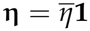 is

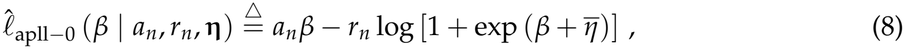

while a second-order Taylor approximation centered at 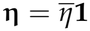 is

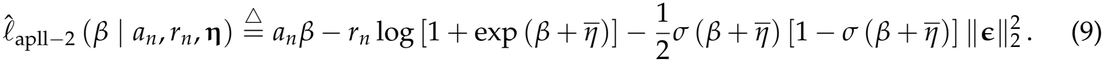

Both approximations only require two additional gene-level parameters (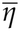 and 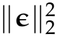) that could be reported by burden test software in the future, or can be derived approximately from current software implementations.

We can potentially do even better by modeling the distribution of *η*_*i*_ across the population. Specifically, we can use empirical Bayes to learn something about the distribution of *η*_*i*_ by pooling information across genes. Suppose we assume that

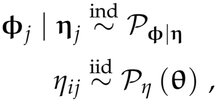

where **φ**_*j*_ are the summary statistics reported for the *j*th gene, and *η*_*ij*_ is the covariate contribution for the *j*th gene and the *i*th individual. We can use an empirical Bayes procedure to learn a distribution 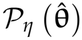. Let **φ** represent the summary statistics reported by a burden test method for the focal gene. Then, we can get a posterior density *f*_**η**|**φ**_ ( ·; 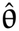 using Bayes’ rule. By generating samples 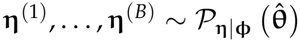 from this distribution, we can approximate the expected profile log-likelihood for the gene as

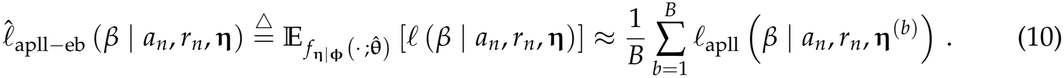

Since it is the nonnegative weighted sum of concave functions, this empirical Bayes approximation to (7) has the attractive property of being concave like the zeroth-order approximation (8) while also modeling the variation in *η*_*i*_ like the second-order approximation (9).

#### E.3 Retrieving summary statistics for the SS-APLL from regenie output

`regenie` is a popular tool for performing burden tests in large biobanks. This tool uses a score test to assign a p-value to the burden effect, and derives an effect size and standard error based on this test. For a given gene, the effect size and standard error reported by `regenie` are approximately

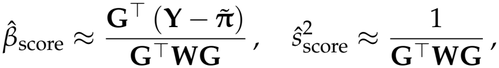

where 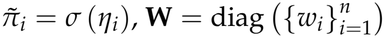, and *w*_*i*_ *= σ (η*_*i*_*) [1 − σ (η*_*i*_)]. These are approximations because `regenie` fits 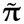 using a null model and the genotypes are corrected for covariates. However, in practice, these approximations hold well. These summary statistics give us information about the score, *S*, and Fisher information, *V*, of the APLL at *β* = 0. To see this, note that the derivatives of (7) are

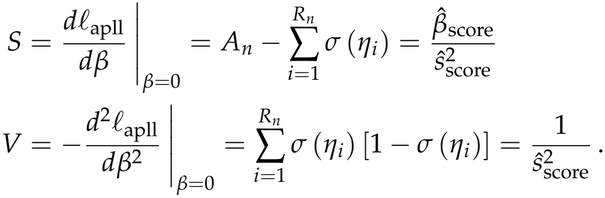

Obtaining *R*_*n*_ is easy because the summary statistics report the frequency of `ALLELE1`, which is 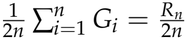 under the assumption that every carrier is heterozygous (*i*.*e*., *G*_*i*_ *≠* 2). The sample size *n* is also reported, which we can use to retrieve *R*_*n*_ for each gene.

Our recommended setting is to run `regenie` with `--firth` disabled and with the `--af-cc` flag enabled. This generates columns `A1FREQ_CASES` and `N_CASES`, which correspond to 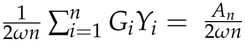 and *ωn* respectively. Thus, these two columns allow us to retrieve *A*_*n*_. If these columns are not available, we use the mean covariate contribution estimation procedure described below to estimate *A*_*n*_.

For the zeroth-order approximation (8), we require an estimate of 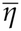, which is the mean of the carrier covariate contributions 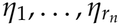 for the focal gene. As a function of *A*_*n*_, we estimate the mean covariate contribution as

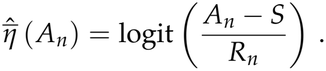

If *A*_*n*_ was derived from the columns provided by `regenie`, we use 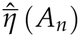 as the mean covariate contribution for each gene.

If *A*_*n*_ is not available because `regenie` did not generate `A1FREQ_CASES` and `N_CASES`, we use an approximation of the Fisher information to estimate *A*_*n*_. The approximation is

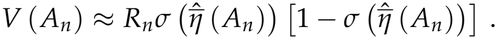

We enumerate all possible values of *V* (*A*_*n*_) for *A*_*n*_ *∈ {*0, …, *R*_*n*_*}*, and estimate *A*_*n*_ as the value that minimizes the difference between *V* (*A*_*n*_) and the reported Fisher information based on the standard error. The Fisher information first increases and then decreases in *A*_*n*_, so it does not identify *A*_*n*_ on its own. We resolve the ambiguity by choosing the side of the peak that minimizes 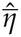 (which is based on assuming low trait prevalence).

Our estimation procedure for *A*_*n*_ tends to track well with the true value of *A*_*n*_, with a majority of genes being assigned close to their true value (Figure E.1). The procedure slightly underestimates *A*_*n*_, and this underestimation increases with higher prevalence.

**Figure E.1.**
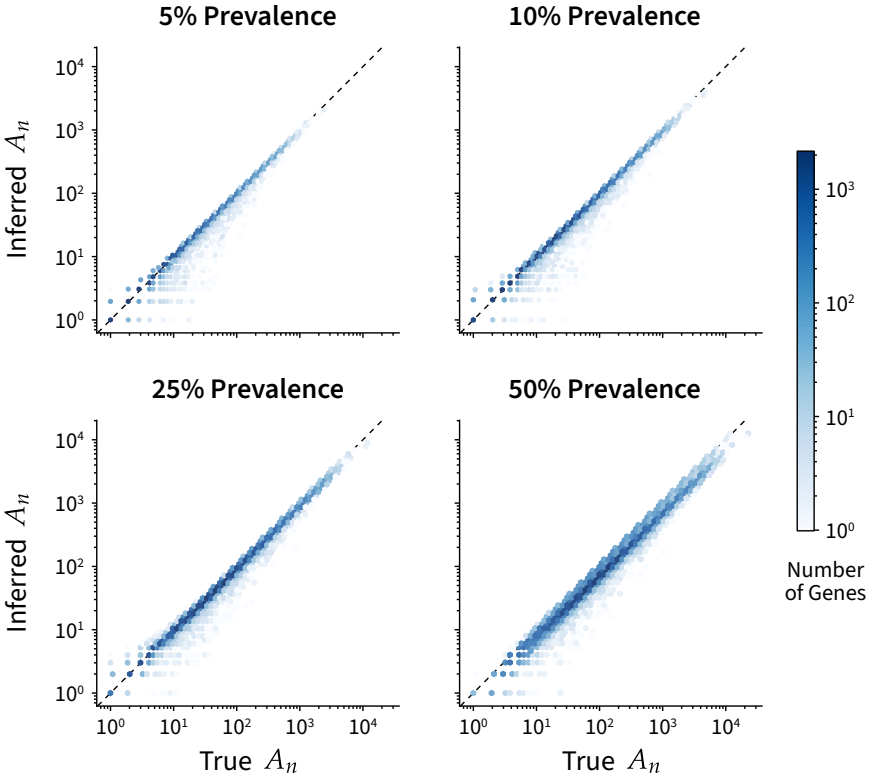
We compared the true versus estimated values of *A*_*n*_ across simulations at different prevalences. We use the “mostly-null” simulations described in our Methods section.

Thus, our gene-level summary statistics are **φ** = *{S, V, A*_*n*_, *R*_*n*_*}*. To estimate the empirical Bayes (EB) APLL, we need to be able to sample from the posterior distribution **η** *∼ f*_**η**|**φ**_ (*·*). By Bayes’ rule,

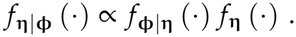

Since *S* and *V* are almost surely constant given **η**, the density *f*_**φ**|**η**_ acts as an indicator function of whether **φ** is consistent with **η**. Thus, sampling from the posterior requires sampling from the prior with constraints. We fit the prior distribution, *f*_**η**_, using a simple method-of-moments estimator (Appendix E.5), and sample from the posterior distribution, *f*_**η**|**φ**_, using constrained Hamiltonian Monte Carlo (HMC) (Appendix E.6). A more flexible prior distribution can be fit using stochastic approximation expectation maximization (SAEM), described in Appendix E.7.

#### E.4 Handling Firth-corrected summary statistics in regenie output

One challenge with `regenie` is that `regenie` recommends the `--firth` flag by default. If the Firth option is enabled, genes with nominal significance based on a score test are subjected to further optimization with respect to Firth’s penalized log-likelihood. In these cases, `regenie` reports the maximizer of the penalized likelihood, 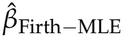, as the effect size, and reports the standard error from the unpenalized likelihood at 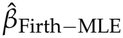 instead of reporting the standard error from the score test. Both of these are incompatible with our setup, and thus we need to “revert” these Firth-corrected summary statistics to approximate outputs we would get from a score test.

To identify which genes were Firth-corrected, we use the `CHISQ` column, which corresponds to the chi-squared statistic based on the Wald statistic for uncorrected genes and the chi-squared statistic based on the penalized likelihood ratio test for Firth-corrected genes. Thus, we can use the discrepancies between the chi-squared statistic, the effect size, and the standard error to identify genes that were Firth-corrected.

To convert the Firth-corrected estimates for the identified genes back to score test estimates, we would need information about the score and Fisher information evaluated at *β* = 0, as described in Appendix E.3. It turns out that both quantities can be approximated if we have a good estimate of 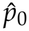, the probability of having the disease under the null of no genetic effect, averaging over covariate effects:

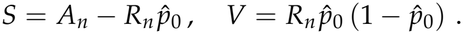

These quantities can then be used to estimate 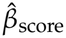 and *ŝ*_score_, which we need as input for our method. In addition to needing to estimate 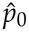, we may not have *A*_*n*_ from the summary statistics. Below, we describe two scenarios when reverting Firth correction: (1) we have *A*_*n*_ from the summary statistics, or (2) we need to estimate *A*_*n*_ from the summary statistics.

**Case 1:** When *A*_*n*_ is known, we first compute 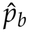, the fitted case probability for LoF carriers under the penalized likelihood, and then use it to estimate 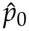. Specifically, we use a pseudocount approximation, which is exact for a simple 2 *×* 2 contingency table [16]. In this simple model, the Firth effect size estimate is formed by adding a pseudocount of 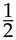 to *A*_*n*_ and 1 to *R*_*n*_ [17]. Therefore, 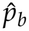, the fitted case probability for LoF carriers under the penalized likelihood is given by

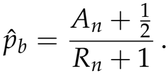

Meanwhile, under the logistic regression model,

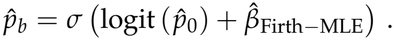

We can invert this relation to obtain an estimate for the null probability as

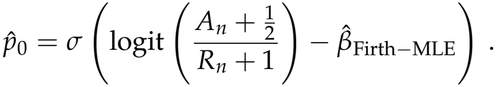

**Case 2:** The method of estimating *A*_*n*_ that we described in Appendix E.3 depends on having standard errors from the score test. Since these are not available for Firth-corrected genes, we take a separate approach here to estimate *A*_*n*_. We first estimate it using the reported standard error, which is based on the Fisher information of the unpenalized log-likelihood evaluated at 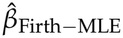,

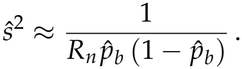

Using this relation, two valid estimates for the effect probability are

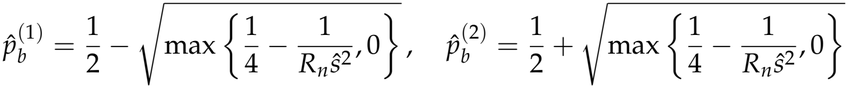

where we clip the discriminant so that the square root is always defined. We use this initial estimate of the effect probability to get two valid estimates of *A*_*n*_,

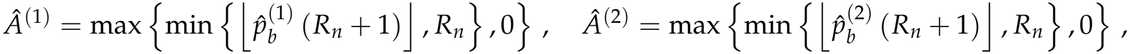

where we clip the natural estimate between 0 and *R*_*n*_. We default to using the smaller of *Â*^(1)^ and *Â*^(2)^ for *A*_*n*_, unless the sign implied by the score does not match the sign of the reported 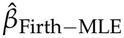, in which case we use the larger value. From here, we use the same pseudocount approximation as for Case 1.

Overall, our procedure for reverting Firth-corrected estimates to score-test estimates performs well when *A*_*n*_ is known and reasonably well when *A*_*n*_ is unknown, which arguably represents the most challenging scenario (Figure E.2).

**Figure E.2.**
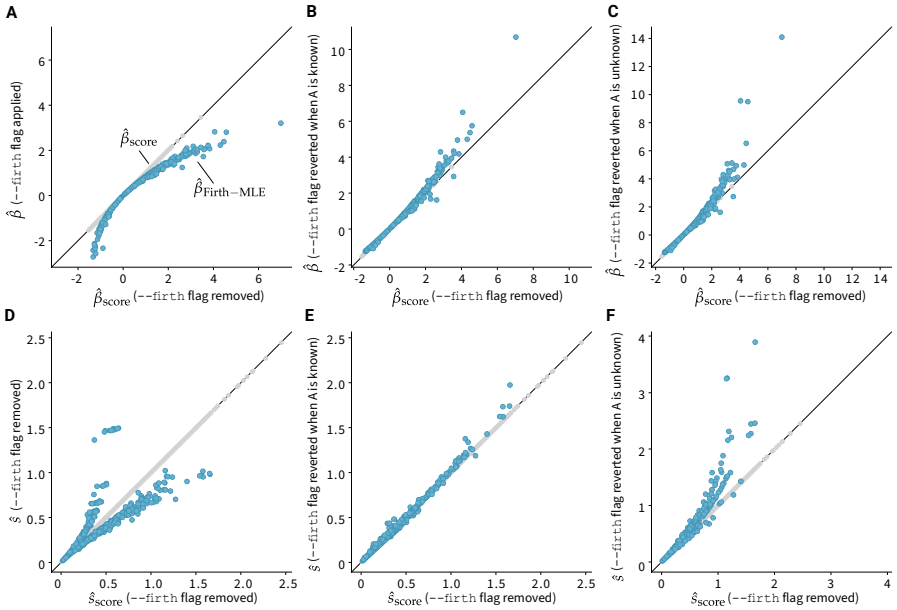
Reverting Firth-corrected AoU type 2 diabetes summary statistics to their uncorrected counterparts. The first column compares the effect size and standard error estimates from the two sets of summary statistics. The second column shows the results of reversion when *A*_*n*_ is known, and the third column shows the results when *A*_*n*_ is unknown.

#### E.2 Estimating the prevalence and variance of covariate contributions

The first step to generate the EB APLLs is to estimate the distribution of carrier covariate contributions **η**. In our EB model, we assume that the distribution of the carrier covariate contributions is

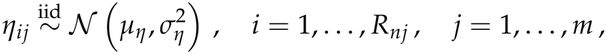

where *i* indexes the *R*_*nj*_ carriers for the *j*th gene.

Our approach is to develop a method-of-moments (MoM) estimator for *µ*_*η*_ and 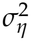. The score *S* for a gene carries information about the carrier covariate contributions of that gene. Specifically, note that *S* = *g* (**η**; *A*_*n*_, *R*_*n*_), where the function *g* (**η**; *a*_*n*_, *r*_*n*_) is

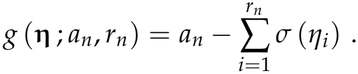

We can therefore use the score to estimate both the mean and variance of the distribution of carrier covariate contributions. The gradient of *g* with respect to **η** is

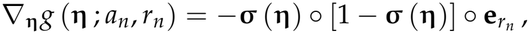

where **σ** (*·*) is the sigmoid function applied component-wise, *∘* represents component-wise multiplication, and 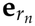 is an *n*-dimensional vector such that 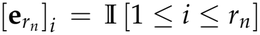. Using the delta method, expanding around E [**η**] = *σ* (*µ*_*η*_) **1**,

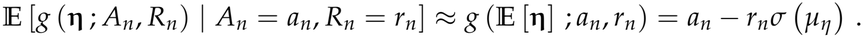

With the same expansion, the variance is

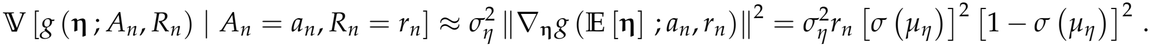

We define *ω* = *σ(µ*_*η*_) as the sample prevalence, and define *W*_*j*_ = (*A*_*nj*_ *− S*_*j*_) /*R*_*nj*_. Note that

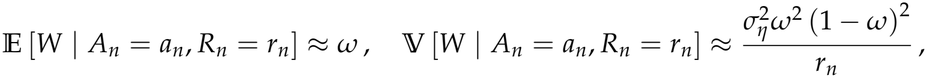

and therefore MoM estimators for *ω* and 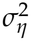 are

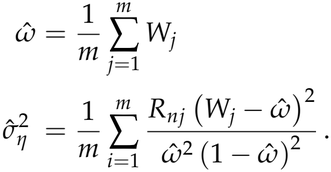

We then use 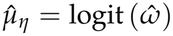.

This MoM estimation procedure learns the first two moments of the distribution of the carrier covariate contributions. We assume a normal distribution and use it throughout this manuscript. As an example, we simulated 2000 genes with *α* = 25 and *n* = 10000 at a prevalence of 10% under our generative model, and then used the MoM estimators to fit a normal distribution to the distribution of case carrier covariate contributions (Figure E.3). We show the distribution of 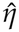, which are the estimates of the covariate contributions 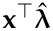, in carriers. It is possible to fit a more flexible distribution, which is discussed in Section E.7.

**Figure E.3.**
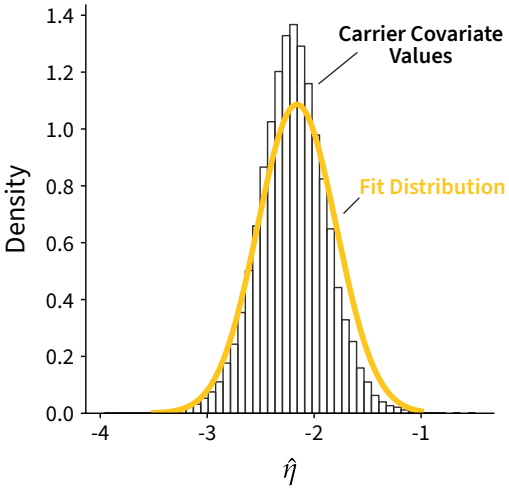
The distribution of the estimated 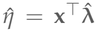 in carriers under simulation, with *α* = 25, *n* = 10000, and a prevalence of 10%. The fit distribution based on the MoM procedure is shown in yellow.

#### E.6 Sampling from the posterior distribution

For any arbitrary prior 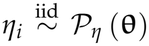 with density function *f*_*η*_ (*·* | **θ**), conditioning on *S* = *s* and *V* = *v* involves sampling from a manifold defined by the constraints

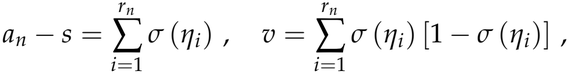

which are non-linear constraints in *η*_*i*_, making the conditioning analytically intractable. Instead, we used constrained HMC to sample from the conditional distribution (*e*.*g*., Chapter 7 of [18]). The intuition behind constrained HMC is that the position is restricted to lie on the manifold, and the momentum is restricted to be tangent to the manifold. With the proper corrections to a standard HMC integrator and the potential function, this allows for sampling from the conditional distribution.

We implemented our own constrained HMC sampler in JAX. We use burn-in samples to tune the step size for HMC using dual averaging (Section 3.2.1 of [19]), as is used in the No-U-Turn Sampler (NUTS), to choose the step size adaptively. Instead of tuning the number of steps taken, as would be done automatically by NUTS when a U-turn is detected, we sampled a random number of steps to take at each iteration of HMC.

To demonstrate that conditioning on the summary statistics and using the posterior estimates of **η** provides good estimates of the carrier covariate contributions, we used a simulation with 2000 genes, *α* = 25, *n* = 10000, and a prevalence of 10% (Figure E.4). We randomly sampled 300 genes, and used our constrained HMC sampler to generate posterior estimates of the carrier covariate contributions, **η**. We also generated estimates from the fit prior distribution for comparison (Figure E.3). To compare prior or posterior draws against the true covariate contributions, we used the concordance correlation coefficient (CCC) [20], which is close to one when the estimates are concordant (one-to-one). Unlike a correlation coefficient, the CCC is sensitive to both the mean and the scale. We observed that while draws from the prior generate a wide distribution of CCC, conditioning on the summary statistics and using the posterior mean estimate for **η** drastically increases the CCC with the true covariate contributions (Figure E.4).

**Figure E.4.**
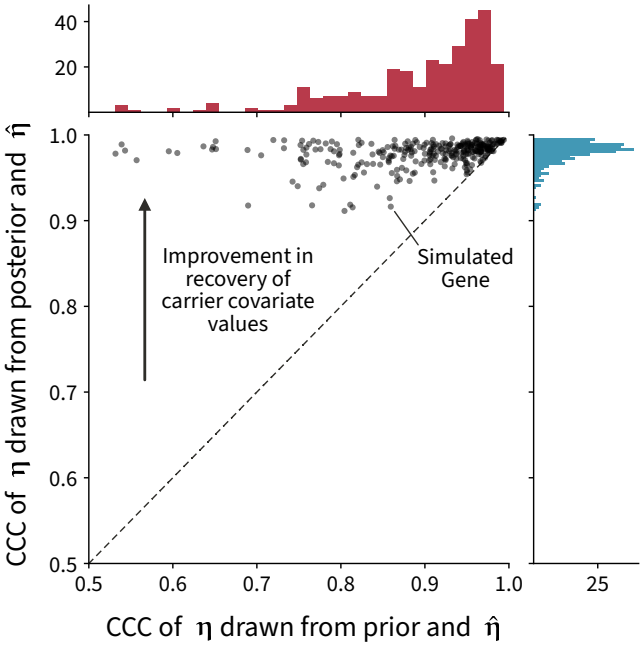
Estimates of the concordance correlation coefficient (CCC) for 300 genes. We used either draws from the prior or posterior distribution of **η** and compared them to the true covariate contributions using the CCC. We saw improvement in this metric across all genes when using the posterior mean estimates after conditioning on the observed summary statistics. Genes were generated from a simulation with *α* = 25, *n* = 10000, and a prevalence of 10%.

We highlight the median gene based on CCC of the posterior estimates and the true covariate contributions in Figure E.5. Compared to the estimates from the prior, the posterior mean covariate contribution estimates better recover the ground truth, and the 95% credible intervals have good coverage of the true values.

**Figure E.5.**
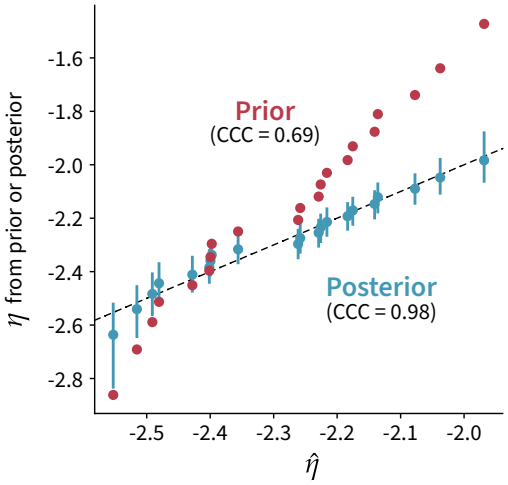
Comparing the prior mean **η** estimate and the posterior mean **η** estimate against the true covariate contributions for one gene with *R* = 21 carriers. For the posterior mean estimates, 95% credible intervals are also displayed. Since the carrier covariate contributions are exchangeable in our model, we plot the order statistics here.

#### E.7 Fitting an adaptive prior distribution for empirical Bayes

To fit a more flexible prior distribution *P*_*η*_ (**θ**) for the carrier covariate contributions, we can use expectation maximization (EM) using the SAEM algorithm [21]. In this more flexible setting, we fit an adaptive prior [22] with an unknown mean and mixture proportions,

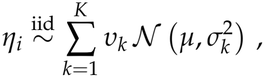

where the parameters to fit are **θ** = *{µ*, ***υ****}*, and the number of components *K* and the grid of variances 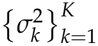 are fixed. In EM, we accomplish this task without observing the latent variable **η** by taking the expectation (E step)

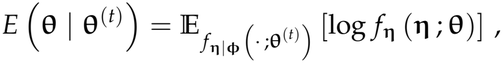

with respect to the posterior distribution, and then maximizing (M step)

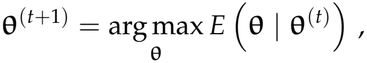

where *t* represents the iteration. The expectation itself is analytically intractable, but we can approximate it using samples from the posterior distribution, which we can acquire for a fixed **θ**^(*t*)^ using the constrained HMC scheme described above. That is, given *m* genes and *B* draws of the latent variable per gene, our objective is to maximize

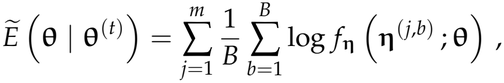

where 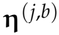 is an *r*_*nj*_-dimensional vector representing the *b*th HMC draw for the *j*th gene. Now, our challenge is to maximize the log-prior distribution with respect to **θ** given the fixed values **η**^(1,1)^, …, **η**^(*m,B*)^. This is itself a challenging problem because

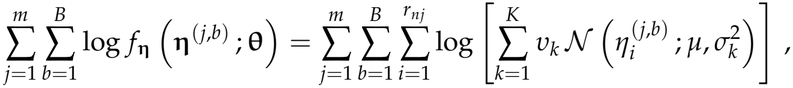

which does not have a closed-form maximizer with respect to *µ* and ***υ***.

A closed-form solution is preferable because SAEM takes advantage of sufficient statistics to reduce computational complexity. Specifically, we can use a mini-batch approach for EM, where only some of the genes are used to take the next step. Therefore, instead of taking a step that maximizes 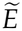, we construct a lower bound function *Ê* that is analytically simpler to maximize. Define 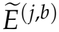 such that

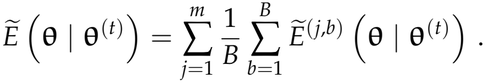

The goal is to identify a lower bound for each component 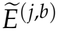. Notice that this function corresponds to the log-likelihood used for EM estimation of the mixture components given a single **η**^(*j,b*)^ as data. Therefore, we can use the E step from this simpler model to bound this function from below. Specifically, the E step of this *inner problem* is

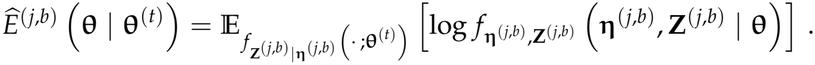

We will introduce 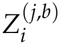 as an additional latent variable, which tells us which component the draw is from. That is, the generative model for this inner problem can be equivalently written as

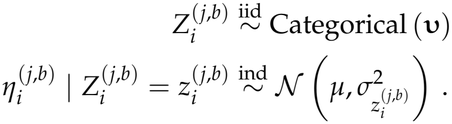

Let 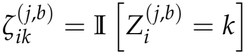 represent the indicator for component membership for each observation. The full data likelihood for the inner problem corresponding to the *j*th gene and *b*th draw is

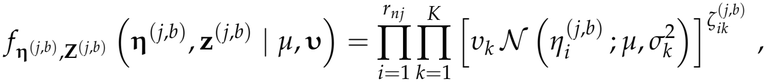

and the full data log-likelihood for the inner problem is

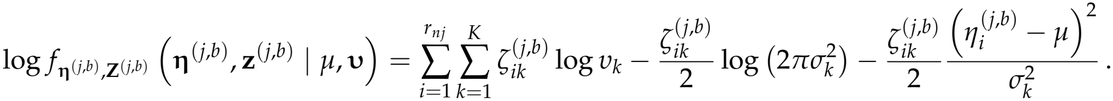

Define the following sufficient statistics,

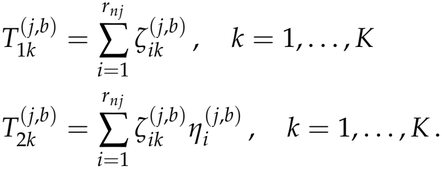

Using these sufficient statistics, we can write the full data log-likelihood of the inner problem up to an additive constant as

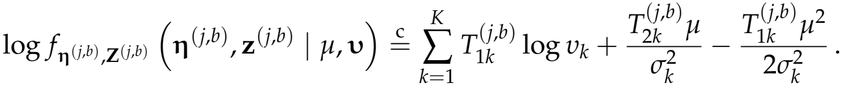

Separately, to take the expectation of this full data log-likelihood for the E step of the inner problem, we need the conditional distribution of the components 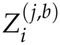 given the unobserved latent variables 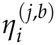. Using Bayes’ rule, the responsibilities at the *t*th iteration are defined as

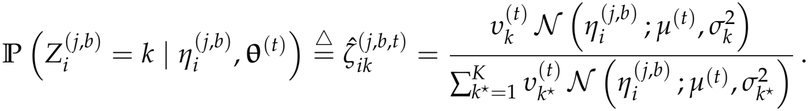

Taking the expectation with respect to this conditional distribution, we have that for the inner problem,

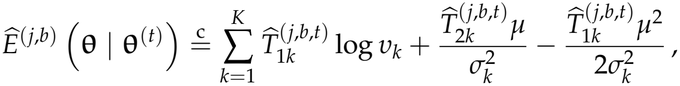

where 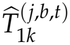 and 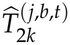 represent the sufficient statistics using the responsibilities at the *t*th iteration instead of the unobserved component membership 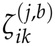. Since *Ê*^(*j,b*)^ is a lower bound for 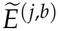, the function

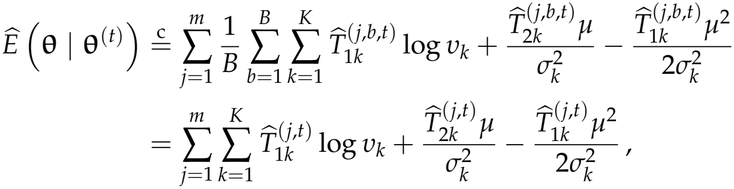

forms a lower bound for 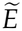 up to an additive constant for the purposes of maximization. Here, the information about the sufficient statistics across HMC draws is aggregated into 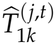 and 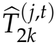, which are the mean values of the sufficient statistics for the *j*th gene across all *B* draws.

Maximizing *Ê* with respect to the parameters is analytically tractable. Using estimating equations with a Lagrange multiplier to enforce **1**^⊤^**υ** = 1, we get the standard result that

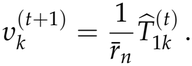

Using estimating equations for *µ*, we get that

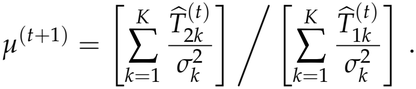

Here, 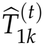 and 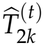 are the mean values of the sufficient statistics across genes, and 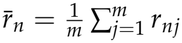.

To perform maximization, we use the mini-batch approach to SAEM [21]. We perform an initial pass to estimate the sufficient statistics 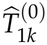 and 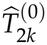. Then, we use mini-batches to update the gene-level sufficient statistics of some genes, and we estimate 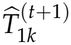 and 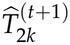 by blending the new sufficient statistics with the previous iterate. Although we did not use this SAEM approach in the main text, it is implemented and available in the `rvlrs` package.

#### E.8 Calibrated inference under the sampling distribution using posterior carrier covariate contribution samples

Under our model, the sampling distribution to use for hypothesis testing is the Poisson binomial (PB),

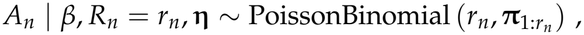

where 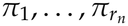 are the disease probabilities (Result D.1). Note that *π*_*i*_ = *σ* (*β* + *η*_*i*_), thus making the distribution dependent on the covariate contributions and the parameter of interest. We expect this distribution to be better calibrated than the score test because it conditions on the number of observed rare variants *R*_*n*_. The score test p-values are known to be miscalibrated when *R*_*n*_ is small [16, 23–25].

We use an exact tail probability from the PB distribution. Define *L* (*a*_*n*_, **η**) and *R* (*a*_*n*_, **η**) as

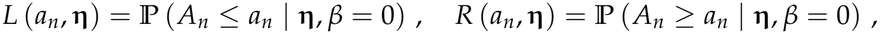

which are the left and right tail probabilities under the null. We suppress the dependence on *R*_*n*_ = *r*_*n*_ for clarity. Our rejection rule is to reject the hypothesis if either 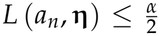 or 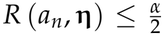 (*i*.*e*., if 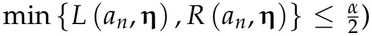. By a union bound, the test will reject with a probability of at most *α*. Thus, a p-value for this test (*e*.*g*., Section 3.3 in [26]) is

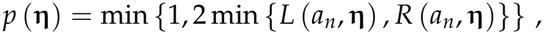

where the p-value is bounded to stay within [0, 1]. We use the same approach as we did for the likelihood function to get estimates of the p-values without observing the nuisance parameter **η**:

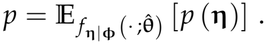

To construct confidence intervals that correspond to this test, we pivot the cumulative distribution function (*e*.*g*., Theorem 9.2.14 in [27]). Define *β*_*L*_ (*a*_*n*_) and *β*_*U*_ (*a*_*n*_) as the lower and upper limits of the confidence interval, such that they satisfy

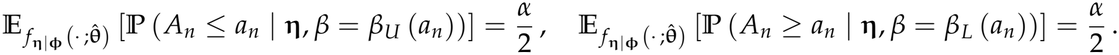

We report the interval [*β*_*L*_ (*A*_*n*_), *β*_*U*_ (*A*_*n*_)] in the parameter space *ℬ* as the 100 (1 *− α*)% confidence interval. This interval will reject the null hypothesis precisely when *p ≤ α*.

These PB p-values and confidence intervals do not have the same interpretation as frequentist p-values. However, in practice, these PB p-values are much better calibrated than those derived from the score test (Figure E.6). We used results from simulations from the All of Us data set, where 90% of the genes have a null effect. For these null genes, we compared the p-values reported by `regenie` against those derived from our EB procedure. The quantile-quantile plot suggests that our p-values are calibrated under the null, while the score test p-values are inflated.

**Figure E.6.**
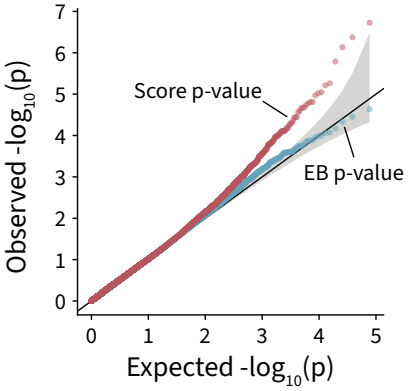
Quantile-quantile plots of p-values derived from the score test or from our EB approach on simulated traits under the null. We downsampled uniformly at random to 5% of gene-trait pairs when the expected *−* log_10_ (*p*) was less than 2 for both the EB and score p-values to efficiently plot the points on the graph.

Furthermore, even when using the same EB procedure to reconstruct APLLs, which mitigates bias in score effect sizes, PB-based statistics still outperform LRT-based statistics (Figure E.7). Across all prevalence settings, the coverage of PB confidence intervals (CIs) across all genes and the type I error rate of PB p-values for null genes fall within their nominal ranges. In contrast, LRT CIs and p-values deviate from their nominal levels.

**Figure E.7.**
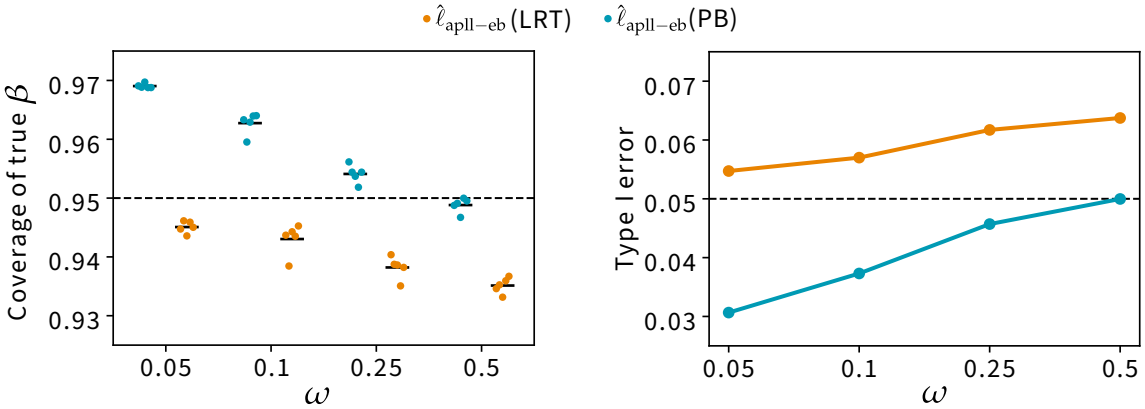
Coverage (left) and type I error rate (right) of LRT- and PB-based statistics using the EB APLLs. This analysis is based on 5 simulated traits in the AoU data set where 90% of genes had a null effect.

### F Inference of the distribution of burden effects across genes

We provide multiple distributions that can be fit to the effect sizes once a likelihood function has been estimated for all genes. To provide flexibility, we allow for the use of any arbitrary likelihood function that has been evaluated over a grid of points.

Suppose we have a likelihood function *L* (*β*_*j*_ | **φ**_*j*_) for gene *j* evaluated over a grid. Our goal is to fit some distribution to the unobserved effect sizes,

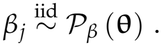

The likelihood function is proportional to the density *f*_*β*|**φ**_ (*·*), up to a constant that does not depend on *β*. We use a maximum likelihood approach to fit the parameters **θ**. The likelihood for the parameters is

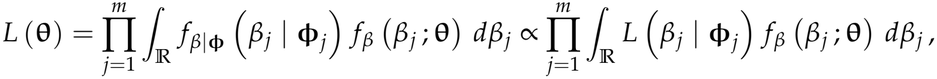

and the associated log-likelihood is

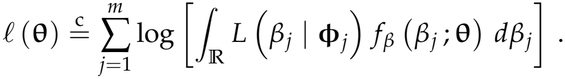

We use the estimate

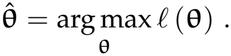

#### Numerical Integration

Suppose we want to evaluate the integral ∫_ℝ_ *f* (*β*) *dβ*. We use a hyperbolic sine transform *β* = sinh (*t*) with *t ∈* [*−T, T*]. This transform has an associated differential *dβ* = cosh (*t*) *dt*. Although we integrate over a finite segment [*−T, T*], modest values of *T* explore large tail values of *β*. Therefore, we use

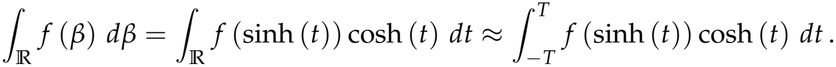

We use the trapezoid rule for integration. All numerical steps are performed in log space so that we can work with log-likelihood functions without losing precision.

#### Optimization

Numerical integration was implemented in JAX so that gradients would flow through the integral. To estimate **θ**, we implemented stochastic gradient descent using the AdamW optimizer implemented in `optax` with an exponential decay learning rate schedule. The Newton decrement [28] served as our stopping criterion.

#### Optimization for Adaptive Shrinkage

For arbitrary distributions on the unobserved effect sizes (an arbitrary prior), we have to use general-purpose optimization to learn the prior parameters. When using an adaptive shrinkage prior [22], the optimization problem is convex, and can be performed faster. The adaptive shrinkage prior is

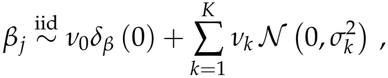

where 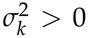 for *k* = 1, …, *K* is a grid of predetermined variances and *δ*_*β*_ (0) is the Dirac distribution at zero. The parameter to estimate are the component weights 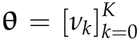. The marginal density for one individual gene is

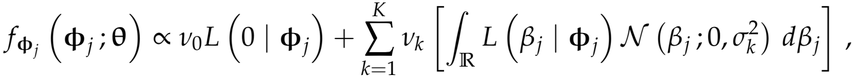

where we use *N*(*x*; *µ, σ*^2^) to denote the normal density evaluated at *x*. Define

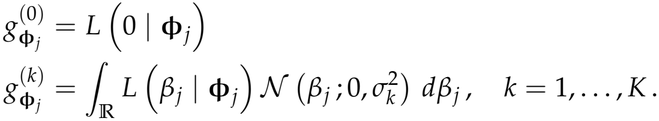

These are constants we can estimate for each gene using numerical integration. Then, the optimization problem becomes

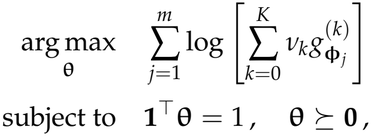

which is convex in **θ**. This is because each logarithmic function is composed with an affine combination of **θ**, and the logarithm is concave. The nonnegative weighted sum of concave functions is concave [28]. We implemented the Cauchy-Simplex algorithm to estimate **θ** [29].

#### Posterior Inference

We perform posterior inference by evaluating the posterior distribution function on a fine grid. If the model has a spike component, we evaluate the posterior slab and add the spike to the cumulative distribution function (CDF). We use the CDF to estimate the credible interval, local false discovery rate (lfdr), and local false sign rate (lfsr) [22, 30]. The lfdr is estimated only when a spike component is included. We use the lfdr and lfsr to estimate *q*-values and *s*-values for each gene.

### G Model of the bias of the score effect size using simple logistic regression

As shown in Appendix E, `regenie` reports the effect size 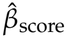 and its standard error *ŝ*_score_ from a score test. At the null, we derived the score function as 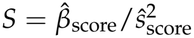 and the Fisher information as 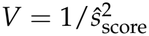. We can therefore re-write the reported score 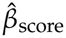 as

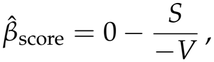

which can be viewed as a single Newton-Raphson step from *β* = 0 toward the root of the score function *S* (*β*). When the true MLE of the log-likelihood function is far from zero, this one-step Newton approximation becomes inaccurate and introduces an irreducible bias.

For a simple model of this bias in the effect size from the score test, we consider univariate logistic regression with no covariates. This simple logistic regression model is

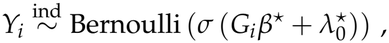

where 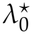 is the intercept, *β*^*⋆*^ is the genetic effect of interest, and *σ* (*·*) is the sigmoid function. We assume that 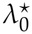 is known, and further assume that 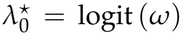, where *ω* is the approximate prevalence of the trait. The true prevalence E [*Y*_*i*_] will be modified by *β*^*⋆*^, but we expect this perturbation to be small compared to *ω* because the number of individuals with LoFs is small. *G*_1_, …, *G*_*n*_ are considered fixed (a fixed-design regression framework) to simplify analysis. We are interested in inference in the family of models

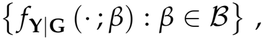

which is the standard conditional distribution used for inference in logistic regression indexed by the parameter *β ∈ ℬ*. The log-likelihood of this model is

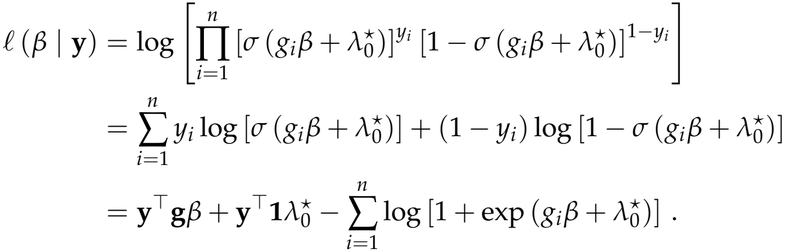

We define *A* = **G**^**⊤**^ **Y**, which is the number of cases with the rare allele, and 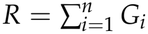, which is the number of rare alleles in the population. The score and Fisher information are

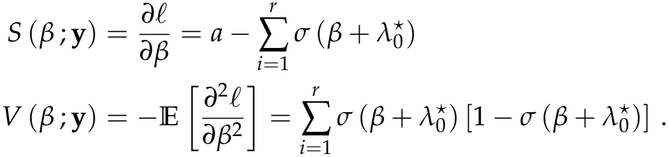

The score effect size reported by `regenie` and other methods is

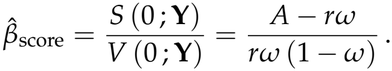

Under our simple model, note that

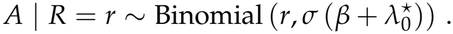

Therefore, the bias of the score effect size as a function of the true effect *β* and the prevalence *ω* is

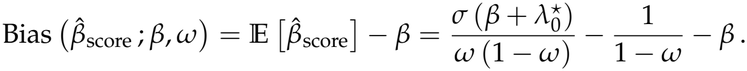

This reveals that the bias is not *o* (1). Therefore, regardless of the sample size, there is an irreducible bias introduced for genes with large positive or negative effects on risk. In addition, this bias is amplified in traits with low prevalence.

### H Comparing approximations with the individual-level PLL

To compare our approximations (zeroth-order APLL, EB APLL, and the RSS likelihood) against our target function (the individual-level PLL), we numerically estimated the individual-level PLL for 300 genes in the All of Us (AoU) data set. We chose six binary traits with varying levels of prevalence (Table H.1).

**Table H.1.**
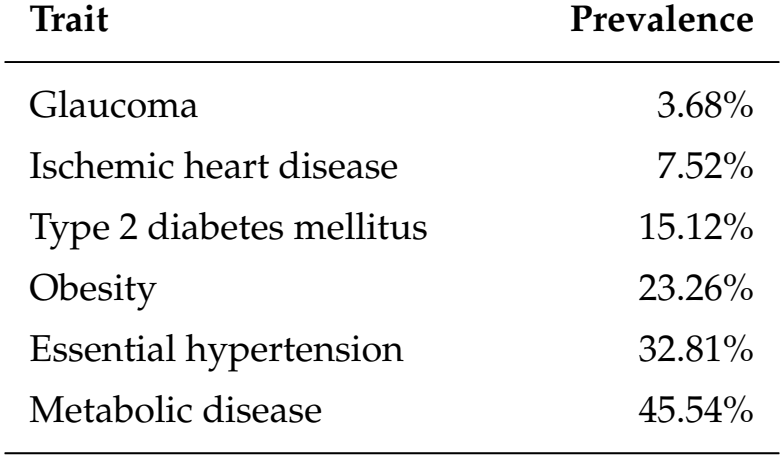
The six binary traits chosen in the AoU data set along with their prevalences in the data set.

To choose genes, we first filtered out genes with fewer heterozygotes than expected using a Hardy-Weinberg equilibrium p-value cutoff of *−* log_10_ (*p*) *≤* 20. We also filtered to genes on the autosomes, and further to those that are possible to sample with our EB model.

Next, we stratified the qualifying genes into six bins based on *R*_*n*_: [5, 10], (10, 30], (30, 100], (100, 300], (300, 1000], and (1000, ∞). We sampled genes in the first five bins (that is, we excluded genes with *R*_*n*_ *>* 1000). This stratified sampling strategy ensures that genes with various values of *R*_*n*_ are represented for each trait.

For each *R*_*n*_ bin, we sampled ten genes for a trait. We chose five genes so that their value of *A*_*n*_ matched the 0th, 25th, 50th, 75th, and 100th quantile within the bin. This was to ensure that we got good representatives of various possible values of *A*_*n*_. We sampled 4 additional genes so that their value of *R*_*n*_ matched the 0th, 25th, 50th, and 75th quantile within the bin. The final gene was chosen uniformly at random. This procedure was used to ensure that we saw representative examples of *A*_*n*_ and *R*_*n*_ values within each bin. Since we had 5 bins with ten genes each across 6 traits, this resulted in 300 total genes.

In our main analyses, we highlighted differences in the MLE and confidence intervals derived from the approximations (Figure 3). However, the MLE is not defined for monotone likelihoods, and thus this comparison remains incomplete. For a more holistic comparison between the approximate log-likelihoods and the individual-level PLLs for these 300 genes, we estimated the weighted Δ*l*. Suppose *l*(*β*) is the individual-level PLL and *l*^*⋆*^ (*β*) is the approximate log-likelihood (from either RSS, zeroth-order APLL, or the EB APLL), both of which are evaluated over a compact set *ℬ*. Suppose that both *l* (*β*) and *l*^*⋆*^ (*β*) have been normalized so that their maximum value on *ℬ* is zero (which is done by subtracting the maximum value over *ℬ*). We defined the weighted Δ*l* as

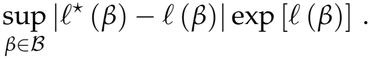

Intuitively, this takes the maximum difference between the two log-likelihood curves, weighted by the likelihood of the ground truth *l*(*β*). Thus, the weighted Δ *l* is expected to be large if the two log-likelihood curves disagree where the ground truth places high likelihood.

**Figure H.1.**
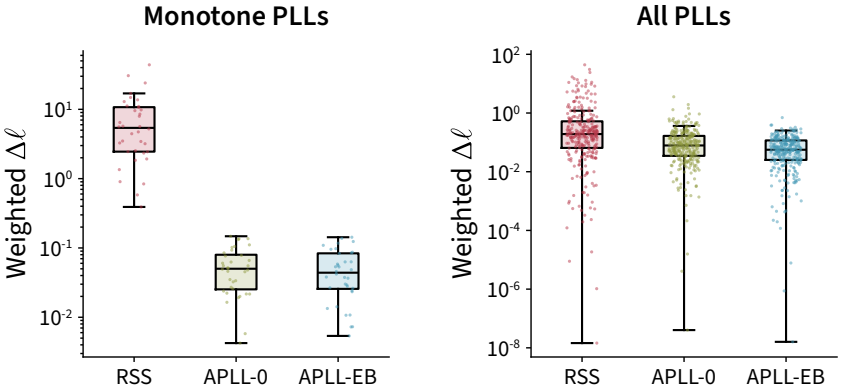
The weighted Δ*l* between the three approximations and the individual-level PLLs of the monotone likelihoods (left) and all 300 monotone/non-monotone likelihoods (right).

We observed that for the monotone likelihoods, the approximations derived from the APLL perform significantly better than the RSS likelihood (Figure H.1). We see the same pattern across all 300 genes, with the EB APLL performing the best by this metric.

### I Meta-analysis

We split the AoU cohort evenly into two subcohorts and assessed whether combining burden test summary statistics from the two subcohorts can replicate results from the full cohort (Figure 4). All burden tests were performed using `regenie` with Firth fallback.

Inverse-variance weighting (IVW) is one of the most widely used approaches when meta-analyzing burden test results across cohorts. The fixed-effect IVW model assumes a single true effect *β* shared by all cohorts, and that the burden estimate from each subcohort *k* follows the RSS model,

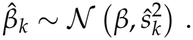

To combine effect sizes, each cohort’s 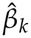 is weighted by 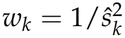 to give

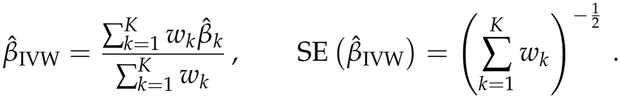

Another commonly used approach is Stouffer’s method, which focuses on significance testing. Each cohort’s signed Z-score is combined with

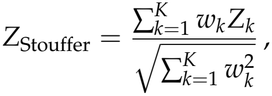

and the weights *w*_*k*_ are typically the square root of the effective sample size in each subcohort

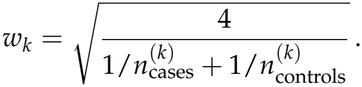

Both IVW and Stouffer’s method can faithfully recover the p-values reported in the full-cohort analysis (Figure I.1). However, as shown in Figure 4A, we currently lack methods to accurately report a combined effect size.

**Figure I.1.**
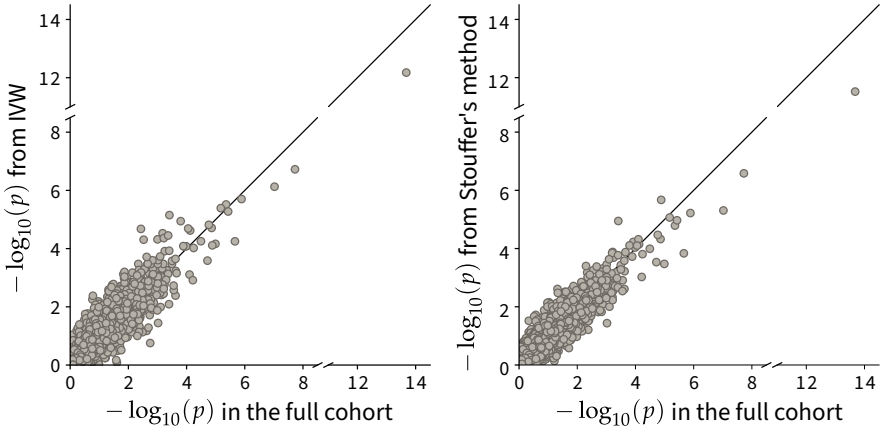
Meta-analysis of two equal-sized AoU subcohorts for type 2 diabetes. The combined p-values were either from IVW (left) or Stouffer’s method (right).

Here, we propose meta-analyzing cohorts by summing their reconstructed EB APLLs (Figure 4C). Poisson binomial (PB) p-values can still recapitulate the full-cohort p-values reported by `regenie` (Figure I.2).

**Figure I.2.**
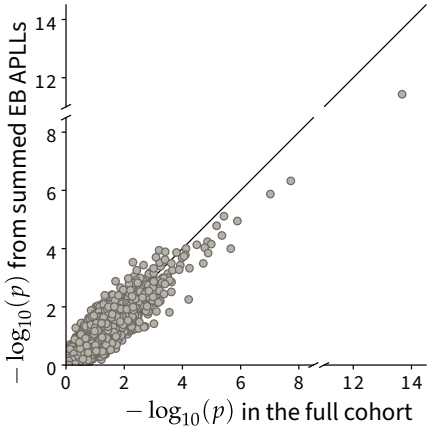
Meta-analysis of two equal-sized AoU subcohorts for type 2 diabetes. At the gene level, we take the sum of the reconstructed EB APLLs across cohorts and report PB p-values.

The summed EB APLLs contain all the information for flexible downstream summaries of 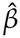. In Figure 4D, we showed that summarizing each gene by either 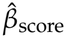 or 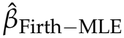, depending on which estimator `regenie` selects in the full-cohort analysis, can accurately recover full-cohort effect sizes. In practice, however, it is unknown whether `regenie` would perform Firth regression for any given gene in the hypothetical full-cohort analysis. Instead, we performed a score test on the summed EB APLL and used the resulting *p*-value to approximate `regenie`’s choice, selecting 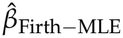 when *p <* 0.05 and 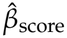 otherwise (Figure I.3). In such cases, the concordance between the combined and full-cohort effect size is reduced compared to Figure 4D.

**Figure I.3.**
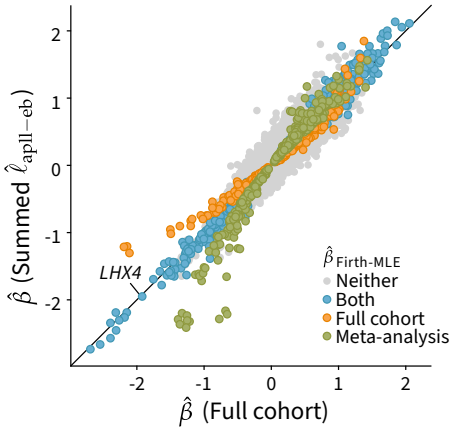
Meta-analysis of two equal-sized AoU subcohorts for type 2 diabetes. Using the summed EB APLLs, we report 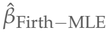 when score test *p <* 0.05 and 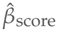 otherwise. For genes where our estimator choice differs from that used in the full-cohort analysis (green and orange dots), the combined effect size may still deviate in the tails.

### J Gene set modeling

In our gene set model (Figure 5B), we assume that each gene belongs to only one gene set. To simplify discussion here, assume that we restrict ourselves to *m* genes that belong to the gene set of interest. We assume that

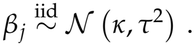

Given a likelihood *f*_**φ**|*β*_ (the APLL or the RSS likelihood, for example) and the normal density for the effect sizes *f*_*β*_, the full log-likelihood of the hierarchical model is

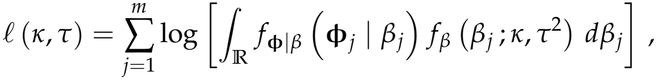

and the parameters are estimated using maximum likelihood,

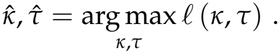

For hypothesis testing of each pathway, we used a likelihood ratio test (LRT). Note that our null hypothesis is

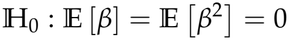

and we will detect departure from this null if either E [*β*] ≠ 0 or E [*β*^2^] *>* 0. Note that E [*β*] = *κ* and E[*β*^2^] = *κ*^2^ + *τ*^2^. Therefore, the null hypothesis is equivalently

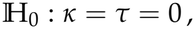

with the alternative that either *κ* ≠ 0 or *τ >* 0. The LRT statistic is defined as

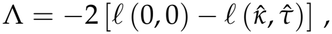

where *f*_*β*_ collapses to a Dirac distribution at zero for the null model, and the log-likelihood is the same as *f*_**φ**|*β*_ evaluated at *β* = 0. Note that because the null parameter value for *τ* is on the boundary, the standard Wilks’ theorem does not apply for this LRT statistic. Instead, the statistic follows a mixture of chi-squared distributions (Case 6 in [31]),

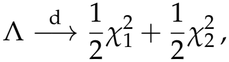

which we use to estimate p-values.

We used simulations for five traits in the AoU data set where 90% of genes had a null effect to check if the p-values were calibrated under the null. We generated 100 gene sets per trait, each consisting of 100 null genes. We then used either the APLL or the RSS likelihood to estimate p-values based on our LRT. We observed that both likelihoods resulted in calibrated p-values under the null, indicating that our LRT approach properly controls the false positive rate (Figure J.1).

**Figure J.1.**
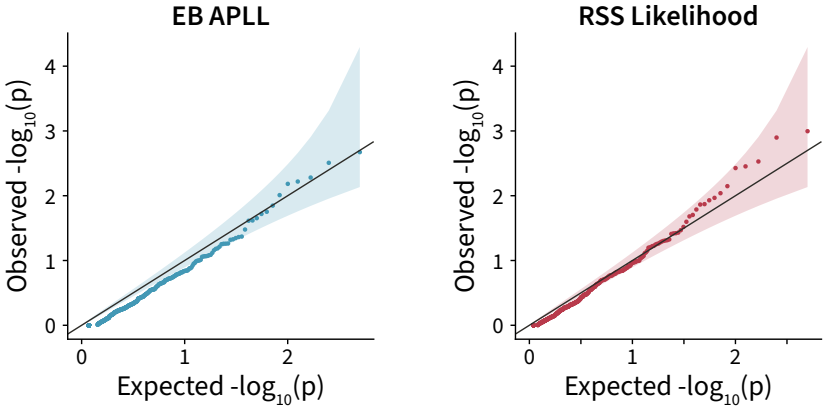
We simulated 500 null gene sets, and estimated p-values using our LRT. The line and 95% confidence bands represent the expected order statistics based on the uniformity of the p-value distribution under the null.

We found that, under this model, both the APLL (Figure 5C) and the RSS likelihood (Figure J.2) perform relatively well at estimating both E [*β*] and E [*β*^2^] when the effect sizes are not correlated with the standard error.

**Figure J.2.**
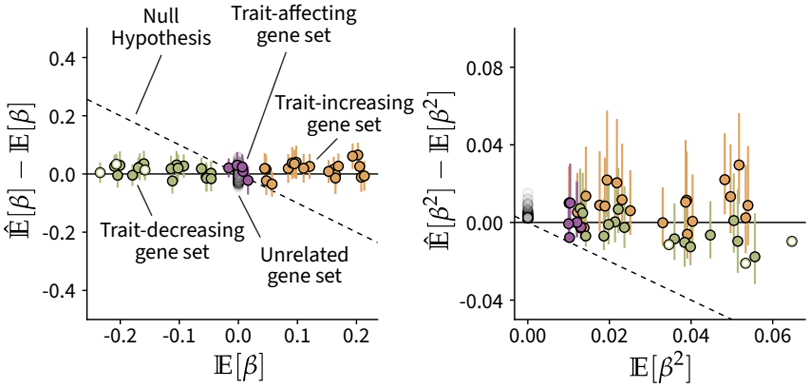
The bias in the mean effect and mean squared effect estimate using the RSS on simulated gene sets. The plot shows the power of the test by deviations from the dashed line representing the null hypothesis. Any CI that does not overlap the dashed line is significant at an *α* = 0.05 level. Open circles represent cases where the estimated variance in the effect sizes was zero.

### K Empirical Bayes

In the main analysis, we compared the Bayesian false sign rate between the RSS likelihood and the APLL under simulation (Figure 6B). We performed the same analysis with Bayesian false discovery rate and observed the same inflation when using the RSS likelihood (Figure K.1).

**Figure K.1.**
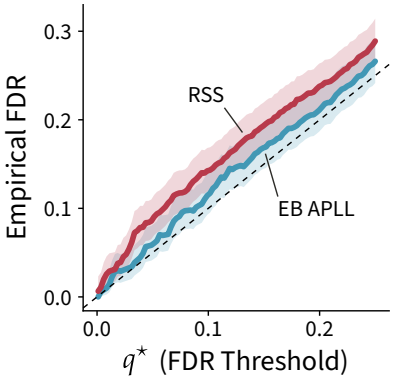
Empirical false discovery rate estimates for five traits simulated from genotype in the AoU data set. The bands represent 95% confidence bands based on a binomial test for the proportion.

### L Technical lemmas

#### Lemma L.1

**Bounded second moment of the risk function**. *Suppose p* (**x**) *∈* [0, 1] *is a function that represents a probability. Let p*_*n*_ = *o* (1) *represent a base probability, with p*_*n*_ *>* 0. *The probability function is defined as p* (**x**) = *p*_*n*_*r* (**x**), *where r* (**x**) *is a risk function that modifies the base probability given covariates* **x**. *Then, the risk function r* (**x**) *has a bounded second moment. That is*,

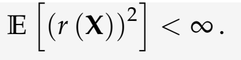

*Proof*. Since *p* (**x**) = *p*_*n*_*r* (**x**) is a probability,

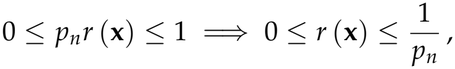

for all **x** and *n*. Therefore, the worst-case value of *r* (**x**) must be consistent with the tightest possible bound. That is,

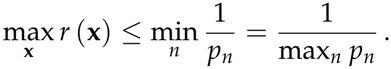

Because we assume that *p*_*n*_ *>* 0, it achieves some maximum value max_*n*_ *p*_*n*_ *>* 0. Therefore, there is some finite, constant value 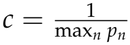 that bounds the risk function, and

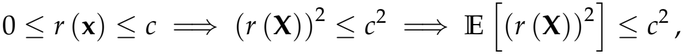

where the first implication follows because *x ↦ x*^2^ is monotone for positive values, and the second implication follows from the monotonicity of expectations.

#### Lemma L.2

**Poisson convergence of** *R. Let G*_1_, …, *G*_*n*_ *form a triangular array of Bernoulli random variables that depend on covariates* **X**_1_, …, **X**_*n*_. *A Bernoulli random variable G*_*i*_ *has mean p* (**X**_*i*_) = *p*_*n*_*r* (**X**_*i*_), *where r* (**x**) *is a risk function. Let R*_*n*_ *be the sum of the Bernoulli trails*, 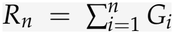. *Assuming that np*_*n*_ = *α* + *o* (1) *and* E [*r* (**X**)] = 1, *R*_*n*_ *converges in distribution to a Poisson random variable with mean α. That is*,

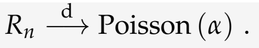

*Proof*. Le Cam’s theorem [32] states that the sum of independent Bernoulli random variables approximately follows a Poisson distribution, and that the distance between the true distribution and the approximation in total variation can be bounded by the sum of squared probabilities of the Bernoulli random variables. The mean of the Poisson distribution is the mean of the sum of Bernoulli random variables. Under our model,

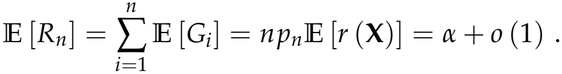

In addition, we can write the sum of squared probabilities as

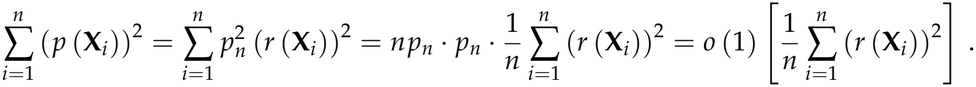

Since **X**_*i*_ are i.i.d. and *r* (**X**_*i*_) has finite second moment (Lemma L.1), by the Weak Law of Large Numbers (WLLN), 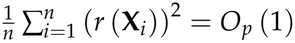. Therefore, 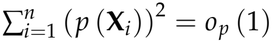.

Let 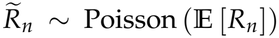 and 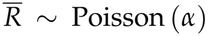. The difference between the two is that 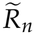 is within and 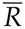 is outside the triangular array. Applying Le Cam’s theorem (*e*.*g*., Equation 1.8 in [33]),

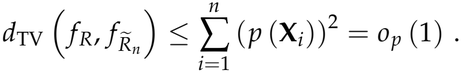

By the triangle inequality,

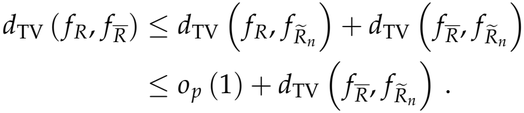

We can bound the total variation distance between two Poisson random variables using the square root of the KL divergence. Note that

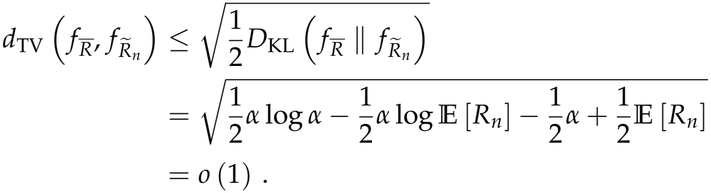

Therefore, 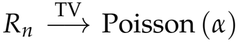, and convergence in total variation implies convergence in distribution.

#### Lemma L.3

**Continuity of the profile log-likelihood and** 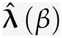. ***l***_pll_ (*β* | **y, g**, *x*) *and* 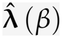 *are continuous at every point β ∈ ℬ*.

*Proof*. We will use Berge’s Maximum Theorem (*e*.*g*., Theorem 17.31 in [34]) to show that both *l*_pll_ (*β* | **y, g**, *x*) and 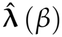 are continuous at every point *β ∈ ℬ*. The theorem concerns a multivariable function that is being maximized with respect to a subset of the parameters called the *objective function* (*i*.*e*., the full log-likelihood *l*(*β*, **λ** | **y, g**, *x*)), and defines conditions that are sufficient to ensure the continuity of both the *value function* (*i*.*e*., the profile log-likelihood *l*_pll_ (*β* | **y, g**, *x*)) and the *argmax correspondence* (*i*.*e*., 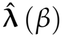).

Berge’s Maximum Theorem allows for flexibility by maximizing the objective function over some parameter space **λ** *∈ ϕ* (*β*), which can depend on *β ∈ ℬ. ϕ* is required to be a continuous correspondence between topological spaces with nonempty compact values. In our case, this correspondence is *ϕ* : *β ↦ ℒ*, since we maximize the full log-likelihood over the compact set *ℒ* for any *β ∈ ℬ*. This constant correspondence is trivially continuous, compact, and non-empty.

Berge’s Maximum Theorem also requires that the objective function is continuous over the graph of *ϕ*. The graph of *ϕ* is *ℬ × ℒ*, and the full log-likelihood is indeed continuous over this space.

By Berge’s Maximum Theorem, the profile log-likelihood *l*_pll_ (*β* | **y, g**, *x*) is continuous at all *β ∈ ℬ*. In addition, 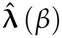 is upper hemicontinuous.

Note that since the full log-likelihood is strictly concave in **λ**, 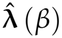 is a singleton correspondence (there is only one unique 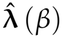 for each *β*). Therefore, by Lemma 17.6 in [34], 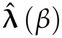 is continuous at every *β ∈ ℬ*.

#### Lemma L.4

**Weak law of large numbers for matrices**. *This is an upgraded version of Theorem 2*.*2*.*6 in [13]. Suppose X*_*n,k*_ *∈* ℝ^*d×d*^ *form a triangular array such that* 1 *≤ k ≤ n. Define the row sum as*

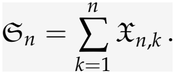

*Let b*_*n*_ *be a non-zero real number, M*_*n*_ = E [*S*_*n*_], *and* 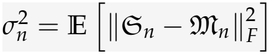. *If* 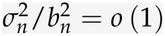, *then*

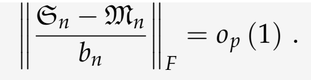

*Proof*. Applying Markov’s inequality,

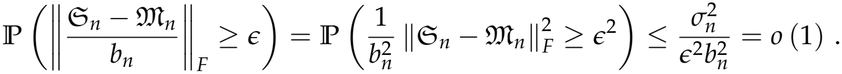

#### Lemma L.5

**Monotonicity of minimum and maximum eigenvalues**. *Suppose A, B ∈* ℝ^*n×n*^ *are positive semidefinite matrices such that A* ≽ *B*. *Then, σ*_1_ (*A*) *≥ σ*_1_ (*B*) *and σ*_*n*_ (*A*) *≥ σ*_*n*_ (*B*), *where σ*_1_ (*·*) *and σ*_*n*_ (*·*) *represent the smallest and largest singular values of the matrix. That is, the minimum and maximum singular values are monotone with respect to the Loewner order*.

*Proof*. Note that the singular values of PSD matrices are equal to their eigenvalues. We can write *A* = (*A − B*) + *B*. By assumption, *A − B* ≽ **0**. Applying Weyl’s inequality,

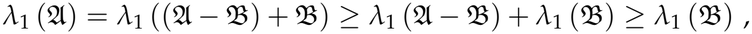

where *λ*_1_ (*·*) *≤ · · · ≤ λ*_*n*_ (*·*) represent the ordered eigenvalues of the matrix, and the second inequality follows because *λ*_1_ (*A − B*) *≥* 0 for the PSD matrix *A − B*. Similarly, we can write *B* = (*B − A*) + *A*. By assumption, *B − A* ≼ **0**. Applying Weyl’s inequality,

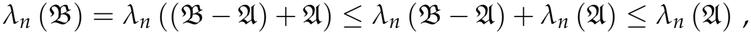

where the second inequality follows because *λ*_*n*_ (*B − A*) *≤* 0.

#### Lemma L.6

**Lipschitz continuity of eigenvalues**. *Suppose A, B ∈* ℝ^*n×n*^ *are positive semidefinite matrices. Then*,

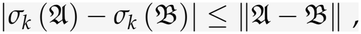

*where σ*_1_ (*·*) *≤ · · · ≤ σ*_*n*_ (*·*) *represent the ordered singular values of the matrix, and ‖·‖ is the operator norm*.

*Proof*. Let *λ*_1_ (*·*) *≤ · · · ≤ λ*_*n*_ (*·*) represent the ordered eigenvalues of the matrix. A corollary of Weyl’s inequality is spectral stability, which states that

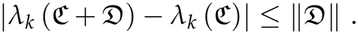

Using C = *B* and D = *A − B*, we get that

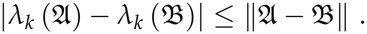

This transfers to singular values because the singular values of PSD matrices are equal to their eigenvalues.

